# Prioritizing patients by baseline gene expression across diseases: Promise and limitations

**DOI:** 10.64898/2026.12.09.26370075

**Authors:** Jeffrey Skolnick, Hongyi Zhou, Bharath Srinivasan, Benedict Benigno

## Abstract

Before treatment begins, can a patient’s RNA profile help identify whether that patient is likely to respond to a particular therapy? We evaluated this question using 39 public datasets covering cancer, sepsis, coronary artery disease, and inflammatory disorders. We ranked patients using RNA measurements taken at baseline and evaluated the rankings in patients whose outcomes had been withheld. Across treatment, prognostic, and diagnostic settings, unfavorable outcomes occurred in 55% of patients in the bottom tenth of the ranking, compared with 40% overall. Favorable outcomes occurred in 72% of patients in the top tenth, compared with 61% overall. In treatment datasets with clinical information, adding RNA improved identification of likely responders and likely nonresponders. Predictions were less informative for patients in the middle of the ranking. These findings support prospective studies to determine whether pretreatment RNA can help clinicians identify patients most and least likely to respond to a given therapy.

## Introduction

A patient admitted with sepsis and a man diagnosed with Gleason 7 prostate cancer face different decisions on different time scales. In sepsis, admission measurements might help identify patients at increased risk of death within 28 days [1,2]. Whether such measurements add to age and severity scores is less clear. In prostate cancer, a clinician may want to distinguish men likely to experience an indolent course from those at risk of lethal or metastatic disease despite the same total Gleason score [3,4]. Both questions can be expressed in terms of selection: if we rank patients using information available at the decision point prior to treatment, what fraction of those selected experience the outcome of interest?

RNA expression-based outcome prediction has a substantial history [5]. Hatzis and colleagues evaluated a genomic predictor of response and survival after breast cancer chemotherapy [6]. The MAQC-II consortium compared predictive models across 13 endpoints and found substantial dependence on the endpoint [7]. Pathway methods such as gene set variation analysis summarize coordinated expression within a sample [8]. Precision–recall analysis has long established the importance of outcome prevalence when evaluating ranked predictions [9]. These studies motivate comparison with a simple gene-level model and direct reporting of outcome frequencies. Earlier microarray studies also showed how feature selection and the choice of validation samples can affect estimates of predictive performance [10,11].

We hypothesized that poor outcomes would be more frequent among patients with the lowest baseline RNA scores and favorable outcomes more frequent among those with the highest scores, each relative to the frequency of that outcome in the full test cohort. At a fixed selection fraction, how often do patients ranked by RNA experience the specified outcome, and how does that frequency compare with selection using available clinical predictors? When patients with similar RNA rankings have different outcomes, could additional measurements from the same patients improve selection? We applied the same evaluation across diseases while allowing the specimens, endpoints and fitted models to vary by clinical setting. Our immediate aim was to identify groups for prospective study. Individual risk estimates require calibration [12], and treatment decisions require evidence about outcomes under alternative regimens [13].

## Methods

### Human data

This study used secondary human data downloaded from publicly available websites. We complied with the applicable restrictions on data use.

We assembled a retrospective benchmark from public patient-level expression studies with a documented outcome and a specimen appropriate to the clinical question (Table 1). Sources included admission blood in sepsis, prostate tissue in a historical watchful-waiting cohort, and tumor specimens obtained before systemic therapy in breast and other cancers [1,4,6,14]. Pretreatment could include tissue obtained at initial surgery. Prognostic endpoints described the subsequent course under observed care. Diagnostic endpoints described disease already present. Treatment endpoints recorded an outcome among patients receiving a regimen. Study accession identifiers refer to the Gene Expression Omnibus (GEO) [15], ArrayExpress [16], the database of Genotypes and Phenotypes (dbGaP) [17] and the NCI Genomic Data Commons (GDC) [18], as applicable.

**Table 1.**
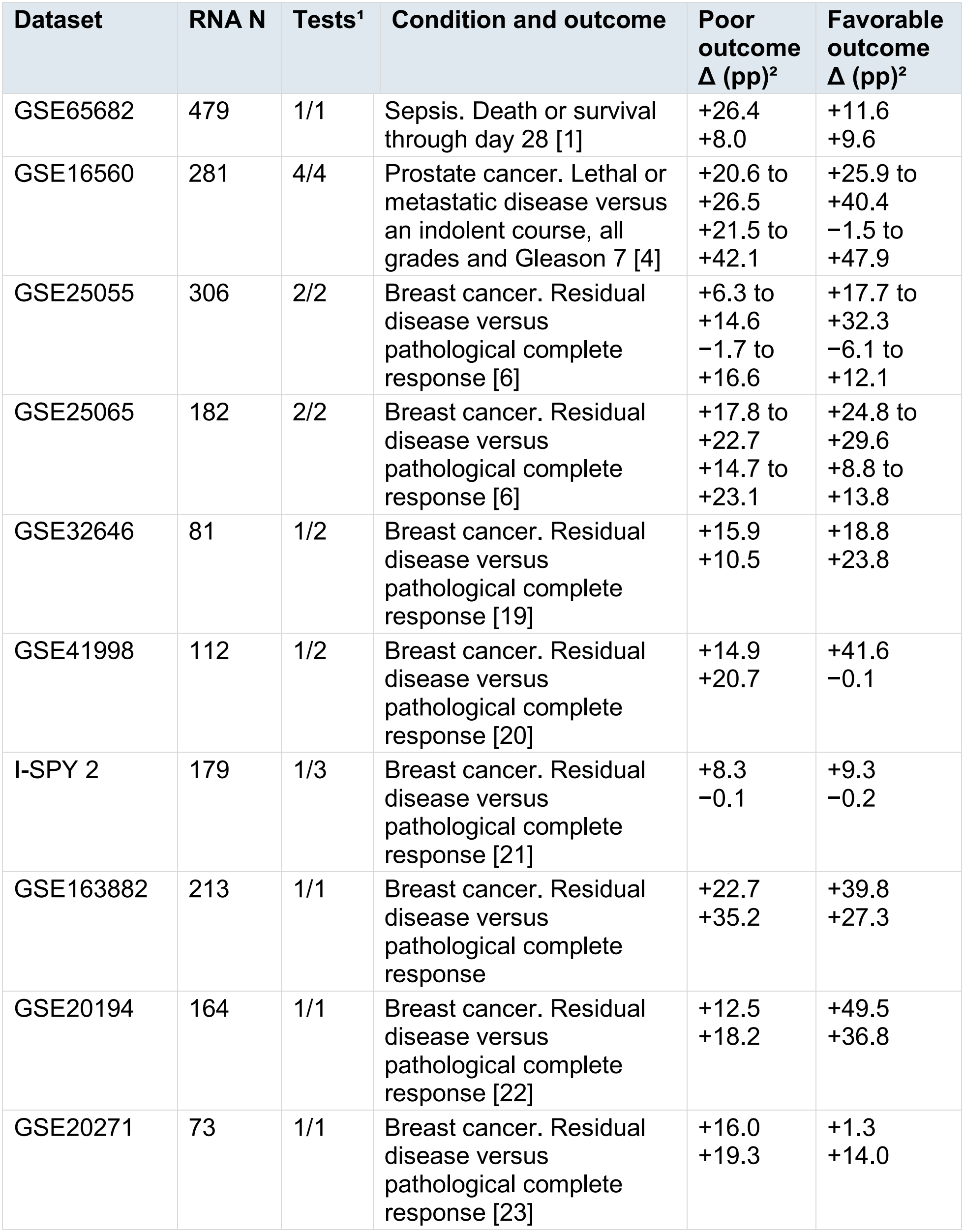
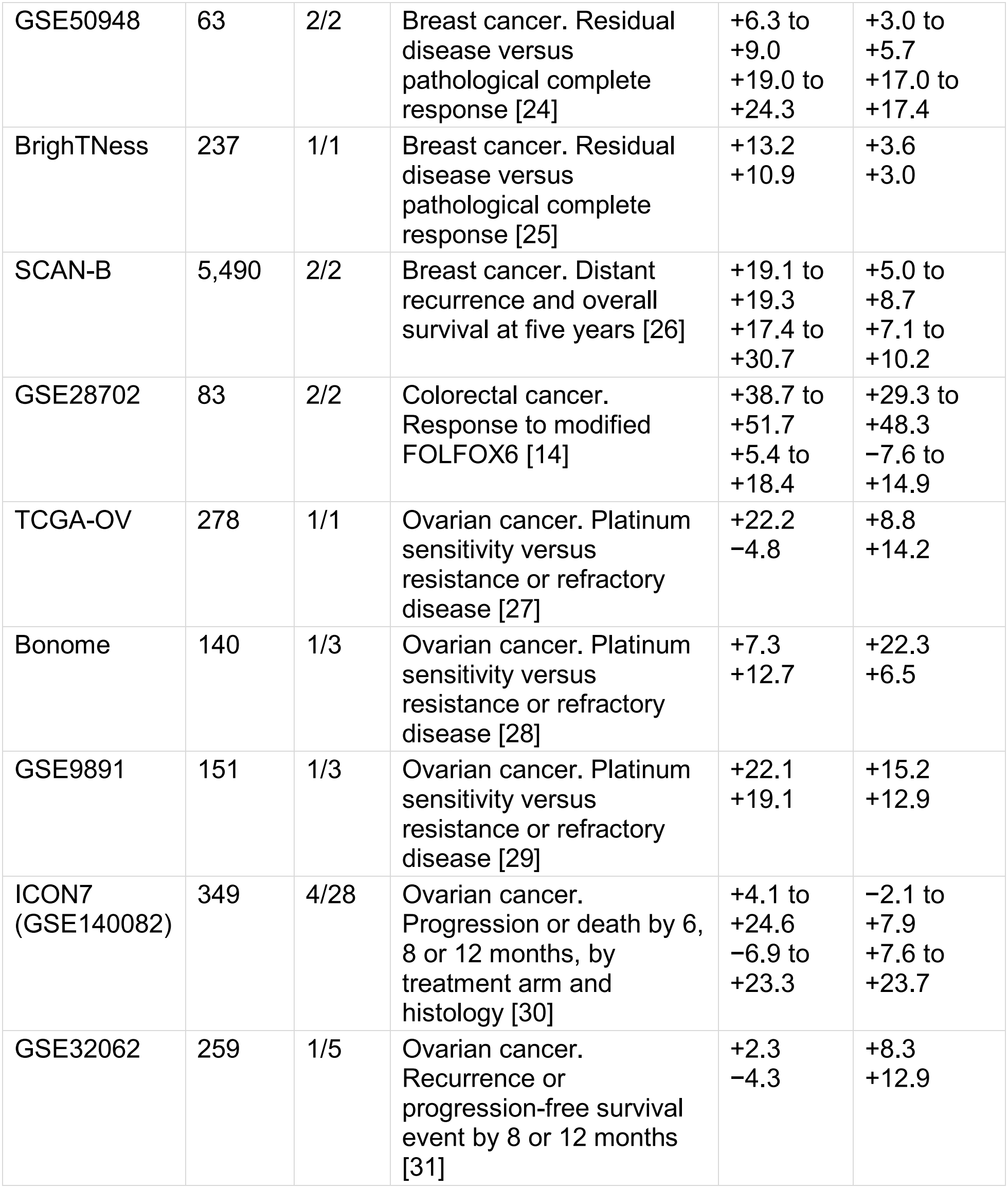
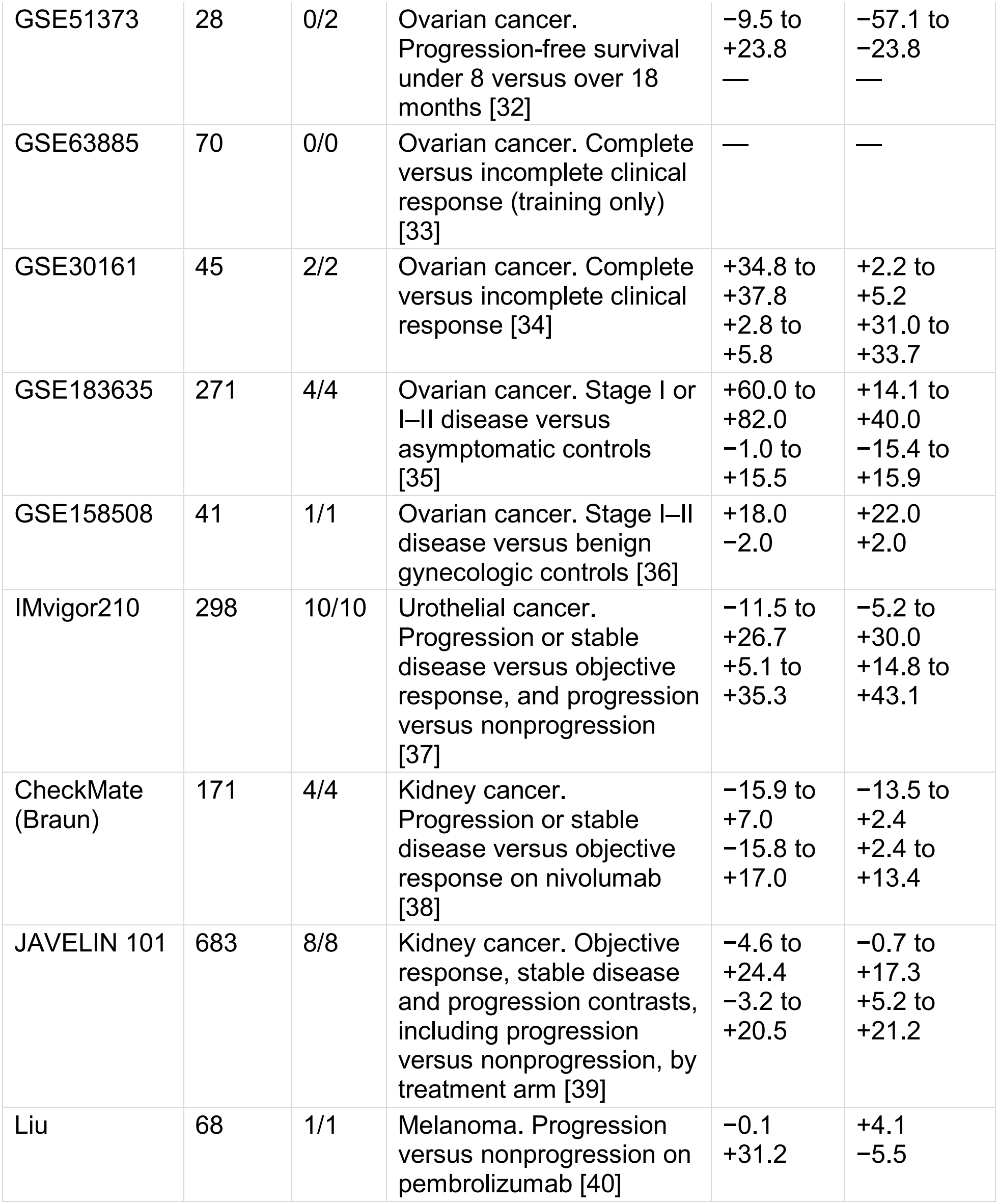
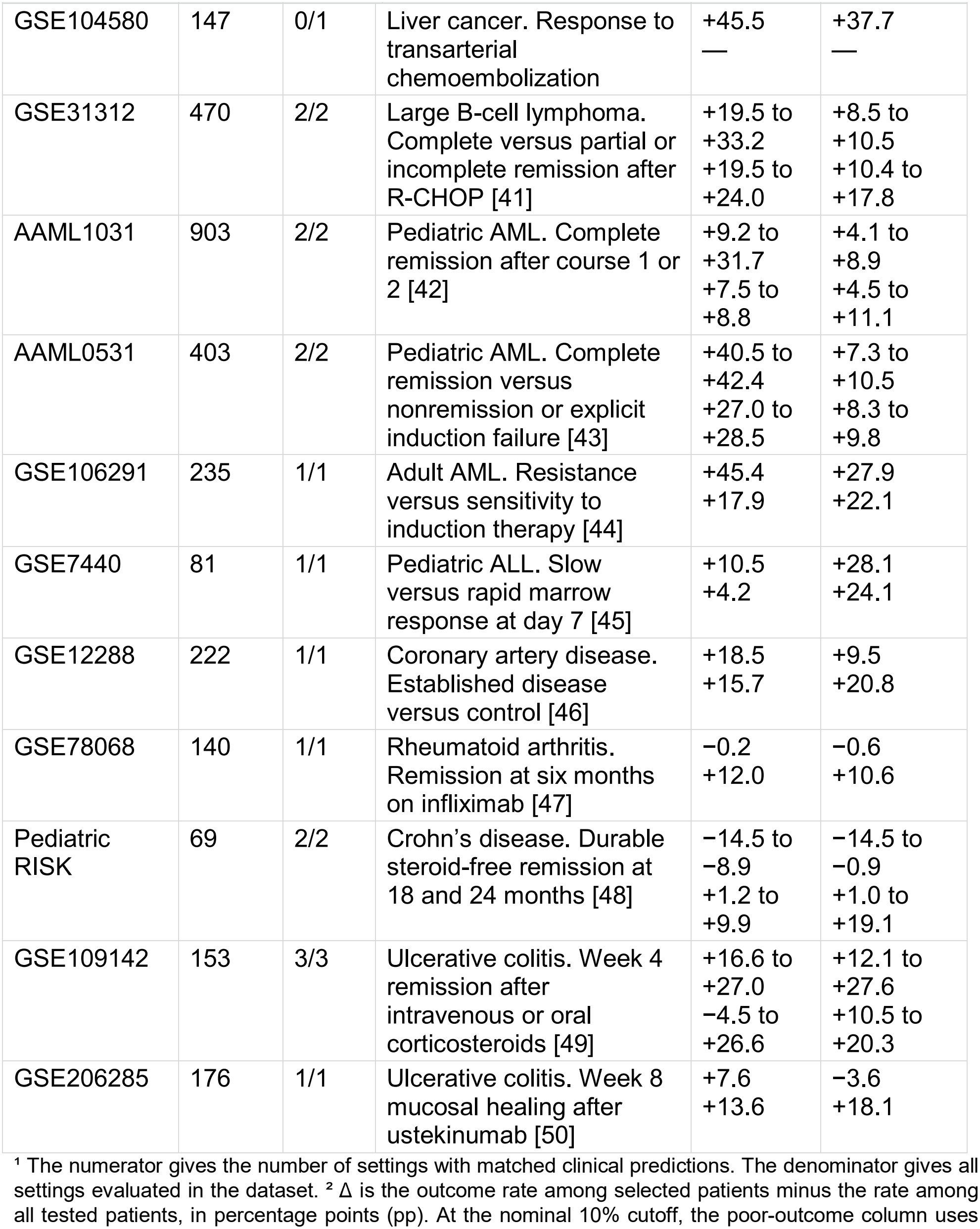
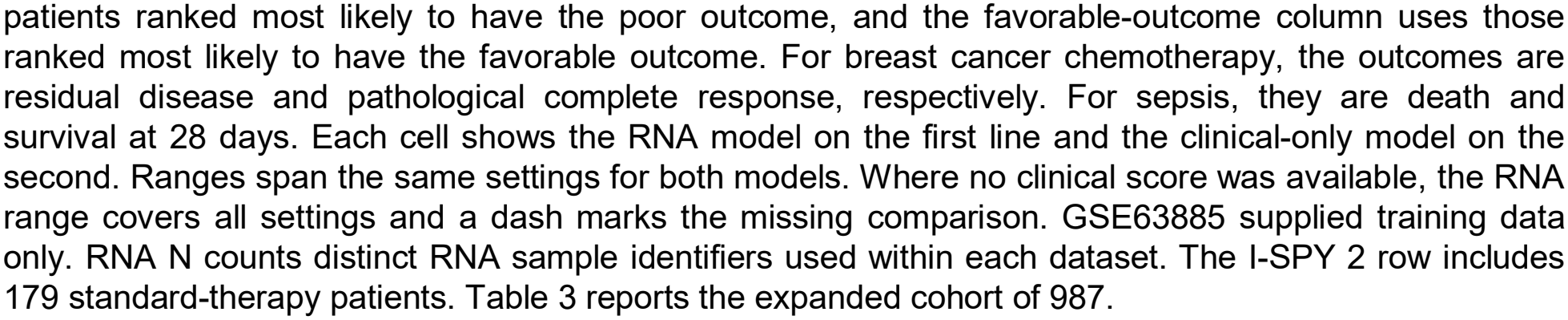
RNA datasets, sample counts, conditions and clinical outcomes.

| **Dataset** | **RNA N** | **Tests<sup>1</sup>** | **Condition and outcome** | **Poor outcome Δ (pp)<sup>2</sup>** | **Favorable outcome Δ (pp)<sup>2</sup>** |
|---|---|---|---|---|---|
| GSE65682 | 479 | 1/1 | Sepsis. Death or survival through day 28 [1] | +26.4<br>+8.0 | +11.6<br>+9.6 |
| GSE16560 | 281 | 4/4 | Prostate cancer. Lethal or metastatic disease versus an indolent course, all grades and Gleason 7 [4] | +20.6 to +26.5<br>+21.5 to +42.1 | +25.9 to +40.4<br>−1.5 to +47.9 |
| GSE25055 | 306 | 2/2 | Breast cancer. Residual disease versus pathological complete response [6] | +6.3 to +14.6<br>−1.7 to +16.6 | +17.7 to +32.3<br>−6.1 to +12.1 |
| GSE25065 | 182 | 2/2 | Breast cancer. Residual disease versus pathological complete response [6] | +17.8 to +22.7<br>+14.7 to +23.1 | +24.8 to +29.6<br>+8.8 to +13.8 |
| GSE32646 | 81 | 1/2 | Breast cancer. Residual disease versus pathological complete response [19] | +15.9<br>+10.5 | +18.8<br>+23.8 |
| GSE41998 | 112 | 1/2 | Breast cancer. Residual disease versus pathological complete response [20] | +14.9<br>+20.7 | +41.6<br>−0.1 |
| I-SPY 2 | 179 | 1/3 | Breast cancer. Residual disease versus pathological complete response [21] | +8.3<br>−0.1 | +9.3<br>−0.2 |
| GSE163882 | 213 | 1/1 | Breast cancer. Residual disease versus pathological complete response | +22.7<br>+35.2 | +39.8<br>+27.3 |
| GSE20194 | 164 | 1/1 | Breast cancer. Residual disease versus pathological complete response [22] | +12.5<br>+18.2 | +49.5<br>+36.8 |
| GSE20271 | 73 | 1/1 | Breast cancer. Residual disease versus pathological complete response [23] | +16.0<br>+19.3 | +1.3<br>+14.0 |
| GSE50948 | 63 | 2/2 | Breast cancer. Residual disease versus pathological complete response [24] | +6.3 to +9.0<br>+19.0 to +24.3 | +3.0 to +5.7<br>+17.0 to +17.4 |
| BrighTNess | 237 | 1/1 | Breast cancer. Residual disease versus pathological complete response [25] | +13.2<br>+10.9 | +3.6<br>+3.0 |
| SCAN-B | 5,490 | 2/2 | Breast cancer. Distant recurrence and overall survival at five years [26] | +19.1 to +19.3<br>+17.4 to +30.7 | +5.0 to +8.7<br>+7.1 to +10.2 |
| GSE28702 | 83 | 2/2 | Colorectal cancer. Response to modified FOLFOX6 [14] | +38.7 to +51.7<br>+5.4 to +18.4 | +29.3 to +48.3<br>−7.6 to +14.9 |
| TCGA-OV | 278 | 1/1 | Ovarian cancer. Platinum sensitivity versus resistance or refractory disease [27] | +22.2<br>−4.8 | +8.8<br>+14.2 |
| Bonome | 140 | 1/3 | Ovarian cancer. Platinum sensitivity versus resistance or refractory disease [28] | +7.3<br>+12.7 | +22.3<br>+6.5 |
| GSE9891 | 151 | 1/3 | Ovarian cancer. Platinum sensitivity versus resistance or refractory disease [29] | +22.1<br>+19.1 | +15.2<br>+12.9 |
| ICON7 (GSE140082) | 349 | 4/28 | Ovarian cancer. Progression or death by 6, 8 or 12 months, by treatment arm and histology [30] | +4.1 to +24.6<br>−6.9 to +23.3 | −2.1 to +7.9<br>+7.6 to +23.7 |
| GSE32062 | 259 | 1/5 | Ovarian cancer. Recurrence or progression-free survival event by 8 or 12 months [31] | +2.3<br>−4.3 | +8.3<br>+12.9 |
| GSE51373 | 28 | 0/2 | Ovarian cancer. Progression-free survival under 8 versus over 18 months [32] | −9.5 to +23.8<br>— | −57.1 to −23.8<br>— |
| GSE63885 | 70 | 0/0 | Ovarian cancer. Complete versus incomplete clinical response (training only) [33] | — | — |
| GSE30161 | 45 | 2/2 | Ovarian cancer. Complete versus incomplete clinical response [34] | +34.8 to +37.8<br>+2.8 to +5.8 | +2.2 to +5.2<br>+31.0 to +33.7 |
| GSE183635 | 271 | 4/4 | Ovarian cancer. Stage I or I–II disease versus asymptomatic controls [35] | +60.0 to +82.0<br>−1.0 to +15.5 | +14.1 to +40.0<br>−15.4 to +15.9 |
| GSE158508 | 41 | 1/1 | Ovarian cancer. Stage I–II disease versus benign gynecologic controls [36] | +18.0<br>−2.0 | +22.0<br>+2.0 |
| IMvigor210 | 298 | 10/10 | Urothelial cancer. Progression or stable disease versus objective response, and progression versus nonprogression [37] | −11.5 to +26.7<br>+5.1 to +35.3 | −5.2 to +30.0<br>+14.8 to +43.1 |
| CheckMate (Braun) | 171 | 4/4 | Kidney cancer. Progression or stable disease versus objective response on nivolumab [38] | −15.9 to +7.0<br>−15.8 to +17.0 | −13.5 to +2.4<br>+2.4 to +13.4 |
| JAVELIN 101 | 683 | 8/8 | Kidney cancer. Objective response, stable disease and progression contrasts, including progression versus nonprogression, by treatment arm [39] | −4.6 to +24.4<br>−3.2 to +20.5 | −0.7 to +17.3<br>+5.2 to +21.2 |
| Liu | 68 | 1/1 | Melanoma. Progression versus nonprogression on pembrolizumab [40] | −0.1<br>+31.2 | +4.1<br>−5.5 |
| GSE104580 | 147 | 0/1 | Liver cancer. Response to transarterial chemoembolization | +45.5<br>— | +37.7<br>— |
| GSE31312 | 470 | 2/2 | Large B-cell lymphoma. Complete versus partial or incomplete remission after R-CHOP [41] | +19.5 to +33.2<br>+19.5 to +24.0 | +8.5 to +10.5<br>+10.4 to +17.8 |
| AAML1031 | 903 | 2/2 | Pediatric AML. Complete remission after course 1 or 2 [42] | +9.2 to +31.7<br>+7.5 to +8.8 | +4.1 to +8.9<br>+4.5 to +11.1 |
| AAML0531 | 403 | 2/2 | Pediatric AML. Complete remission versus nonremission or explicit induction failure [43] | +40.5 to +42.4<br>+27.0 to +28.5 | +7.3 to +10.5<br>+8.3 to +9.8 |
| GSE106291 | 235 | 1/1 | Adult AML. Resistance versus sensitivity to induction therapy [44] | +45.4<br>+17.9 | +27.9<br>+22.1 |
| GSE7440 | 81 | 1/1 | Pediatric ALL. Slow versus rapid marrow response at day 7 [45] | +10.5<br>+4.2 | +28.1<br>+24.1 |
| GSE12288 | 222 | 1/1 | Coronary artery disease. Established disease versus control [46] | +18.5<br>+15.7 | +9.5<br>+20.8 |
| GSE78068 | 140 | 1/1 | Rheumatoid arthritis. Remission at six months on infliximab [47] | −0.2<br>+12.0 | −0.6<br>+10.6 |
| Pediatric RISK | 69 | 2/2 | Crohn’s disease. Durable steroid-free remission at 18 and 24 months [48] | −14.5 to −8.9<br>+1.2 to +9.9 | −14.5 to −0.9<br>+1.0 to +19.1 |
| GSE109142 | 153 | 3/3 | Ulcerative colitis. Week 4 remission after intravenous or oral corticosteroids [49] | +16.6 to +27.0<br>−4.5 to +26.6 | +12.1 to +27.6<br>+10.5 to +20.3 |
| GSE206285 | 176 | 1/1 | Ulcerative colitis. Week 8 mucosal healing after ustekinumab [50] | +7.6<br>+13.6 | −3.6<br>+18.1 |

<sup>1</sup> The numerator gives the number of settings with matched clinical predictions. The denominator gives all settings evaluated in the dataset. <sup>2</sup> Δ is the outcome rate among selected patients minus the rate among all tested patients, in percentage points (pp). At the nominal 10% cutoff, the poor-outcome column uses patients ranked most likely to have the poor outcome, and the favorable-outcome column uses those ranked most likely to have the favorable outcome. For breast cancer chemotherapy, the outcomes are residual disease and pathological complete response, respectively. For sepsis, they are death and survival at 28 days. Each cell shows the RNA model on the first line and the clinical-only model on the second. Ranges span the same settings for both models. Where no clinical score was available, the RNA range covers all settings and a dash marks the missing comparison. GSE63885 supplied training data only. RNA N counts distinct RNA sample identifiers used within each dataset. The I-SPY 2 row includes 179 standard-therapy patients. Table 3 reports the expanded cohort of 987.

Table 1 shows how often patients selected at either end of a ranking experienced the corresponding outcome. Each row identifies the dataset, sample count, and clinical endpoints. We selected a nominal 10% of held-out patients at each end. When clinical predictors were available, we compared RNA and clinical rankings using the same patients and selection counts. As an example of the results which follow, in the external breast cancer validation cohort (GSE25065), residual disease at the unfavorable end of the RNA ranking exceeded its overall frequency by 17.8–22.7 percentage points, and pathological complete response at the favorable end by 24.8–29.6 points. The corresponding differences with clinical predictors were 14.7–23.1 and 8.8–13.8 points. Ranges summarize differences across settings within a dataset.

The main benchmark drew on 39 RNA expression datasets. We counted each source once, including trial releases that pool treatment arms. The 115 settings differed by endpoint, subgroup, follow-up time, partition or preprocessing. For example, SCAN-B [26] contributed one dataset and two five-year outcomes, distant recurrence and overall survival. Table 1 counts sample identifiers within each source across all training and test partitions, reconciling alternate identifiers where necessary. We reconciled 81 historical evaluations with the benchmark. Eleven had insufficient training support, three had disputed labels, and one used a superseded outcome encoding (see Supplementary Data 1 and the reconciliation in the results archive). Subsequent molecular and imaging studies are reported separately.

The primary common comparator was ridge regression on gene expression [51]. Within a training partition, measured genes were centered and scaled, unavailable values were imputed using training information, and invariant features were removed. Gene blocks were normalized for feature count. The fitted model produced a continuous favorable-outcome score. Specimen processing and normalization already performed by the source investigators could involve the entire source cohort. Alternative representations included pathway summaries, clinical variables, and features based on protein interactions or shared predicted metabolite associations [52,53]. Those comparisons used matched patients and partitions where available. Ridge distributes weight across correlated transcripts and shrinks coefficients toward zero [51]. This limits variance when genes greatly outnumber patients and gives each cohort a common comparator without requiring a short, potentially unstable list of selected genes.

In the Gleason 7 subgroup, we asked whether tumor RNA measured at diagnosis could distinguish an indolent course from subsequent metastasis or death from prostate cancer among men with the same total grade. We used the common gene-level benchmark and, for Figure 1, refitted the gene-level and clinical ridge models in 50 fixed stratified splits of 78 training and 39 test men. As a published-signature comparator, we computed the cell cycle progression (CCP) score [54] without fitting, as the mean standardized expression of the 19 of its 31 genes measured on the DASL panel, in the same splits. We examined the leading principal components of the Gleason 7 expression data for association with outcome and processing batch and, as a sensitivity analysis, added year of diagnosis to the clinical model.

**Figure 1.**
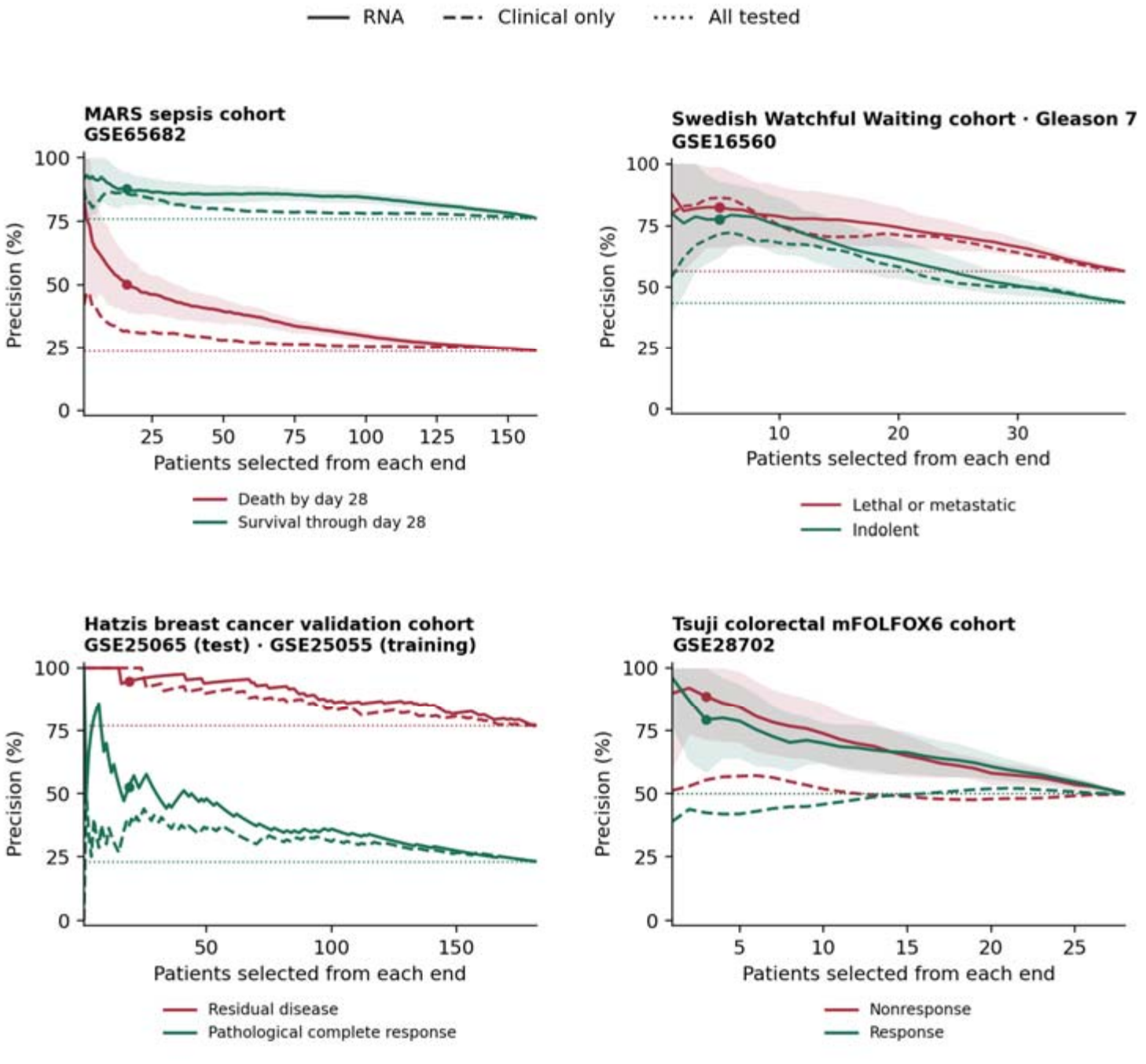
Prognosis and chemotherapy response in sepsis, Gleason 7 prostate cancer, breast cancer, and colorectal cancer. All panels use gene-level RNA ridge regression; the Gleason 7 panel shows the 50 fixed splits described in Methods. The external breast test has no SD band. Solid curves show RNA, dashed curves clinical predictors alone, and dotted lines all-tested outcome frequencies. Red denotes adverse outcomes and green favorable outcomes. Shading gives ±1 split-level SD for RNA. Dots mark the Table 2 cutoff. At the dots, RNA led at both ends in sepsis and colorectal cancer. Clinical precision was higher for aggressive prostate cancer and residual breast disease, and lower for the opposite outcomes. In reading order, the panels show MARS (GSE65682), the Swedish Watchful Waiting cohort (GSE16560), the Hatzis validation cohort (GSE25065, trained on GSE25055), and the Tsuji mFOLFOX6 cohort (GSE28702).

**Table 2.**
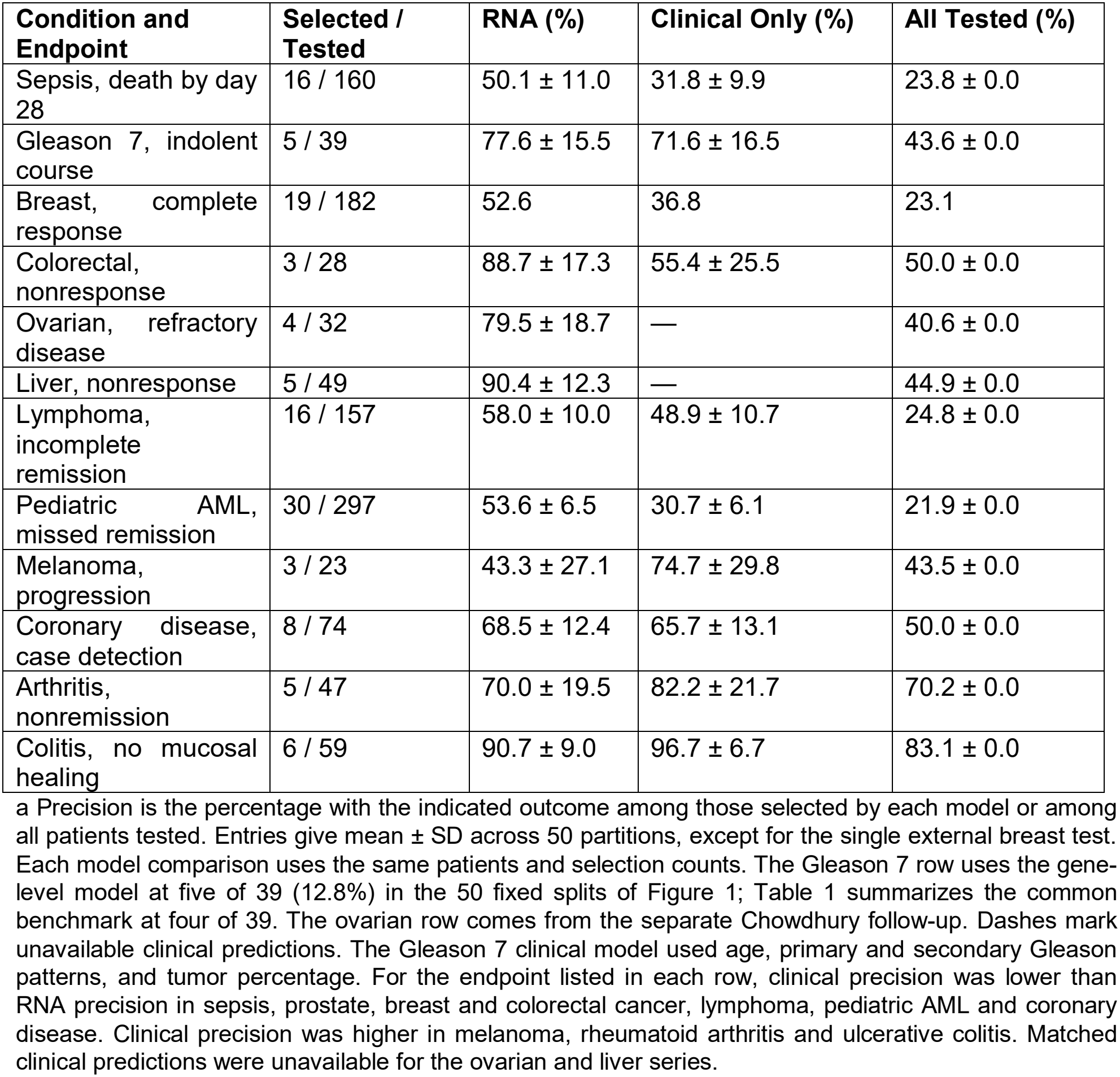
Representative clinical settings ^a^.

| **Condition and Endpoint** | **Selected / Tested** | **RNA (%)** | **Clinical Only (%)** | **All Tested (%)** |
|---|---|---|---|---|
| Sepsis, death by day 28 | 16 / 160 | 50.1 ± 11.0 | 31.8 ± 9.9 | 23.8 ± 0.0 |
| Gleason 7, indolent course | 5 / 39 | 77.6 ± 15.5 | 71.6 ± 16.5 | 43.6 ± 0.0 |
| Breast, complete response | 19 / 182 | 52.6 | 36.8 | 23.1 |
| Colorectal, nonresponse | 3 / 28 | 88.7 ± 17.3 | 55.4 ± 25.5 | 50.0 ± 0.0 |
| Ovarian, refractory disease | 4 / 32 | 79.5 ± 18.7 | — | 40.6 ± 0.0 |
| Liver, nonresponse | 5 / 49 | 90.4 ± 12.3 | — | 44.9 ± 0.0 |
| Lymphoma, incomplete remission | 16 / 157 | 58.0 ± 10.0 | 48.9 ± 10.7 | 24.8 ± 0.0 |
| Pediatric AML, missed remission | 30 / 297 | 53.6 ± 6.5 | 30.7 ± 6.1 | 21.9 ± 0.0 |
| Melanoma, progression | 3 / 23 | 43.3 ± 27.1 | 74.7 ± 29.8 | 43.5 ± 0.0 |
| Coronary disease, case detection | 8 / 74 | 68.5 ± 12.4 | 65.7 ± 13.1 | 50.0 ± 0.0 |
| Arthritis, nonremission | 5 / 47 | 70.0 ± 19.5 | 82.2 ± 21.7 | 70.2 ± 0.0 |
| Colitis, no mucosal healing | 6 / 59 | 90.7 ± 9.0 | 96.7 ± 6.7 | 83.1 ± 0.0 |

a Precision is the percentage with the indicated outcome among those selected by each model or among all patients tested. Entries give mean ± SD across 50 partitions, except for the single external breast test. Each model comparison uses the same patients and selection counts. The Gleason 7 row uses the gene-level model at five of 39 (12.8%) in the 50 fixed splits of Figure 1; Table 1 summarizes the common benchmark at four of 39. The ovarian row comes from the separate Chowdhury follow-up. Dashes mark unavailable clinical predictions. The Gleason 7 clinical model used age, primary and secondary Gleason patterns, and tumor percentage. For the endpoint listed in each row, clinical precision was lower than RNA precision in sepsis, prostate, breast and colorectal cancer, lymphoma, pediatric AML and coronary disease. Clinical precision was higher in melanoma, rheumatoid arthritis and ulcerative colitis. Matched clinical predictions were unavailable for the ovarian and liver series.

Most internal evaluations used 50 stratified two-to-one training/test partitions. We retained original chronological and external partitions where available and report them explicitly. In the main benchmark, for a test group of size n, a nominal selection fraction f selected the ceiling of n × f patients from each end. Poor-outcome precision was the fraction with the adverse endpoint among the lowest favorable scores. Favorable precision was the fraction with the favorable endpoint among the highest scores. Background was the corresponding frequency among all tested patients. We report mean precision over partitions and retain absolute selection counts. For repeated partitions, we report the sample standard deviation (SD) of precision across splits. Because patients could recur across splits, this SD describes sensitivity to the partition. The SD of the all-tested frequency is zero when stratification fixes the number of outcomes in every test set.

For the descriptive source-level comparison, we averaged contexts within a parent source and then weighted sources equally within each clinical family. We excluded settings with limited training support, the separately held-out cohort, and historical comparison designs from this summary. An above-background count records the direction of enrichment. It does not establish significance in each source. For the 19 treatment sources with matched clinical predictions, we compared paired source-level precision with two-sided sign and Wilcoxon signed-rank tests [55] and estimated 95% intervals for the mean difference from 10,000 bootstrap resamples of sources. Clinical utility, calibrated individual probabilities, and benefit from acting on a score will require additional evaluation [12,56]. We report the signed gain in percentage points and the ratio of selected precision to background. Coverage is the fraction of tested patients selected; event capture is the fraction of all observed target outcomes included. For the main examples, we estimated 95% precision intervals from 5,000 resamples of unique patients, keeping each person’s repeated test appearances together and holding fitted scores and selections fixed. These intervals describe patient sampling conditional on the saved rankings. They omit variability from model refitting and cohort transfer. For single test sets we used Wilson intervals at the observed selected count [57]. Supplementary Data 2 also gives the 5th and 95th percentiles across splits as descriptive measures of split variability.

To test whether prior outcomes could guide the choice between RNA alone and clinical predictors alone, we compared their precision in three validation folds within each training set. We made a separate choice for each outcome end at the nominal 10% selection fraction, using RNA when its mean validation precision was higher and clinical predictors when they tied or training support was insufficient. We then applied that choice to the held-out patients. This exploratory comparison used the same 19 treatment sources and source weighting as the fixed-model comparison.

Two follow-up analyses retained the original 39-dataset benchmark as the denominator for its summaries. In I-SPY 2 [21], we expanded the trial population from the previously reported 179 standard-therapy patients to 987 unique patients. We fitted shared ridge models across regimens in 20 two-thirds training and one-third test partitions stratified by regimen and pathological complete response (pCR). Clinical predictors were hormone-receptor status, HER2 status and assigned regimen. In a sensitivity analysis, we added the MammaPrint 70-gene risk class [5] recorded in the public trial annotation (High1 versus High2) to the clinical and joint models, using the same partitions. Because receptor-and-regimen scores take few distinct values within a regimen, scores were rounded to eight decimal places before the fractional tie rule was applied. We also varied the weight of the clinical kernel in the joint model from 0.1 to 1.0. We ranked held-out patients within each regimen and rounded the selected count up before combining hits across regimens. In the 736 patients with matched protein measurements, we repeated the fits and fixed the middle group at the central 40% of test RNA ranks within regimen. The source assays had been normalized before partitioning. Paired intervals resampled patients 5,000 times with all their held-out selections and fitted rankings held fixed.

For external sepsis testing, we fitted RNA, age-and-sex, and joint ridge models on all 479 MARS patients, then fixed the coefficients before joining the UK outcomes. Both GAinS releases measured 8,623 of the 9,824 training genes with usable variation. We standardized those genes within each unlabeled UK release to accommodate assay differences and set unavailable standardized features to zero. Age and sex were available in both studies [2]. As published-signature comparators in E-MTAB-4421, we computed the Stanford 12-gene mortality score [58] as the mean log2 expression of its eight upregulated genes minus that of its four downregulated genes (nine of 12 genes mapped), and used the sepsis response signature group recorded in the release [2]. GAinS contributed to the derivation of both signatures, which favors them in this comparison. We also report the area under the receiver operating characteristic curve over the full ranking. We evaluated each release separately at the nominal 10% cutoff and averaged over exact score ties. Conditional intervals resampled test patients 3,000 times, recalculating the selection threshold while keeping scores fixed.

In an exploratory analysis, we grouped matched RNA and clinical comparisons by the number of held-out patients selected at each end of the ranking at the nominal 10% cutoff. For this analysis, the expanded I-SPY 2 cohort replaced the standard-therapy series. The two external GAinS releases contributed only to the separate external evaluation (Table 3). Within each size group, we averaged settings from the same source before giving each source equal weight. A source could contribute to two groups when its endpoints had different denominators. To ask whether the concentration of outcomes at the ends of the ranking requires a distinct subgroup of determined patients, we modeled each patient’s outcome as a function of a normal score derived from the out-of-sample rank. Scores were averaged over test appearances (I-SPY 2, 20 splits; Gleason 7 gene-level ridge, 50 splits) or taken from a single external test (GSE25065 scored with a model trained on GSE25055; GAinS E-MTAB-4421). A single-latent-variable (liability-threshold) model assumes that the outcome occurs when an unobserved continuous state exceeds a threshold and that the RNA score is correlated with that state. It reduces to probit regression on the normal score, with latent correlation b/√(1+b²) for slope b. We compared it with the same model allowing a floor and ceiling on outcome probability, and in I-SPY 2 with a three-component mixture of determined-unfavorable, determined-favorable and undetermined patients, using likelihood ratios referred to parametric bootstrap replicates under the single-variable model and the Bayesian information criterion (BIC). To ask what the RNA ranking reads, we summarized four expression programs in I-SPY 2 as the mean standardized expression of their genes: proliferation (the 11 PAM50 proliferation genes [59]), ER/luminal (ESR1, PGR, BCL2, SCUBE2, FOXA1, GATA3, MAPT, NAT1), the HER2 amplicon (ERBB2, GRB7, STARD3, PGAP3) and immune/interferon-γ activity (CD8A, CD3E, GZMA, GZMB, PRF1, CXCL9, CXCL10, IDO1, STAT1, LAG3). We regressed the averaged out-of-sample RNA rank on these programs and refitted the ridge model on the four programs alone in the same partitions. To ask whether the ranking is regimen-specific, we trained on 12 regimens and ranked the patients of the held-out regimen. Among protein-matched patients in the top 30% of within-regimen RNA ranks, we asked which data predicted pCR beyond the assigned regimen, using L2-regularized logistic regression in 20 repeats of fivefold cross-validation. In the Hatzis cohorts, we related RNA rank to residual cancer burden class [6]. These analyses were exploratory.

**Table 3.**
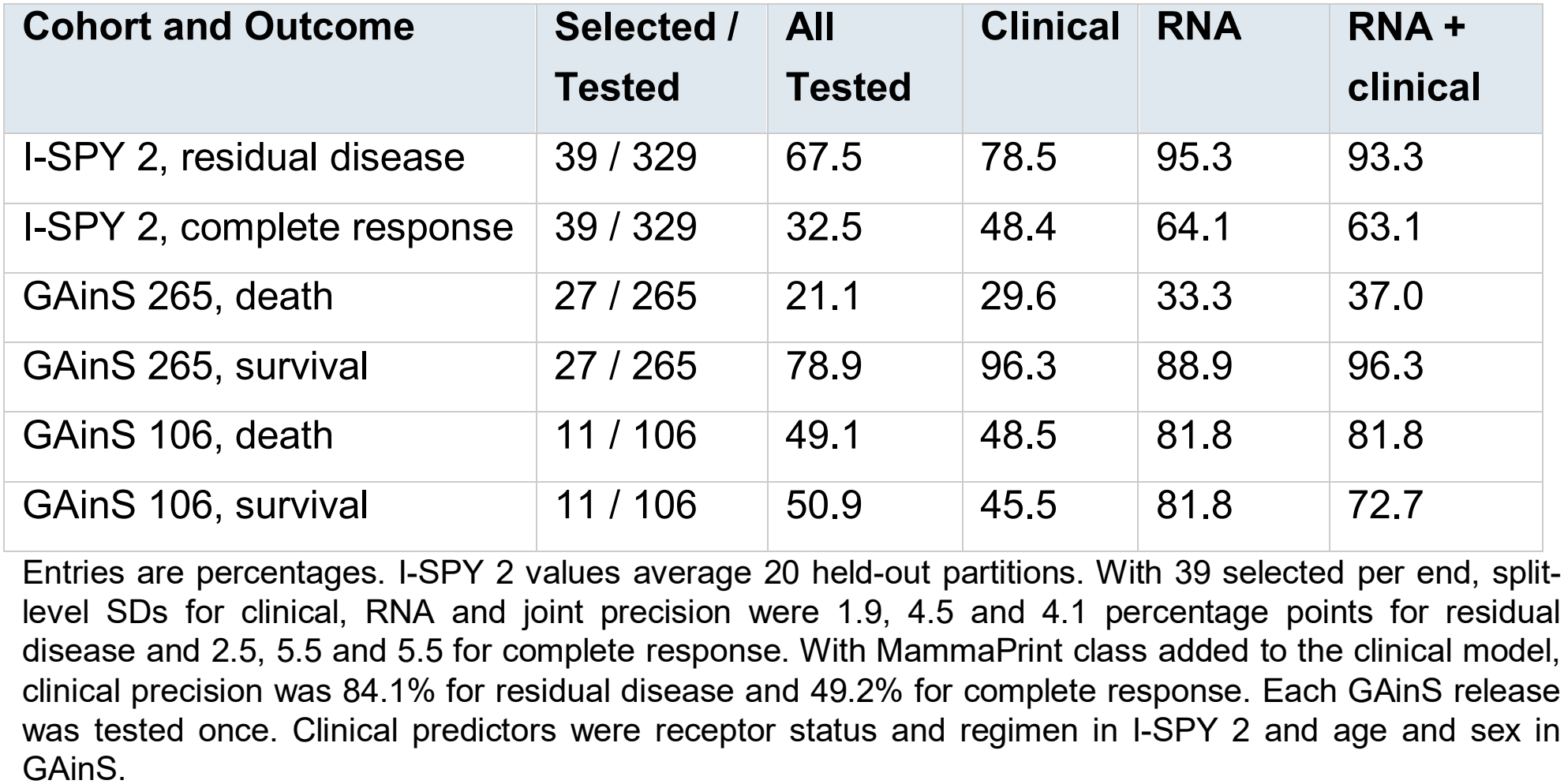
Outcome precision in the expanded and external cohorts.

## Results

The 39 datasets contributed 13,794 within-source sample records (Table 1). Nine ovarian specimens appeared in both platelet datasets [35,36] and were excluded from training for the benign-control test. The distinct patient total is unknown because cross-study linkage is incomplete. At the nominal 10% cutoff, giving each of the 115 settings equal weight, mean unfavorable-outcome precision was 55.1% versus 39.5% among all tested patients. Mean favorable-outcome precision was 71.7% versus 60.5% overall (Supplementary Data 3). Settings from the same source can overlap. At the nominal 10% adverse-outcome cutoff, gene-level RNA precision exceeded the corresponding background in 18 of 20 eligible treatment sources, five of five prognosis sources, and two of two diagnosis sources. Mean precision and mean background were 69.2% and 50.6% for treatment, 50.9% and 32.1% for prognosis, and 83.4% and 36.5% for diagnosis. The latter two groups contain few sources. Table 2 illustrates the clinical diversity and gives the number selected, which determines how much weight can be placed on an extreme percentage. Figures 1–3 show the cumulative precision at every selection size for the twelve settings in Table 2. The source-level gains were 18.6 percentage points for treatment, 18.8 for prognosis, and 46.9 for diagnosis. Each is a difference of equally weighted source means; the diagnosis estimate rests on only two sources. Figure S1 displays both gains for every setting, including settings below background. Supplementary Data 3 gives the corresponding ratios and coverage. For repeated partitions, Supplementary Data 3 also reports split-level standard deviations for selected and all-tested patients.

**Figure 2.**
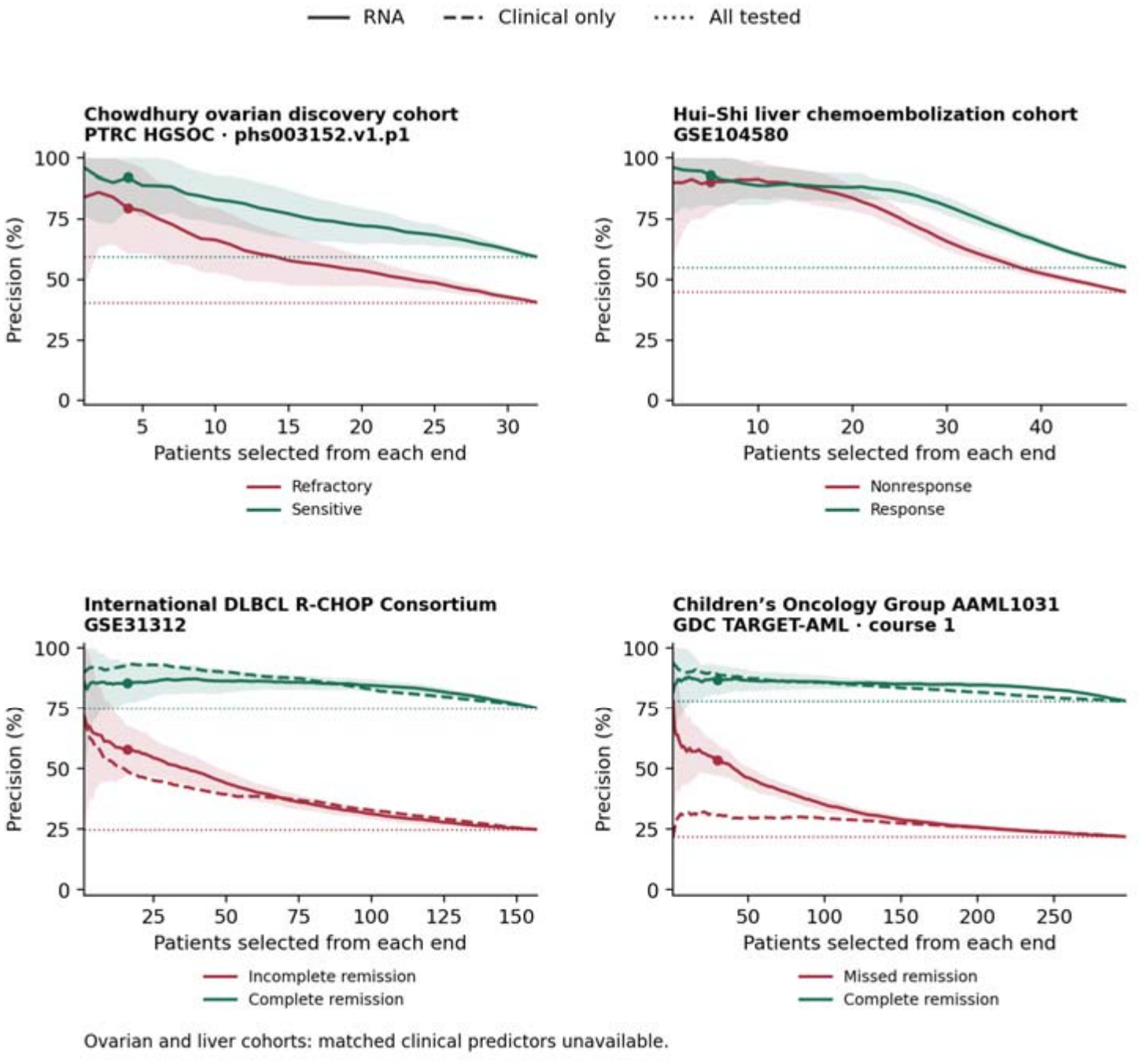
Treatment response in four diverse cancers. The ovarian and liver panels show RNA alone because matched patient-level clinical predictions were unavailable. Solid curves show RNA, dashed curves clinical predictors alone, and dotted lines all-tested outcome frequencies. Red denotes adverse outcomes and green favorable outcomes. Shading gives ±1 split-level SD for RNA. Dots mark the Table 2 cutoff. At the dots, clinical indicators had lower precision for missed or incomplete remission and higher precision for complete remission in both lymphoma and AML. In reading order, the sources are the Chowdhury PTRC ovarian discovery cohort (phs003152.v1.p1), the Hui–Shi liver cohort (GSE104580), the International DLBCL Rituximab-CHOP Consortium Program Study (GSE31312), and Children’s Oncology Group trial AAML1031 (GDC TARGET-AML).

**Figure 3.**
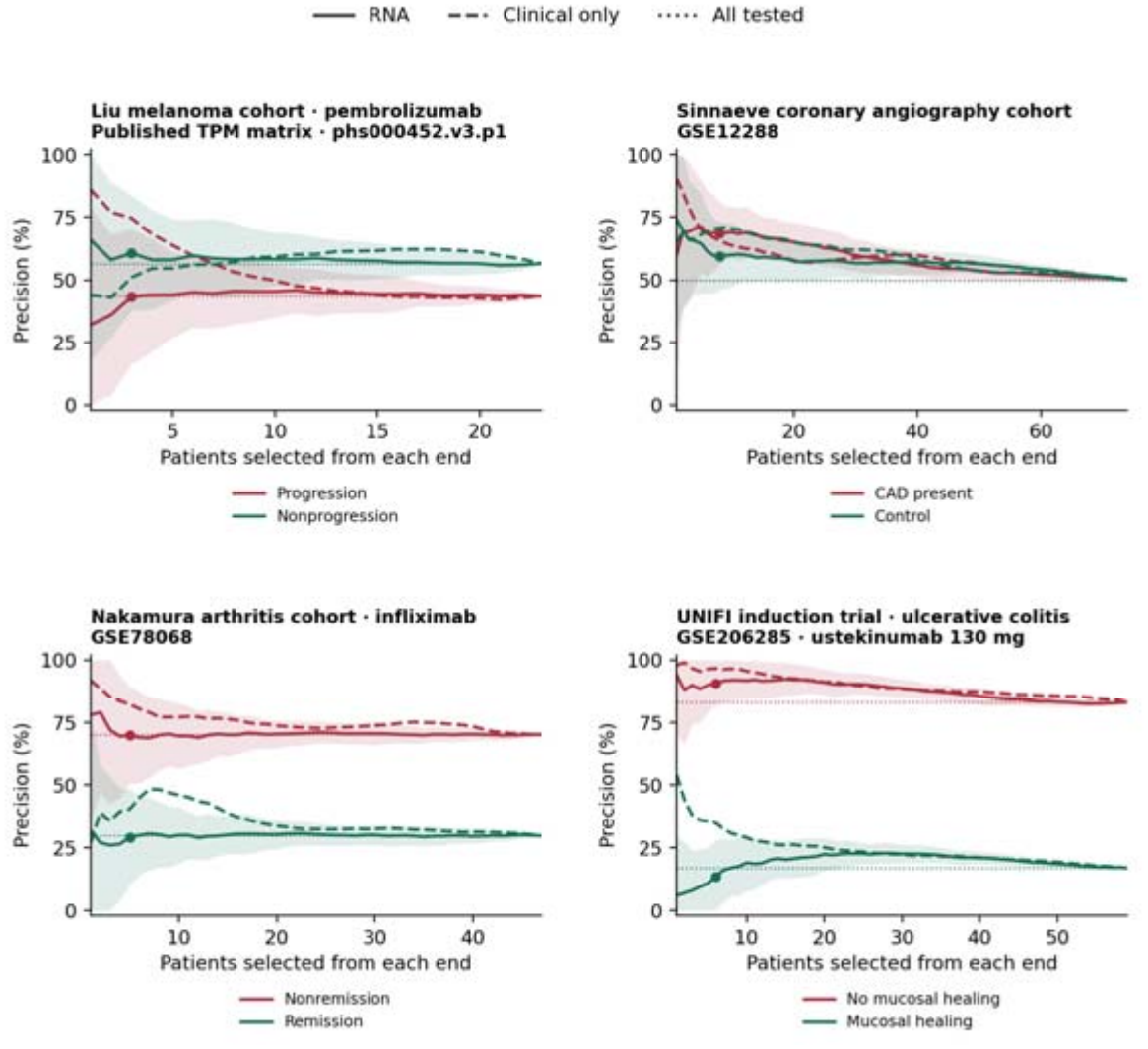
Diagnostic and treatment cases with limited enrichment. Panels show Liu melanoma (pembrolizumab subset, phs000452.v3.p1), Sinnaeve coronary disease (case–control, GSE12288), Nakamura arthritis (infliximab, GSE78068), and UNIFI colitis (ustekinumab, GSE206285). Solid, dashed and dotted lines show RNA, clinical and all-tested precision, respectively. Red and green denote adverse and favorable outcomes. Shading shows one RNA split-level SD. At the Table 2 cutoff (dots), clinical precision was higher for melanoma progression and coronary controls, lower for nonprogression and coronary cases, and higher at both ends for arthritis and colitis.

At the nominal 10% cutoff, RNA alone had higher observed precision than clinical predictors for poor outcomes in 13 of 19 treatment sources. Among these 13, the median advantage was 8.0 percentage points. In the other six, clinical predictors led by a median of 5.9 points. For favorable outcomes, RNA led in 10 sources (median advantage, 11.1 points) and clinical predictors led in nine (median advantage, 5.4 points). RNA led at both ends in seven sources, clinical predictors led at both ends in three, and the better-performing model depended on the end selected in nine. Neither count differed significantly from an even split (two-sided sign test, P = 0.17 and P = 1.0; Wilcoxon signed-rank test, P = 0.15 and P = 0.42). Each comparison used the same held-out patients and selection count for both models. We averaged settings within each source and weighted sources equally. The liver cohort lacked usable clinical predictors.

The largest advantages for identifying poor outcomes with RNA alone occurred in adult AML (GSE106291), where precision for resistance to induction therapy increased by 27.5 percentage points over clinical selection, and in TCGA ovarian cancer, where precision for platinum resistance or refractory disease increased by 27.0 points. In the breast cancer cohort GSE41998, RNA increased precision for pathological complete response by 41.7 points but decreased precision for residual disease by 5.8 points. Only four patients were selected per end per split in that comparison, and as such there may be too few patients to draw a general conclusion. The three sources in which clinical predictors led at both ends were rheumatoid arthritis treated with infliximab (by 12.2 points for nonremission and 11.2 for remission), ulcerative colitis treated with ustekinumab (6.0 for failure of mucosal healing and 21.7 for healing), and the CheckMate kidney cancer source (6.4 and 9.5 points across its adverse and favorable outcome contrasts). These counts describe observed differences in precision. They do not establish a reproducible advantage in each source.

How much did RNA add when clinical predictors were retained? For poor treatment outcomes, mean precision was 63.4% with clinical predictors alone, 68.1% with RNA alone and 68.2% with both. Adding RNA to the clinical model improved observed precision in 13 of 19 sources and reduced it in six. The mean paired gain was 4.8 percentage points (95% bootstrap interval, 1.4 to 8.4, from 10,000 resamples of the 19 source differences; Wilcoxon signed-rank P = 0.029). The combined model gained 20.6 points in TCGA ovarian cancer and 19.3 in adult AML but lost 8.2 in rheumatoid arthritis. For favorable treatment outcomes, the combined model improved precision in 14 of 19 sources, with a mean gain of 5.0 points across all 19 (95% bootstrap interval, 1.7 to 9.0; Wilcoxon P = 0.012). The clearest source-level evidence therefore concerns the information RNA adds to clinical predictors, rather than RNA replacing them. For poor outcomes in five prognosis sources, mean precision was 47.9% with clinical predictors, 50.9% with RNA and 55.2% with both. In two diagnostic sources, the corresponding values were 48.3%, 83.4% and 82.8%. Supplementary Data 5 gives each paired source comparison.

Choosing the model from training data yielded mean held-out precision of 67.1% for poor treatment outcomes, compared with 63.4% when always using clinical predictors and 68.1% when always using RNA. For favorable outcomes, the corresponding values were 64.9%, 61.7% and 65.1%. The preferred model sometimes depended on the clinical question even within one cohort. In breast cancer (GSE41998), training favored RNA for identifying pathological complete response in 42 of 50 splits and favored clinical predictors for identifying residual disease in 39 of 50. For adult AML induction resistance (GSE106291), training favored RNA in 47 of 50 splits. Supplementary Data 6 gives the choice frequencies and held-out precision for each setting and outcome. The 50 partitions reuse the same patients.

Table 2 compares individual endpoints at the selection count shown in each row. Of the 12 representative endpoints, 10 had matched RNA-only and clinical-only predictions. RNA had higher observed precision for seven of these endpoints, and clinical variables had higher precision for three. The ovarian and liver endpoints lacked matched clinical predictions. Which model had higher precision could also depend on the end of the ranking. For example, in the external breast cancer cohort, RNA identified 10 complete responses among 19 patients selected at the favorable end, compared with seven using clinical variables. At the unfavorable end, RNA identified 18 cases of residual disease among 19 selected, compared with all 19 using clinical variables (Figure 1).

### Sepsis

Among 479 patients in the Molecular Diagnosis and Risk Stratification of Sepsis (MARS) cohort (GSE65682), each test split contained 160 people. Mortality was 50.1% among the 16 ranked at greatest risk, against 23.8% overall. Survival at the opposite end was 87.9%, against 76.3%. Thus, selecting roughly one patient in ten doubled the mortality fraction but captured only about one fifth of deaths. A full clinical severity score was unavailable for comparison [1]. At 10% coverage, the mortality enrichment ratio was 2.11 and the selected group contained 21.1% of observed deaths. Its conditional 95% precision interval was 38.0–61.6%. Most deaths therefore occurred outside that group. For the same 16 high-risk selections per split, mortality was 31.8% using age, recorded gender and diabetes status, 50.1% using RNA and 51.6% using both. The dataset lacked a complete admission severity score, leaving the incremental value of RNA over standard sepsis assessment unresolved.

### Prostate cancer

The Gleason 7 subgroup of the Swedish Watchful Waiting cohort (GSE16560) consisted of 117 men, including 50 with an indolent course and 67 with lethal or metastatic disease. In the common gene-level benchmark, four of 39 test patients were selected at each end per split. Precision for an indolent course was 84.0% with RNA alone and 69.3% with clinical predictors alone (age, primary and secondary Gleason patterns, and tumor percentage). For lethal or metastatic disease, precision was 77.0% with RNA and 85.5% with clinical predictors. In the 50 fixed splits used for Figure 1, with five men selected per end, indolent-course precision was 77.6% with RNA and 71.6% with the clinical model, against 43.6% overall, and precision for lethal or metastatic disease was 82.4% and 86.4%, respectively. Tumor RNA thus identified a subgroup enriched for an indolent course, whereas the clinical model had higher observed precision for lethal or metastatic disease. This enrichment was partly confounded by the period of diagnosis. Men with an indolent course were diagnosed later than those with lethal disease (median 1993 versus 1990), and year of diagnosis alone gave 77.8% precision for an indolent course and 76.0% for lethal disease at five selected per end. Adding year of diagnosis to the clinical model raised indolent-course precision to 88.4%, and adding RNA to that model changed precision little (90.4% and 79.2%). The two largest expression axes in this cohort reflected RNA quality and processing batch and carried no outcome information. Prioritizing men with primary Gleason pattern 3 yielded about 51% indolent courses. A published proliferation signature did not reproduce the enrichment: the CCP score [54] gave 38.8% precision for an indolent course and 67.2% for lethal or metastatic disease at five selected per end. Incomplete gene coverage and the assay platform limit this comparison. The historical selection of extreme courses limits application to contemporary active surveillance [4], and a contemporary multivariable surveillance model remains the relevant clinical benchmark [60]. Whether the score can guide surveillance for an individual patient requires validation in an independent contemporary cohort. Figure 1 compares the RNA and clinical rankings as more patients are selected at each end in sepsis, Gleason 7 prostate cancer, breast cancer and colorectal cancer.

### Transfer across cohorts and regimens

Breast cancer provided the clearest external evidence. The model was trained on the Hatzis neoadjuvant chemotherapy discovery cohort (GSE25055) [6]. Among 182 patients in the external validation cohort (GSE25065), 18 of the 19 ranked most likely to have residual disease did so (94.7%, against 76.9% overall). At the opposite end, 10 of 19 achieved pathological complete response (52.6%, against 23.1%). In a separate held-out test set of 71 patients from GSE163882, the prespecified training-selected model identified residual disease in all eight selected patients versus 46 of 71 overall. The 95% Wilson interval for eight of eight was 67.6–100%. Gene-level ridge identified residual disease in seven of the eight patients it selected. The external complete-response estimate of 10/19 had a Wilson interval of 31.7–72.7%. The selected 10.4% of patients contained 23.8% of all complete responders. In the external breast cohort, the clinical model identified seven complete responses per 19 selected, compared with ten using RNA. For residual disease, the clinical model identified 19 of 19 and RNA identified 18.

In the Tsuji colorectal cancer cohort (GSE28702), the original chronological split included 54 earlier patients for training and 29 later patients treated with modified FOLFOX6 for testing [14]. All three patients selected at each end had the corresponding outcome. Across repeated internal splits, gene-level precision was 88.7% for nonresponse and 79.3% for response, each against a 50% test background. In ovarian cancer, pretreatment RNA from the Chowdhury PTRC high-grade serous ovarian cancer discovery cohort (processed FFPE discovery RNA-seq, dbGaP phs003152.v1.p1) ranked refractory and sensitive patients at 79.5% and 92.0% precision, respectively, selecting four of 32 per end (Figure 2). The backgrounds were 40.6% and 59.4%. Among 14 external patients, the nominal 10% cutoff selected two per end. Both patients selected for refractory disease were refractory, and one of the two selected for sensitivity was sensitive. At the nominal 20% cutoff, the corresponding counts were three of three and two of three. This series deliberately selected response extremes [61]. For three correct selections out of three, the 95% Wilson interval is 43.9–100%. This applies to each end of the chronological colorectal test and to the refractory end of the external ovarian test. Figure 2 shows how the frequencies of refractory and sensitive ovarian cancers change as selection widens, alongside the corresponding treatment outcomes in liver cancer, lymphoma and pediatric AML.

The Hui–Shi hepatocellular carcinoma chemoembolization cohort (GSE104580) showed enrichment at both ends, as did the incomplete-remission comparison in the International DLBCL Rituximab-CHOP Consortium Program Study (GSE31312) [41]. Pediatric acute lymphoblastic leukemia, adult acute myeloid leukemia (AML), urothelial cancer and kidney cancer varied with endpoint and treatment. Precision for progression during pembrolizumab treatment in melanoma was close to the overall progression rate (Figure 3). In the kidney nivolumab comparison [38] of progression versus objective response, poor-outcome precision was 62.0% against 63.9%. The Nakamura rheumatoid arthritis cohort (GSE78068) [47] showed little separation for infliximab remission. The UNIFI ulcerative colitis induction trial (GSE206285, ustekinumab 130 mg) [50] showed enrichment for failure of mucosal healing while favorable precision fell below background. These results locate clinical settings in which the same evaluation gave weak or asymmetric performance. The pediatric AML first-remission comparison used Children’s Oncology Group trial AAML1031 (GDC TARGET-AML) [42]. The pembrolizumab comparison used the Liu melanoma cohort’s published RNA expression matrix and clinical supplement (dbGaP phs000452.v3.p1) [40].

The Sinnaeve coronary angiography cohort (GSE12288) assessed diagnosis from blood RNA [46]. A separate study in 97 patients undergoing carotid surgery [62] assessed subsequent myocardial infarction or ischemic stroke and produced little useful event enrichment. Ovarian platelet RNA likewise concerned diagnosis. Additional analyses included triple-negative and invasive ductal breast cancers, recurrence in SCAN-B, pediatric inflammatory bowel disease, lung cancer and glioblastoma. Kawasaki disease findings remained exploratory because the published response counts [63] differed from those in GEO series GSE63881. Thyroid, uterine and pancreatic data had insufficient documented response support for the planned comparisons. In Figure 3, RNA identified a higher proportion of coronary disease cases than clinical predictors at the Table 2 cutoff, whereas clinical predictors had higher precision at both ends for arthritis and colitis.

### Expanded I-SPY 2 breast cancer cohort

The expanded I-SPY 2 neoadjuvant breast cancer trial analysis (NCT01042379, pretreatment RNA GSE194040) included 808 additional patients (987 versus 179). Of 329 patients tested per split, we selected 39 (11.9%) at each end after rounding within regimen (Table 3 and Figure 4). Figure 4 shows how precision changes as the fraction selected within each I-SPY 2 regimen increases. The lower panels show the external sepsis results.

**Figure 4.**
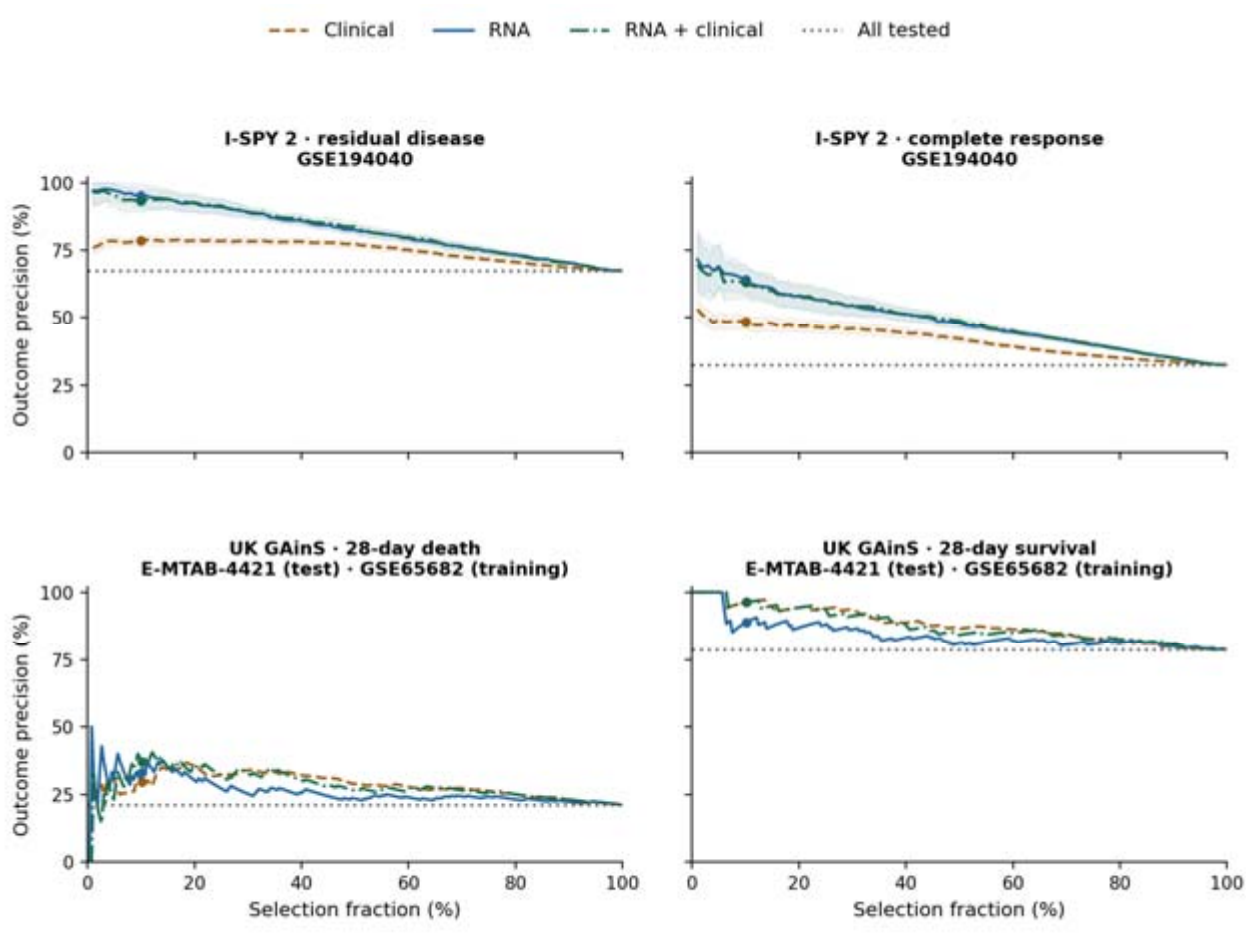
Patient selection in I-SPY 2 and the primary GAinS cohort. Each curve shows the frequency of the indicated outcome as selection expands from its predicted end. Dots mark the Table 3 cutoff. For I-SPY 2, the horizontal axis gives the requested percentage within regimen. Shading shows one split-level SD. The GAinS panels give the actual fraction of the external test cohort selected. Clinical predictors alone selected more survivors than RNA in GAinS, whereas RNA selected more complete responses and more residual disease in I-SPY 2. The upper panels use pretreatment RNA from I-SPY 2 (GSE194040). The lower panels show independent GAinS test patients (E-MTAB-4421) scored with models fitted in MARS (GSE65682).

Across 20 splits, RNA correctly identified a mean of 37.2 patients with residual disease and 25.0 with pCR in the respective groups, compared with 30.6 and 18.9 using clinical predictors. Thus, across 78 selections per split, RNA correctly assigned an average of 62.2 (79.7%) and clinical predictors 49.5 (63.4%). Patients could appear in multiple test splits. RNA increased residual-disease precision by 16.8 percentage points over the clinical model (conditional 95% interval, 12.3–21.2) and pCR precision by 15.7 points (8.3–22.7). Adding clinical variables to RNA yielded slightly lower mean precision than RNA alone for both outcomes. The receptor-and-regimen comparator omits MammaPrint, the 70-gene signature used to define I-SPY 2 subtypes [5,21]. Adding the recorded MammaPrint class raised clinical precision to 84.1% for residual disease and 49.2% for pCR, a mean of 32.8 and 19.2 correct per 39. RNA remained 11.2 and 15.0 points higher and led in all 20 splits at each end. Adding receptor status and MammaPrint class to RNA did not improve precision at any clinical-kernel weight tested (0.1 to 1.0), consistent with this information already being encoded in the expression profile. The information was concentrated at the ends of the ranking. Pooling within-regimen RNA ranks across the 20 splits, pCR occurred in 3.5% of the lowest decile and 64.1% of the highest, but in 31.6% of the middle 40%, close to the 32.5% overall frequency. RNA ranking had a mean area under the curve of 0.75 overall but only 0.59 within the middle 40%. An area under the curve averages over these weakly separated middle patients and therefore understates how strongly the ends are enriched. What does the ranking read? Four expression programs explained 62% of the variance in the out-of-sample RNA rank, chiefly immune/interferon-γ activity (Spearman correlation +0.60) and low ER/luminal expression (−0.59), with a smaller contribution from proliferation (+0.37) and little from the HER2 amplicon (−0.08). A ridge model restricted to these four programs selected a mean of 36.8 patients with residual disease and 23.0 with pCR per 39, close to the 37.2 and 25.0 obtained with all genes. The ranking was not regimen-specific: models trained without any patients from a regimen ranked that regimen’s patients with mean precision of 96.2% for residual disease and 67.2% for pCR, compared with 95.5% and 62.7% within the trial. Among the 219 protein-matched patients in the top 30% of RNA ranks, 58.4% achieved pCR. The assigned regimen alone predicted which of them did (cross-validated area under the curve 0.67); adding the RNA score raised this to 0.68, whereas receptor status, MammaPrint class, the four programs or 139 protein measurements added nothing. In the Hatzis discovery cohort, 12 of the 17 patients in the top RNA decile who did not achieve pCR had residual cancer burden class II or III rather than minimal residual disease. Figure 5 shows the mean number correctly selected at each end for all three models.

**Figure 5.**
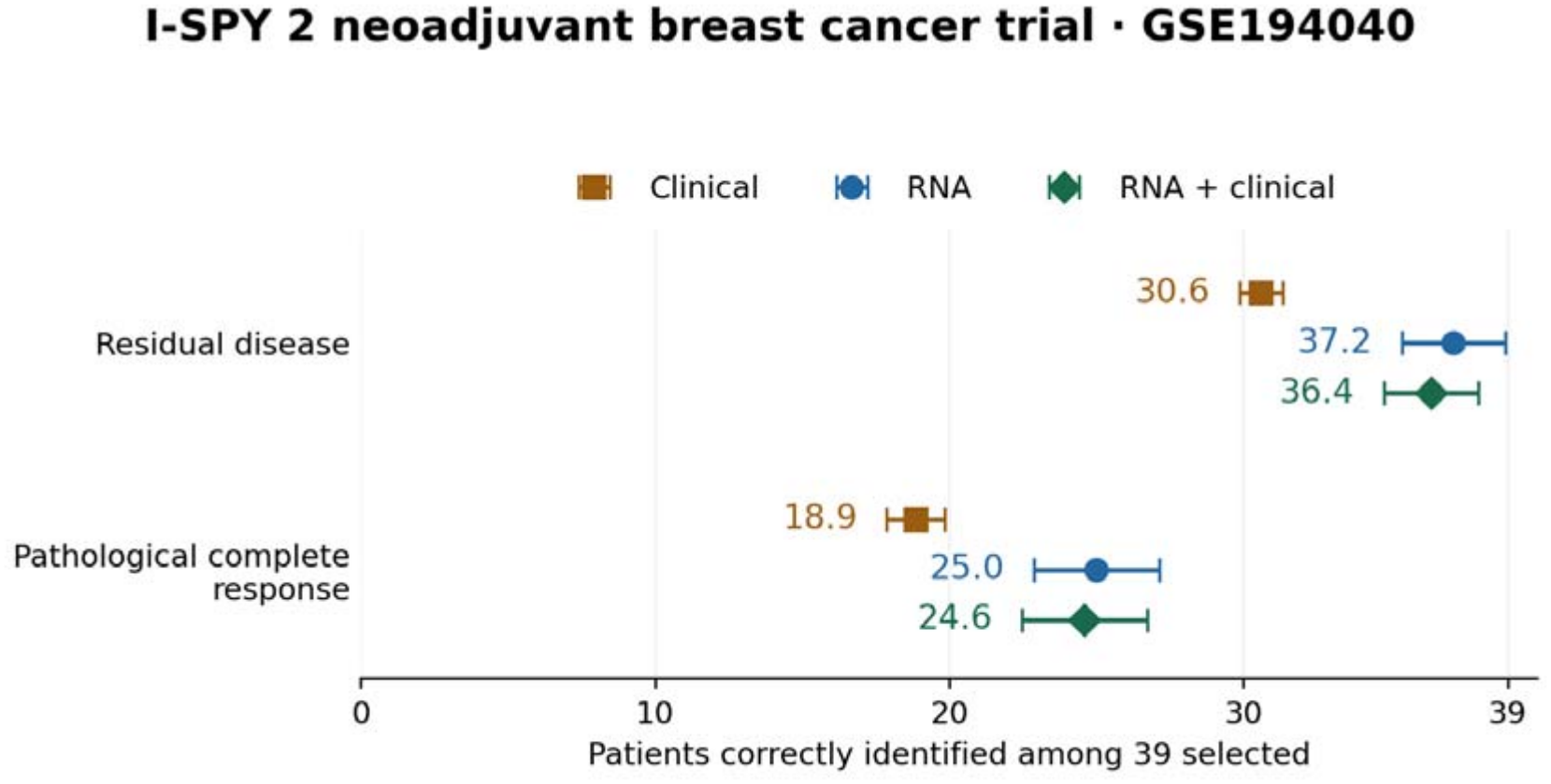
Correct assignments at each end of the I-SPY 2 ranking. Points show mean counts and bars show one standard deviation across 20 held-out splits. Each model selected 39 of 329 tested patients per end. Patients could recur across splits. Clinical counts average over ties at the selection boundary. RNA selected about six more patients with the predicted outcome per end than clinical indicators alone. The yield was higher for residual disease than for pathological complete response. All three models use the same I-SPY 2 trial patients (GSE194040).

### External transfer in the GAinS sepsis cohorts

In the UK Genomic Advances in Sepsis (GAinS) cohort (E-MTAB-4421), the model trained on MARS (GSE65682) was evaluated in 265 patients with sepsis due to community-acquired pneumonia. Of these, 56 died within 28 days (21.1%). Table 3 and Figure 4 compare mortality and survival among patients selected at each end of the ranking. Among the 27 selected at highest risk, the age-and-sex, RNA and joint models identified eight, nine and ten deaths, respectively. RNA exceeded age and sex by one death, a 3.7-point gain with a conditional 95% interval of −20.2 to +27.4. At the favorable end, age and sex identified 26 survivors versus 24 with RNA. Published signatures did no better. The Stanford 12-gene mortality score [58] identified eight deaths and 22 survivors, and the sepsis response signature group [2] identified 7.2 deaths and 22.4 survivors after averaging ties, although GAinS contributed to the derivation of both. Over the full ranking, age and sex had the highest area under the curve (0.67, against 0.59 for the MARS RNA model and 0.55 for the 12-gene score), yet the RNA model placed as many or more deaths in its highest-risk tail. A whole-ranking summary and precision at a fixed selection can therefore order models differently; in this cohort the differences at the tails were within sampling error. In a separate GAinS series (E-MTAB-4451) selected for roughly balanced outcomes, 52 of 106 patients died. RNA identified nine deaths in the highest-risk 11 (81.8%), against 48.5% expected precision with age and sex after averaging ties. The two series had substantially different mortality frequencies.

### Precision by size of the selected group

RNA’s mean advantage over the available clinical predictors, averaged across both ends of the ranking, was 2.8 percentage points with fewer than 10 patients selected per end, 6.7 with 10–19 patients, and 6.1 with 20 or more patients (Table 4). Among the three sources in the largest group, I-SPY 2 favored RNA for both residual disease and complete response. In pediatric AML, RNA gained 12.3 points for adverse outcomes and trailed by 1.3 points compared to clinical predictions for identifying pediatric AML patients that achieved remission. In SCAN-B, clinical predictors led by 4.8 and 1.8 points for adverse and favorable outcomes, respectively, in breast cancer prognosis. Precision varied less across splits in the larger groups. Because the size groups included different cohorts and endpoints, these comparisons do not establish an optimal cutoff.

**Table 4.** RNA precision by number of patients selected per end ^a^.

| **Selected per end** | **Sources** | **RNA gain, adverse** | **RNA gain, favorable** | **RNA SD, adverse** | **RNA SD, favorable** |
|---|---|---|---|---|---|
| <10 | 28 | +3.0 | +2.5 | 16.3 | 17.3 |
| 10–19 | 9 | +12.2 | +1.2 | 9.4 | 8.0 |
| ≥20 | 3 | +8.1 | +4.2 | 4.7 | 3.9 |

<sup>a</sup> Gain is RNA precision minus clinical precision in percentage points. The SD columns summarize the within-setting standard deviation of RNA precision across test splits, in percentage points, averaged by source. Repeated splits were available for 26, 8 and 3 sources, respectively. Source counts can overlap across rows.

### Patients in the middle of the ranking

Across 3,043 patients in eight cohorts, we examined whether patients repeatedly assigned to the middle of the RNA ranking had counterparts in the training data. We classified patients with at least five held-out appearances as stably in the middle if their scores fell between the 30th and 70th percentiles in at least 60% of those appearances. After balancing the two outcomes, nearby training patients agreed with the middle patient’s outcome about 49–52% of the time, versus 54–67% for patients consistently ranked toward the correct extreme. Middle patients had closer RNA neighbors in seven of eight cohorts. The comparison is descriptive because the correctly ranked extremes were defined using observed outcomes. This result suggests that for the middle ranked patients similar measured profiles can accompany different outcomes. The middle is defined by the model score, so compression of scores there is expected. A single latent variable is sufficient to produce this pattern. In I-SPY 2, a liability-threshold model with a latent correlation of 0.52 between the RNA score and the outcome-determining state reproduced the pCR frequency in each decile of the ranking with a root-mean-square error of 3.8 percentage points. Under such a model, selecting a small fraction at either end yields high precision even though the score explains only about a quarter of the latent variance, as selection theory predicts for a test of modest validity applied at a small selection ratio [64]. Allowing a floor and ceiling on outcome probability did not significantly improve the fit in I-SPY 2, the external Hatzis cohort, GAinS or Gleason 7 (bootstrap P = 0.065 to 0.69), and BIC favored the single-variable model in each. A three-component mixture fitted I-SPY 2 more closely (bootstrap P = 0.03) but did not resolve distinct groups, and BIC favored the single-variable model by 21. In I-SPY 2 the estimated ceiling on pCR was 68% (95% interval, 55–81%) with a floor near zero, raising the possibility that some patients ranked most likely to respond fail for reasons not captured at baseline; this asymmetry requires confirmation. Within the single-variable model, raising the latent correlation from 0.5 to 0.7 would increase pCR in the top decile from about 68% to 84% and reduce it in the bottom decile from about 7% to 1%, while the middle 40% would remain near background. The weak separation of middle-ranked patients therefore reflects a moderate correlation acting where both outcomes are common, rather than a distinct class of uninformative patients.

Bulk RNA may miss differences in cell composition [65], protein activity [66], or metabolite availability [67]. Variation in delivered treatment and outcome ascertainment could also produce discordance. Baseline RNA can therefore help prioritize a subset of patients at the ends of the ranking. For patients repeatedly ranked in the middle, similar RNA profiles were associated with either outcome about equally often, suggesting that RNA alone provides too little information to distinguish those outcomes reliably. Improving prediction for these patients will likely require data that capture differences among patients with similar RNA profiles. Candidate measurements include protein abundance and phosphorylation, metabolite concentrations, the proportions of tumor and immune cells in a specimen, and clinical measures of disease burden. We therefore asked whether additional measurements available in the same patients could resolve some of this uncertainty. We tested molecular markers in pediatric AML and protein measurements in solid tumors, including whether they improved outcome prediction among patients with intermediate RNA scores.

### Additional molecular measurements in pediatric AML and solid tumors

In the pediatric AML trial AAML1031, we asked whether diagnostic markers could help identify which children with intermediate RNA scores would fail to achieve complete remission after the first course of treatment. In each of 50 test splits, we took the 119 children whose RNA scores fell in the middle 40% of the ranking. Each model then ranked those same children and selected the 12 at highest predicted risk. The first model used RNA and clinical variables. The second also used FLT3-ITD status and allelic ratio, NPM1 and CEBPA mutation status, and cytogenetic complexity.

Using RNA and clinical variables, the model identified an average of 2.22 children who failed to achieve remission among the 12 it selected. With diagnostic markers added, it identified 3.00 among the 12 selected. Thus, the markers identified 0.78 more children per 12 selected. Mean precision rose from 18.5% to 25.0% (split-level SDs, 11.1 and 10.4 percentage points), compared with a 16.4% nonremission rate among all 119 children. The marker model identified more nonremissions in 29 splits, the same number in 11 and fewer in 10. The mean gain of 6.5 percentage points varied across splits (paired SD, 13.3 points), and its conditional 95% interval included zero (−1.2 to +14.3 points). At the opposite end, among the 12 children selected as most likely to achieve remission, the proportion who did so rose from 86.2% to 92.2%.

Which markers contributed to identifying nonremission? Starting from the full model’s 25.0% precision, we removed one marker at a time. Removing NPM1 lowered precision to 20.2% (SD, 10.9 points), a difference of −4.8 percentage points (conditional 95% interval, −11.0 to +1.7). Removing CEBPA lowered precision to 20.8% (SD, 9.3 points), a difference of −4.2 points (−8.4 to −0.1). We also tested whether network information added to the full model improved selection. Precision was 22.0% with protein association features from STRING [52], 23.7% with predicted protein–metabolite association features from LIGMAP [53] and 23.8% with both (SDs, 10.5, 11.8 and 11.5 points, respectively). All three values were below 25.0%. For the AML comparisons, we calculated paired intervals from 5,000 patient resamples, keeping each patient’s test appearances together and the fitted rankings fixed. The intervals exclude uncertainty from refitting and are unadjusted for multiple comparisons. The result for CEBPA warrants independent testing.

In ovarian cancer, we compared RNA and protein measurements from the same patients across the full ranking. The CPTAC/TCGA analysis [66,68] included 69 patients with recorded carboplatin and paclitaxel treatment. The endpoint was platinum resistance, defined by progression or recurrence with a platinum-free interval of less than six months. Each model selected the three patients per test split it ranked most likely to have resistant disease. Of those selected, an average of 22.7% had resistant disease using RNA alone, 42.7% using protein alone and 28.0% using both, compared with 30.4% among all tested patients. Protein alone had the highest observed precision, although only three patients were selected per split. The Chowdhury cohort [61] addressed a different outcome, refractory disease. Among the four patients selected per split as most likely to have refractory disease, adding proteins to RNA reduced precision from 79.5% to 76.5%.

In I-SPY 2, we asked whether 139 protein and phosphoprotein measurements could distinguish breast cancer outcomes among patients with intermediate RNA scores. Both models began with the same group of about 98 patients per test split. After rounding the selection count within each treatment regimen, each model selected 15 patients most likely to achieve pathological complete response and 15 most likely to have residual disease. Among those selected for complete response, adding the protein measurements to RNA and clinical variables increased the proportion who achieved it from 44.3% to 48.0% (gain, 3.7 percentage points, conditional 95% interval, −5.0 to +12.5). Among those selected for residual disease, the proportion with residual disease changed from 74.3% to 74.0% (difference, −0.3 points, interval, −8.3 to +7.0). Both intervals included zero. When we ranked the entire cohort with paired measurements, adding proteins reduced precision for both complete response (68.8% to 64.2%) and residual disease (92.8% to 90.7%). Thus, the observed gain for complete response among intermediate-ranked patients remains uncertain.

## Discussion

Baseline RNA measurements identified subsets of patients with different observed outcomes across several clinical settings. Among men with Gleason 7 prostate cancer, the rankings distinguished groups enriched for an indolent course or for lethal or metastatic disease despite the same total Gleason score (Figure 1). In I-SPY 2, pretreatment RNA identified groups more likely to have residual disease or to achieve a pathological complete response on the regimen they received (Figure 4). In sepsis, enrichment transferred to an independent UK cohort; RNA identified one more death and two fewer survivors than age and sex alone, leaving its added prognostic value uncertain.. These findings can inform studies of drug choice. Determining which drug would give a particular patient a better outcome requires a direct comparison of alternative regimens.

The size of the selected group determines how many patients with the outcome can be identified. In I-SPY 2, selecting 10%, 20% or 30% of patients within each regimen as most likely to respond identified a mean of 25.0, 41.2 or 57.2 patients with pCR among 39, 71 or 105 selected per split (Figure 4). Expanding selection from 10% to 30% thus identified about 32 additional responders among 66 additional patients. Precision fell from 64.1% to 54.4% but remained above the 32.5% frequency among all patients tested. The choice of cutoff depends on how many additional patients with the outcome are identified and how many patients must be evaluated to find them.

For a new study, the endpoint and the number of patients to be selected should guide the choice of predictors. Training data from patients with the same disease, regimen and outcome definition can show whether RNA improves precision over routinely available clinical information at the intended end of the ranking. When clinical predictors perform as well, they offer a way to prioritize patients without an RNA assay. A reproducible training advantage for RNA justifies evaluating the assay for that specific decision. The model and cutoff should then be fixed and tested in an independent cohort. In our retrospective comparison, choosing from training folds improved on using clinical predictors throughout, but its mean precision was slightly below that of using RNA throughout.

The 39 public RNA datasets span 115 settings, with 13,794 sample records counted within their respective sources. Applying the same selection rule across diseases allows us to ask where baseline RNA adds information to available clinical predictors and where those predictors already perform as well or better. For each question, the number of eligible patients depended on which publicly downloadable cohorts we could identify with RNA measurements linked to the relevant outcome. Comparisons with clinical predictors also required those variables for the same patients. A larger expression dataset lacking follow-up for metastasis, for example, cannot establish prognosis in men with Gleason 7 disease. Repeated splits show how sensitive selection is to the partition, while the number of independent patients stays fixed [69]. More precise estimates for this endpoint will require additional patients with linked RNA and follow-up, through release of existing records or prospective enrollment.

Precision varied less across splits as the number of selected patients increased. Part of this stability follows directly from the denominator: one outcome changes precision by 20 points among five selected patients and by about 2.6 points among 39. In breast cancer expression data, the effect of training sample size on predictor accuracy depended on the difficulty of the classification task [22]. In our benchmark, larger training cohorts may also include more patients from less common clinical or molecular subgroups, making it easier to detect RNA signals that recur across a heterogeneous population. In drug–drug interaction prediction, Feng and colleagues likewise reported better performance on a larger interaction dataset [70]. The present comparison groups different endpoints and cohorts by the number selected at testing. To test the diversity hypothesis, one could vary training size and subgroup representation within the same study while evaluating every model on the same independent patients.

I-SPY 2 extends the evidence across regimens within a trial already represented in the benchmark. The UK sepsis test asks a different question: how much enrichment survives a change in population and assay platform? The primary UK result was smaller than in the Dutch internal tests, and the RNA advantage over age and sex was uncertain. Age and sex had the higher area under the curve, and a published 12-gene mortality score did not outperform the MARS-trained model. Admission APACHE II and SOFA scores [71,72] could not be linked to the external predictions. Testing against admission severity, and transferring the score without normalization to an entire test cohort, remain important for assessing clinical use. Other multicohort work has evaluated the transfer of gene-expression models for sepsis mortality [58].

The most immediate use of this approach is in prospective study design. A higher event frequency could make a monitoring or biomarker study more informative per participant enrolled. Eligibility restrictions also increase screening burden [73] and can exclude most eventual events. A fixed score and cutoff should therefore be evaluated in consecutive patients, against the clinical information available at the intended decision point. Calibration, missed events, and decision-curve net benefit would complement precision and coverage [12,56]. Whether selecting a patient for an alternative therapy improves outcome requires a prospective treatment comparison.

The added value of RNA depended on both the disease and the outcome targeted for selection. The gains for resistance in adult AML and for complete response in breast cancer identify specific uses for independent validation. In the infliximab cohort, clinical predictors had higher precision at both ends, providing little rationale for adding an RNA assay for this purpose. A possible clinical use is to flag patients whose pretreatment profiles suggest a low chance of response to a planned regimen. To prioritize an alternative for those patients, a physician would need an estimate of the difference in expected outcomes between the two regimens [13]. Randomized comparisons with pretreatment RNA, common endpoints and adequate subgroup representation could support that estimate. A subsequent trial could assess whether acting on it improves outcomes, accounting for toxicity and patient preferences.

These exploratory analyses suggest what the RNA ranking measures. It behaves as a general chemosensitivity state, dominated by immune activity and low ER/luminal expression, that transfers across regimens rather than identifying the best drug for a given tumor. Among patients ranked likely to respond, pCR depended mainly on the regimen received, and failures usually left substantial residual disease. A low score thus comes close to predicting residual disease, whereas a high score is necessary but not sufficient for pCR. Models intended to guide drug choice would need to estimate how this state interacts with each regimen, which randomized designs such as I-SPY 2 permit, and to add information about resistance that baseline expression does not capture, such as tumor genotype, clonal heterogeneity or early on-treatment response. These patterns are consistent with earlier analyses showing that most breast cancer outcome signatures share a proliferation axis [74] and that the informative processes differ by molecular subtype [75]. In breast cancer the ranking resolved into a few recognizable programs, whereas in Gleason 7 the leading expression axes were partly technical and the enrichment was partly confounded by period of diagnosis. Determining from training data, before prospective use, the conditions in which RNA prioritization is likely to succeed is the subject of ongoing work. The I-SPY 2 findings provide a specific hypothesis for a prospective breast cancer study. Before enrollment, we would fix the RNA assay and model, the clinical comparator, and the fraction selected within each regimen. Both models would score consecutive patients before neoadjuvant therapy, with scores blinded to treating clinicians. The primary comparison would be the proportion with residual disease at surgery among patients selected by each model at equal coverage. Pathological complete response in the opposite end of the ranking would be a secondary endpoint. If the enrichment persists, a randomized comparison of RNA-guided treatment decisions with usual care could test whether using the score improves patient outcomes.

The limits of RNA alone were clearest for patients repeatedly ranked in the middle. After balancing the outcomes, training patients with similar RNA profiles shared the middle patient’s outcome only 49–52% of the time. This concentration of information at the ends is why we report precision at a stated selection size rather than a single discrimination statistic. In I-SPY 2, outcome frequencies in the middle 40% of RNA ranks were close to background, whereas the outer deciles were strongly enriched. Whole-ranking summaries such as the area under the curve mix both regions and can rank predictors differently from their yield at either end, as in the GAinS sepsis cohort. In I-SPY 2, a single latent variable correlated about 0.5 with the RNA score accounted for this pattern without a separate class of determined patients, so improving the middle requires measurements that substantially raise that correlation. Reweighting the same transcripts by network relationships did not recover this information: adding STRING protein-association or LIGMAP protein–metabolite features [52,53] lowered precision among middle-ranked children in pediatric AML. This leaves an important question for future work. Which additional measurements can distinguish outcomes in these patients? A direct test would use paired pretreatment specimens and clinical data from patients receiving the same regimen. Within a middle group defined by a frozen RNA model, one could compare RNA plus clinical information with the same model augmented by measured protein abundance, phosphorylation, or metabolite concentrations and diversity. Measuring the metabolome in the same specimens would test whether chemical state distinguishes patients with similar transcriptional profiles.

Several limitations apply across the benchmark. Public cohorts differ in assay platform, specimen composition, treatment documentation, outcome definitions, and ascertainment. Source normalization can involve all participants. Small, selected groups can give unstable estimates, repeated splits reuse patients, and multiple endpoints share individuals. External transfer succeeded in some cohorts but could depend on reference scaling or population composition. Comparators were incomplete in several settings, including sepsis severity scores and contemporary prostate risk models. Commercial assays such as Decipher could not be reproduced on the public platforms, and the CCP and 12-gene comparisons used incomplete gene sets. The analysis is a retrospective survey of available datasets, with no systematic sampling frame for diseases. Breadth establishes applicability of the evaluation, while clinical validity must be established for each intended use.

At a stated selection fraction, baseline RNA identified groups with a higher frequency of the observed outcome and sometimes improved precision over available clinical predictors. In I-SPY 2, residual disease was more common than complete response in the full test group, and RNA improved precision over clinical predictors at both ends, including when MammaPrint class was added to the clinical model. Tumor subtype, treatment allocation and baseline risk remain relevant when interpreting these within-regimen rankings [21].

A prospective study could address both aims in the same patients. Pretreatment RNA, protein abundance, phosphorylation, acylation and metabolite measurements could be linked to a prespecified clinical outcome and longitudinal follow-up. Testing each assay against the RNA and clinical models at the same selection fraction would show whether it improves patient prioritization. Reproducible gains among patients with similar RNA profiles would identify molecular differences worth investigating.

## Data availability

The source data were downloaded from publicly available websites. Table 1 identifies the source datasets, and accession identifiers in the text identify the follow-up cohorts. Supplementary Data 1–6 provide the derived results for the analyses described below.

All analysis programs, including those for the MammaPrint, published-signature and source-level statistical analyses, are supplied at https://doi.org/10.5281/zenodo.24759739.

Supplementary Material contains Figure S1 and precision curves for all 115 settings. Matched clinical curves were available for 76 settings. Table 1 gives the dataset identifiers and study names. The I-SPY 2 follow-up used GSE194040 and GSE196093 [76]. GAinS used E-MTAB-4421 and E-MTAB-4451 [2].

Supplementary Data 1. Historical evaluations and their disposition.

Supplementary Data 2. Precision, uncertainty and coverage in representative settings.

Supplementary Data 3. Enrichment and clinical comparisons across 115 settings.

Supplementary Data 4. Outcomes at the nominal 10% selection fraction.

Supplementary Data 5. Paired precision differences by source and outcome.

Supplementary Data 6. Training-based choice between RNA and clinical predictors.

## Acknowledgments

This research was supported in part by grant GM-118039 from the National Institute of General Medical Sciences of the National Institutes of Health and by gifts from the Parker H. Petit AI-Driven Drug Discovery Initiative and the Ovarian Cancer Institute. We thank Jessica Forness for reviewing the manuscript and Bartosz Ilkowski for computational support.

## Author contributions

JS conceived the project, performed the computational analyses, analyzed the data and wrote the first draft of the manuscript. HZ, BS, BB and JS jointly analyzed the results and revised subsequent drafts. HZ, BS and BB provided critical insights and suggestions.

## References

1. Scicluna, B. P. et al. Classification of patients with sepsis according to blood genomic endotype: a prospective cohort study. The Lancet Respiratory Medicine 5, 816–826 (2017). doi: 10.1016/s2213-2600(17)30294-1.

2. Davenport, E. E. et al. Genomic landscape of the individual host response and outcomes in sepsis: a prospective cohort study. The Lancet Respiratory Medicine 4, 259–271 (2016). doi: 10.1016/s2213-2600(16)00046-1.

3. Stark, J. R. et al. Gleason score and lethal prostate cancer: does 3 + 4 = 4 + 3? Journal of Clinical Oncology 27, 3459–3464 (2009). doi: 10.1200/jco.2008.20.4669.

4. Sboner, A. et al. Molecular sampling of prostate cancer: a dilemma for predicting disease progression. BMC Medical Genomics 3, 8 (2010). doi: 10.1186/1755-8794-3-8.

5. van ’t Veer, L. J., et al. Gene expression profiling predicts clinical outcome of breast cancer. Nature 415, 530–536 (2002). doi: 10.1038/415530a.

6. Hatzis, C. et al. A genomic predictor of response and survival following taxane-anthracycline chemotherapy for invasive breast cancer. JAMA 305, 1873–1881 (2011). doi: 10.1001/jama.2011.593.

7. Shi, L. et al. The MicroArray Quality Control (MAQC)-II study of common practices for the development and validation of microarray-based predictive models. Nature Biotechnology 28, 827–838 (2010). doi: 10.1038/nbt.1665.

8. Hänzelmann, S., Castelo, R. & Guinney, J. GSVA: gene set variation analysis for microarray and RNA-seq data. BMC Bioinformatics 14, 7 (2013). doi: 10.1186/1471-2105-14-7.

9. Saito, T. & Rehmsmeier, M. The precision-recall plot is more informative than the ROC plot when evaluating binary classifiers on imbalanced datasets. PLoS ONE 10, e0118432 (2015). doi: 10.1371/journal.pone.0118432.

10. Ambroise, C. & McLachlan, G. J. Selection bias in gene extraction on the basis of microarray gene-expression data. Proceedings of the National Academy of Sciences of the United States of America 99, 6562–6566 (2002). doi: 10.1073/pnas.102102699.

11. Michiels, S., Koscielny, S. & Hill, C. Prediction of cancer outcome with microarrays: a multiple random validation strategy. The Lancet 365, 488–492 (2005). doi: 10.1016/s0140-6736(05)17866-0.

12. Riley, R. D. et al. Evaluation of clinical prediction models (part 2): how to undertake an external validation study. BMJ 384, e074820 (2024). doi: 10.1136/bmj-2023-074820.

13. Ballman, K. V. Biomarker: Predictive or Prognostic? Journal of Clinical Oncology 33, 3968–3971 (2015). doi: 10.1200/jco.2015.63.3651.

14. Tsuji, S. et al. Potential responders to FOLFOX therapy for colorectal cancer by Random Forests analysis. British Journal of Cancer 106, 126–132 (2012). doi: 10.1038/bjc.2011.505.

15. Edgar, R. Gene Expression Omnibus: NCBI gene expression and hybridization array data repository. Nucleic Acids Research 30, 207–210 (2002). doi: 10.1093/nar/30.1.207.

16. Athar, A. et al. ArrayExpress update – from bulk to single-cell expression data. Nucleic Acids Research 47, D711–D715 (2019). doi: 10.1093/nar/gky964.

17. Tryka, K. A. et al. NCBI’s Database of Genotypes and Phenotypes: dbGaP. Nucleic Acids Research 42, D975–D979 (2014). doi: 10.1093/nar/gkt1211.

18. Grossman, R. L. et al. Toward a Shared Vision for Cancer Genomic Data. New England Journal of Medicine 375, 1109–1112 (2016). doi: 10.1056/nejmp1607591.

19. Miyake, T. et al. GSTP1 expression predicts poor pathological complete response to neoadjuvant chemotherapy in ER-negative breast cancer. Cancer Science 103, 913–920 (2012). doi: 10.1111/j.1349-7006.2012.02231.x.

20. Horak, C. E. et al. Biomarker analysis of neoadjuvant doxorubicin/cyclophosphamide followed by ixabepilone or Paclitaxel in early-stage breast cancer. Clinical Cancer Research 19, 1587–1595 (2013). doi: 10.1158/1078-0432.ccr-12-1359.

21. Wolf, D. M. et al. Redefining breast cancer subtypes to guide treatment prioritization and maximize response: Predictive biomarkers across 10 cancer therapies. Cancer Cell 40, 609–623.e6 (2022). doi: 10.1016/j.ccell.2022.05.005.

22. Popovici, V. et al. Effect of training-sample size and classification difficulty on the accuracy of genomic predictors. Breast Cancer Research 12, R5 (2010). doi: 10.1186/bcr2468.

23. Tabchy, A. et al. Evaluation of a 30-gene paclitaxel, fluorouracil, doxorubicin, and cyclophosphamide chemotherapy response predictor in a multicenter randomized trial in breast cancer. Clinical Cancer Research 16, 5351–5361 (2010). doi: 10.1158/1078-0432.ccr-10-1265.

24. Prat, A. et al. Research-based PAM50 subtype predictor identifies higher responses and improved survival outcomes in HER2-positive breast cancer in the NOAH study. Clinical Cancer Research 20, 511–521 (2014). doi: 10.1158/1078-0432.ccr-13-0239.

25. Loibl, S. et al. Addition of the PARP inhibitor veliparib plus carboplatin or carboplatin alone to standard neoadjuvant chemotherapy in triple-negative breast cancer (BrighTNess): a randomised, phase 3 trial. The Lancet. Oncology 19, 497–509 (2018). doi: 10.1016/s1470-2045(18)30111-6.

26. Staaf, J. et al. RNA sequencing-based single sample predictors of molecular subtype and risk of recurrence for clinical assessment of early-stage breast cancer. NPJ breast cancer 8, 94 (2022). doi: 10.1038/s41523-022-00465-3.

27. Cancer Genome Atlas Research Network Integrated genomic analyses of ovarian carcinoma. Nature 474, 609–615 (2011). doi: 10.1038/nature10166.

28. Bonome, T. et al. A gene signature predicting for survival in suboptimally debulked patients with ovarian cancer. Cancer Research 68, 5478–5486 (2008). doi: 10.1158/0008-5472.can-07-6595.

29. Tothill, R. W. et al. Novel molecular subtypes of serous and endometrioid ovarian cancer linked to clinical outcome. Clinical Cancer Research 14, 5198–5208 (2008). doi: 10.1158/1078-0432.ccr-08-0196.

30. Kommoss, S. et al. Bevacizumab May Differentially Improve Ovarian Cancer Outcome in Patients with Proliferative and Mesenchymal Molecular Subtypes. Clinical Cancer Research 23, 3794–3801 (2017). doi: 10.1158/1078-0432.ccr-16-2196.

31. Yoshihara, K. et al. High-risk ovarian cancer based on 126-gene expression signature is uniquely characterized by downregulation of antigen presentation pathway. Clinical Cancer Research 18, 1374–1385 (2012). doi: 10.1158/1078-0432.ccr-11-2725.

32. Koti, M. et al. Identification of the IGF1/PI3K/NF κB/ERK gene signalling networks associated with chemotherapy resistance and treatment response in high-grade serous epithelial ovarian cancer. BMC cancer 13, 549 (2013). doi: 10.1186/1471-2407-13-549.

33. Lisowska, K. M. et al. Gene expression analysis in ovarian cancer - faults and hints from DNA microarray study. Frontiers in Oncology 4, 6 (2014). doi: 10.3389/fonc.2014.00006.

34. Ferriss, J. S. et al. Multi-gene expression predictors of single drug responses to adjuvant chemotherapy in ovarian carcinoma: predicting platinum resistance. PLoS ONE 7, e30550 (2012). doi: 10.1371/journal.pone.0030550.

35. In ’t Veld, S. G. J. G., et al. Detection and localization of early- and late-stage cancers using platelet RNA. Cancer Cell 40, 999–1009.e6 (2022). doi: 10.1016/j.ccell.2022.08.006.

36. Pastuszak, K. et al. imPlatelet classifier: image-converted RNA biomarker profiles enable blood-based cancer diagnostics. Molecular Oncology 15, 2688–2701 (2021). doi: 10.1002/1878-0261.13014.

37. Mariathasan, S. et al. TGFβ attenuates tumour response to PD-L1 blockade by contributing to exclusion of T cells. Nature 554, 544–548 (2018). doi: 10.1038/nature25501.

38. Braun, D. A. et al. Interplay of somatic alterations and immune infiltration modulates response to PD-1 blockade in advanced clear cell renal cell carcinoma. Nature Medicine 26, 909–918 (2020). doi: 10.1038/s41591-020-0839-y.

39. Motzer, R. J. et al. Avelumab plus axitinib versus sunitinib in advanced renal cell carcinoma: biomarker analysis of the phase 3 JAVELIN Renal 101 trial. Nature Medicine 26, 1733–1741 (2020). doi: 10.1038/s41591-020-1044-8.

40. Liu, D. et al. Integrative molecular and clinical modeling of clinical outcomes to PD1 blockade in patients with metastatic melanoma. Nature Medicine 25, 1916–1927 (2019). doi: 10.1038/s41591-019-0654-5.

41. Visco, C. et al. Comprehensive gene expression profiling and immunohistochemical studies support application of immunophenotypic algorithm for molecular subtype classification in diffuse large B-cell lymphoma: a report from the International DLBCL Rituximab-CHOP Consortium Program Study. Leukemia 26, 2103–2113 (2012). doi: 10.1038/leu.2012.83.

42. Aplenc, R. et al. Bortezomib with standard chemotherapy for children with acute myeloid leukemia does not improve treatment outcomes: a report from the Children’s Oncology Group. Haematologica 105, 1879–1886 (2020). doi: 10.3324/haematol.2019.220962.

43. Gamis, A. S. et al. Gemtuzumab ozogamicin in children and adolescents with de novo acute myeloid leukemia improves event-free survival by reducing relapse risk: results from the randomized phase III Children’s Oncology Group trial AAML0531. Journal of Clinical Oncology 32, 3021–3032 (2014). doi: 10.1200/jco.2014.55.3628.

44. Herold, T. et al. A 29-gene and cytogenetic score for the prediction of resistance to induction treatment in acute myeloid leukemia. Haematologica 103, 456–465 (2018). doi: 10.3324/haematol.2017.178442.

45. Bhojwani, D. et al. Gene expression signatures predictive of early response and outcome in high-risk childhood acute lymphoblastic leukemia: A Children’s Oncology Group Study [corrected]. Journal of Clinical Oncology 26, 4376–4384 (2008). doi: 10.1200/jco.2007.14.4519.

46. Sinnaeve, P. R. et al. Gene Expression Patterns in Peripheral Blood Correlate with the Extent of Coronary Artery Disease. PLoS ONE 4, e7037 (2009). doi: 10.1371/journal.pone.0007037.

47. Nakamura, S. et al. Identification of baseline gene expression signatures predicting therapeutic responses to three biologic agents in rheumatoid arthritis: a retrospective observational study. Arthritis Research & Therapy 18, 159 (2016). doi: 10.1186/s13075-016-1052-8.

48. Kugathasan, S. et al. Prediction of complicated disease course for children newly diagnosed with Crohn’s disease: a multicentre inception cohort study. The Lancet 389, 1710–1718 (2017). doi: 10.1016/s0140-6736(17)30317-3.

49. Haberman, Y. et al. Ulcerative colitis mucosal transcriptomes reveal mitochondriopathy and personalized mechanisms underlying disease severity and treatment response. Nature Communications 10, 38 (2019). doi: 10.1038/s41467-018-07841-3.

50. Pavlidis, P. et al. Interleukin-22 regulates neutrophil recruitment in ulcerative colitis and is associated with resistance to ustekinumab therapy. Nature Communications 13, 5820 (2022). doi: 10.1038/s41467-022-33331-8.

51. Hoerl, A. E. & Kennard, R. W. Ridge Regression: Biased Estimation for Nonorthogonal Problems. Technometrics 12, 55–67 (1970). doi: 10.1080/00401706.1970.10488634.

52. Szklarczyk, D. et al. The STRING database in 2023: protein-protein association networks and functional enrichment analyses for any sequenced genome of interest. Nucleic Acids Research 51, D638–D646 (2023). doi: 10.1093/nar/gkac1000.

53. Skolnick, J., Srinivasan, B., Skolnick, S., Edelman, B. & Zhou, H. Entabolons: How Metabolites Modify the Biochemical Function of Proteins and Cause the Correlated Behavior of Proteins in Pathways. Journal of Chemical Information and Modeling 65, 5785–5800 (2025). doi: 10.1021/acs.jcim.5c00462.

54. Cuzick, J. et al. Prognostic value of an RNA expression signature derived from cell cycle proliferation genes in patients with prostate cancer: a retrospective study. The Lancet Oncology 12, 245–255 (2011). doi: 10.1016/s1470-2045(10)70295-3.

55. Wilcoxon, F. Individual comparisons by ranking methods. Biometrics Bulletin 1, 80–83 (1945). doi: 10.2307/3001968.

56. Vickers, A. J. & Elkin, E. B. Decision curve analysis: a novel method for evaluating prediction models. Medical Decision Making 26, 565–574 (2006). doi: 10.1177/0272989x06295361.

57. Wilson, E. B. Probable Inference, the Law of Succession, and Statistical Inference. Journal of the American Statistical Association 22, 209–212 (1927). doi: 10.1080/01621459.1927.10502953.

58. Sweeney, T. E. et al. A community approach to mortality prediction in sepsis via gene expression analysis. Nature Communications 9, 694 (2018). doi: 10.1038/s41467-018-03078-2.

59. Parker, J. S. et al. Supervised risk predictor of breast cancer based on intrinsic subtypes. Journal of Clinical Oncology 27, 1160–1167 (2009). doi: 10.1200/jco.2008.18.1370.

60. Drost, F. J. H. et al. Predicting Biopsy Outcomes During Active Surveillance for Prostate Cancer: External Validation of the Canary Prostate Active Surveillance Study Risk Calculators in Five Large Active Surveillance Cohorts. European Urology 76, 693–702 (2019). doi: 10.1016/j.eururo.2019.07.041.

61. Chowdhury, S. et al. Proteogenomic analysis of chemo-refractory high-grade serous ovarian cancer. Cell 186, 3476–3498.e35 (2023). doi: 10.1016/j.cell.2023.07.004.

62. Folkersen, L. et al. Prediction of ischemic events on the basis of transcriptomic and genomic profiling in patients undergoing carotid endarterectomy. Molecular Medicine 18, 669–675 (2012). doi: 10.2119/molmed.2011.00479.

63. Hoang, L. T. et al. Global gene expression profiling identifies new therapeutic targets in acute Kawasaki disease. Genome Medicine 6, 541 (2014). doi: 10.1186/s13073-014-0102-6.

64. Taylor, H. C. & Russell, J. T. The relationship of validity coefficients to the practical effectiveness of tests in selection: discussion and tables. Journal of Applied Psychology 23, 565–578 (1939). doi: 10.1037/h0057079.

65. Newman, A. M. et al. Robust enumeration of cell subsets from tissue expression profiles. Nature Methods 12, 453–457 (2015). doi: 10.1038/nmeth.3337.

66. Zhang, H. et al. Integrated Proteogenomic Characterization of Human High-Grade Serous Ovarian Cancer. Cell 166, 755–765 (2016). doi: 10.1016/j.cell.2016.05.069.

67. Li, H., Barbour, J. A., Zhu, X. & Wong, J. W. H. Gene expression is a poor predictor of steady-state metabolite abundance in cancer cells. FASEB journal : official publication of the Federation of American Societies for Experimental Biology 36, e22296 (2022). doi: 10.1096/fj.202101921rr.

68. Yu, K. H. et al. Predicting Ovarian Cancer Patients’ Clinical Response to Platinum-Based Chemotherapy by Their Tumor Proteomic Signatures. Journal of Proteome Research 15, 2455–2465 (2016). doi: 10.1021/acs.jproteome.5b01129.

69. Varoquaux, G. Cross-validation failure: Small sample sizes lead to large error bars. NeuroImage 180, 68–77 (2018). doi: 10.1016/j.neuroimage.2017.06.061.

70. Feng, Y. H., Zhang, S. W. & Shi, J. Y. DPDDI: a deep predictor for drug-drug interactions. BMC Bioinformatics 21, 419 (2020). doi: 10.1186/s12859-020-03724-x.

71. Knaus, W. A., Draper, E. A., Wagner, D. P. & Zimmerman, J. E. APACHE II: a severity of disease classification system. Critical Care Medicine 13, 818–829 (1985). doi: 10.1097/00003246-198510000-00009.

72. Vincent, J. L. et al. The SOFA (Sepsis-related Organ Failure Assessment) score to describe organ dysfunction/failure. On behalf of the Working Group on Sepsis-Related Problems of the European Society of Intensive Care Medicine. Intensive Care Medicine 22, 707–710 (1996). doi: 10.1007/bf01709751.

73. Maitournam, A. & Simon, R. On the efficiency of targeted clinical trials. Statistics in Medicine 24, 329–339 (2005). doi: 10.1002/sim.1975.

74. Venet, D., Dumont, J. E. & Detours, V. Most random gene expression signatures are significantly associated with breast cancer outcome. PLoS Computational Biology 7, e1002240 (2011). doi: 10.1371/journal.pcbi.1002240.

75. Desmedt, C. et al. Biological processes associated with breast cancer clinical outcome depend on the molecular subtypes. Clinical Cancer Research 14, 5158–5165 (2008). doi: 10.1158/1078-0432.ccr-07-4756.

76. Gallagher, R. I. et al. Protein signaling and drug target activation signatures to guide therapy prioritization: Therapeutic resistance and sensitivity in the I-SPY 2 Trial. Cell Reports Medicine 4, 101312 (2023). doi: 10.1016/j.xcrm.2023.101312.

