## Supplementary material for "Prioritizing patients by baseline gene expression across diseases: Promise and limitations": Supplementary Figures.pdf

#### Figures in this document


Pages 2–6 Figure S1. Gain over the outcome frequency among all tested patients.

Pages 7–35 Precision curves for RNA and available clinical predictors.


#### Supplementary data files

##### Historical evaluations and their disposition

Supplementary Data 1.tsv

Historical evaluations, including disputed labels and revised outcomes.

##### Precision, uncertainty and coverage in representative settings

Supplementary Data 2.tsv

Precision, uncertainty, coverage and the fraction of events captured.

##### Enrichment and clinical comparisons across 115 settings

Supplementary Data 3.tsv

RNA enrichment at both ranking ends and available clinical comparators.

##### Outcomes at the nominal 10% selection fraction

Supplementary Data 4.tsv

Selected counts and outcome frequencies for all 115 settings.

##### Paired precision differences by source and outcome

Supplementary Data 5.tsv

Paired differences among RNA, clinical and combined models.

##### Training-based choice between RNA and clinical predictors

Supplementary Data 6.tsv

Model choice frequencies and held-out precision across treatment settings.

### Figure S1. Outcome enrichment at nominal 10% selection

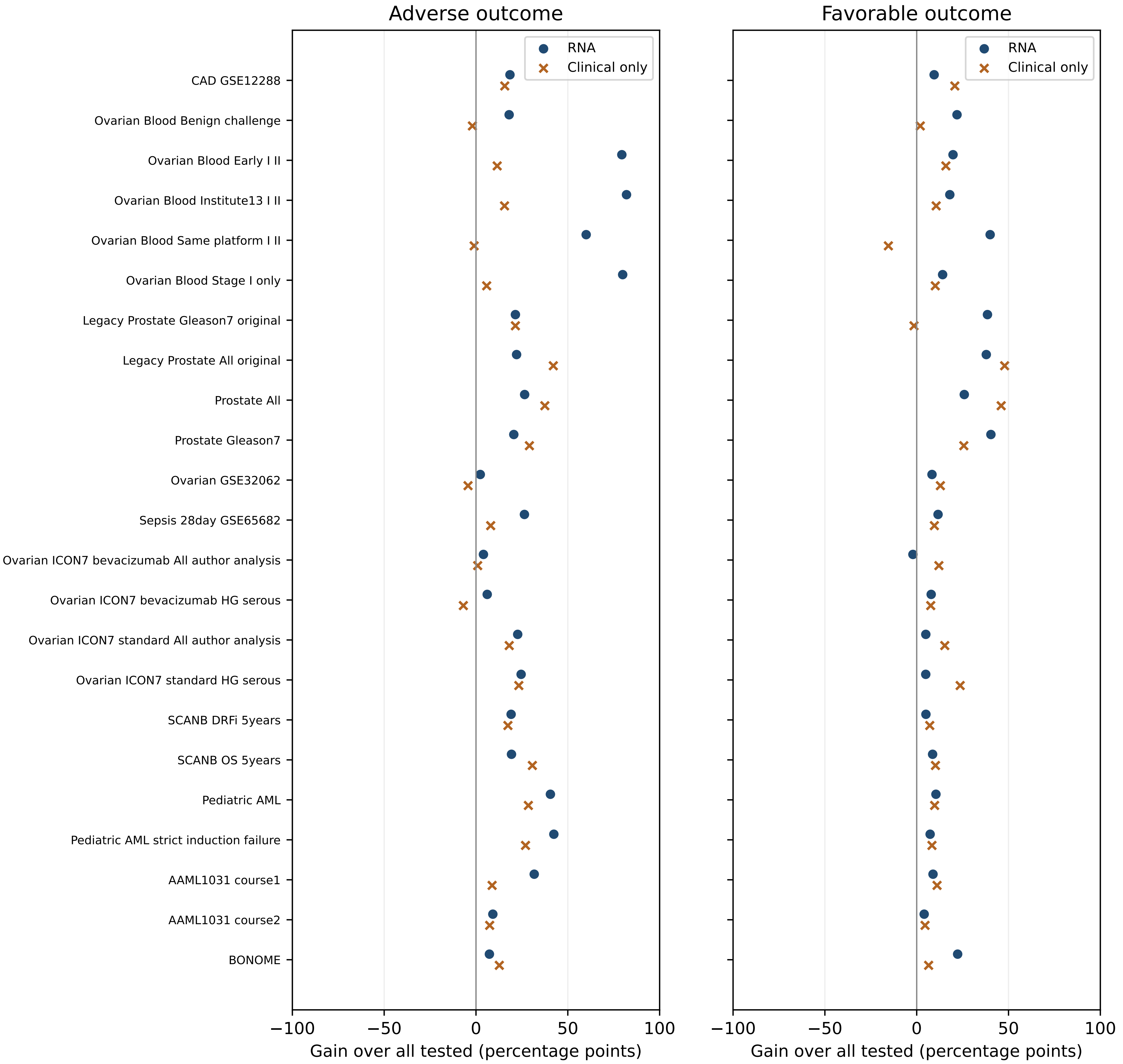



Missing clinical symbols indicate an unavailable matched predictor. Table S3 gives both models for each evaluable setting.

Figure S1. Outcome enrichment at nominal 10% selection

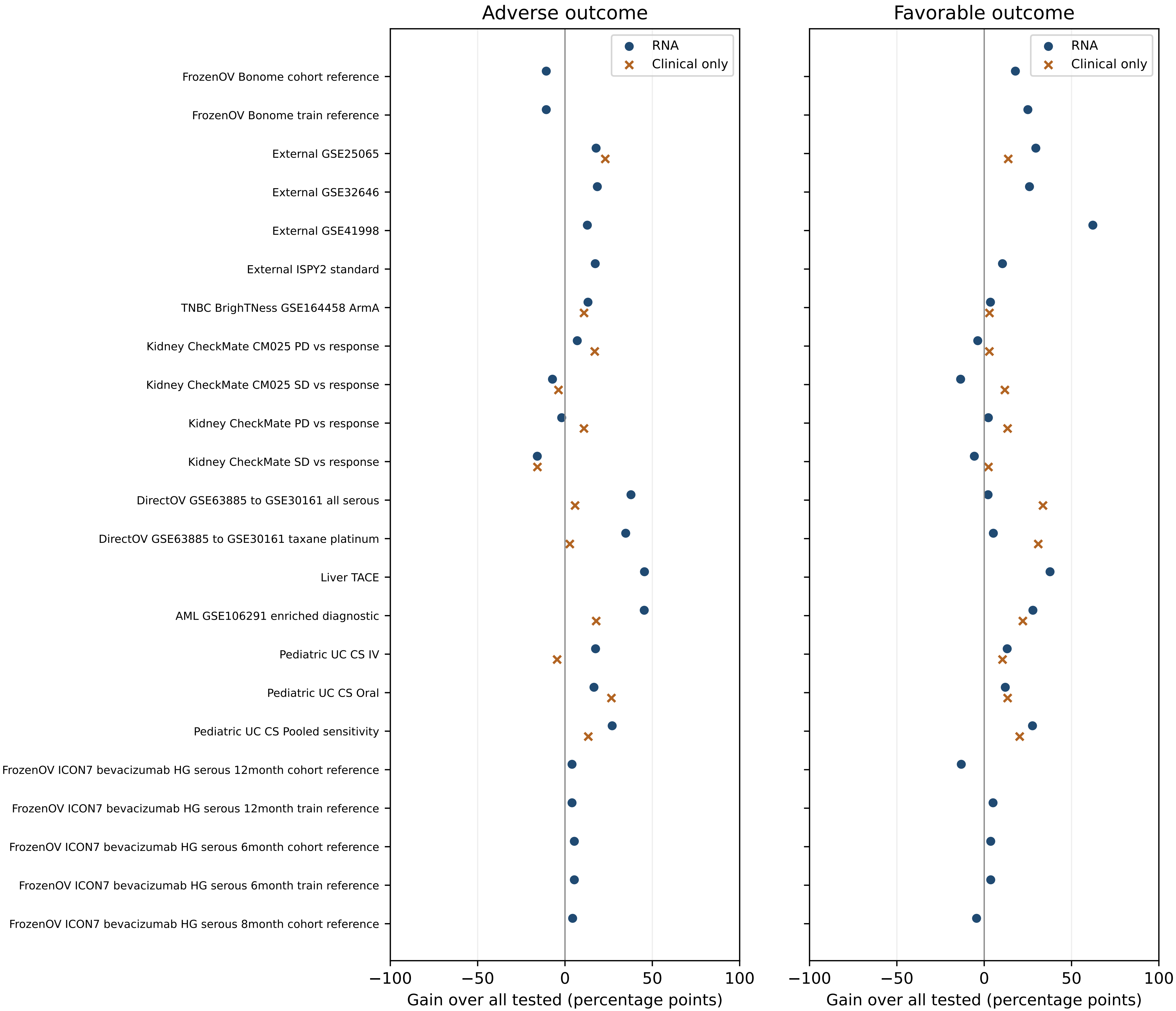


Missing clinical symbols indicate an unavailable matched predictor. Table S3 gives both models for each evaluable setting.

Figure S1. Outcome enrichment at nominal 10% selection

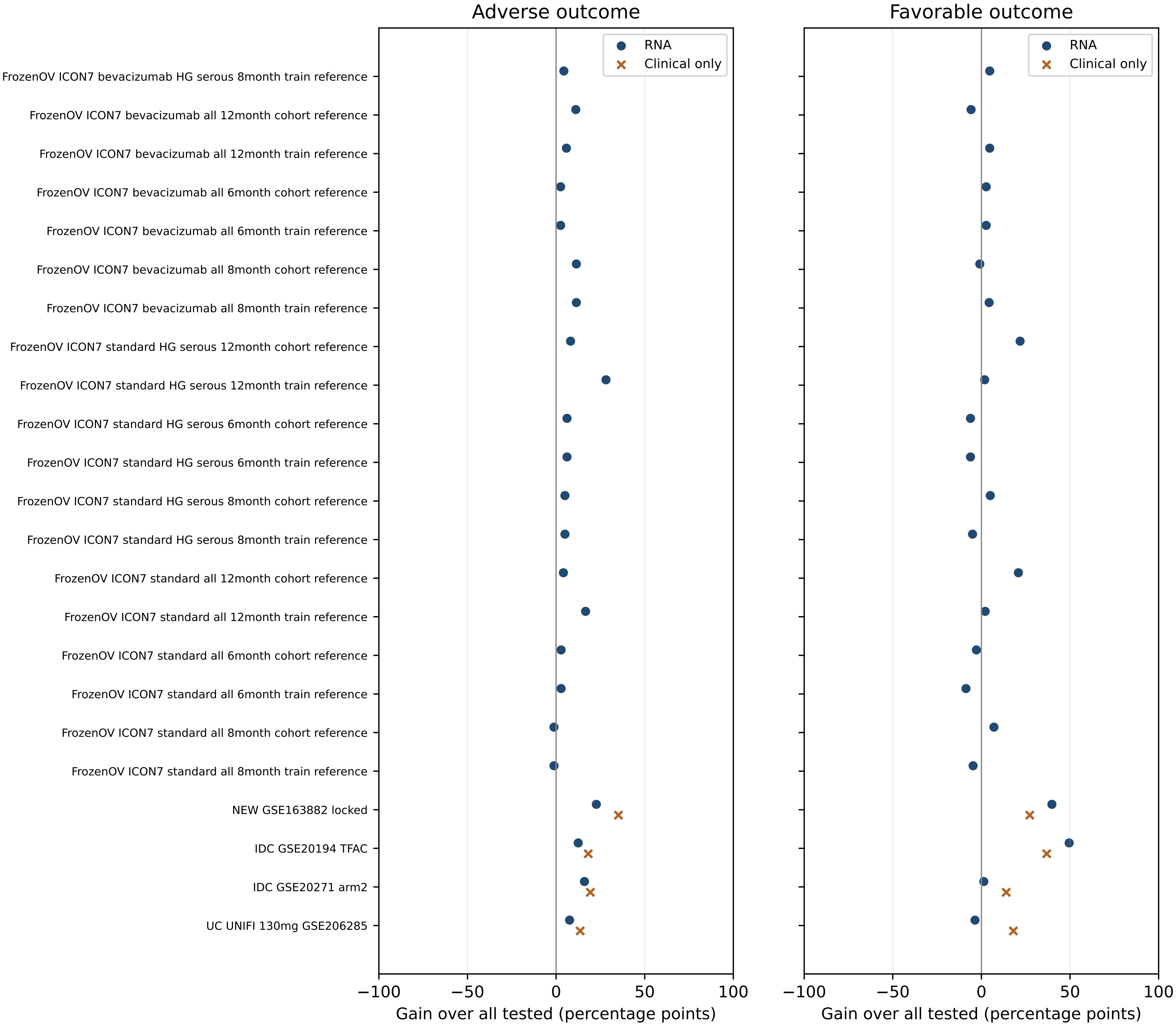



Missing clinical symbols indicate an unavailable matched predictor. Table S3 gives both models for each evaluable setting.

### Figure S1. Outcome enrichment at nominal 10% selection

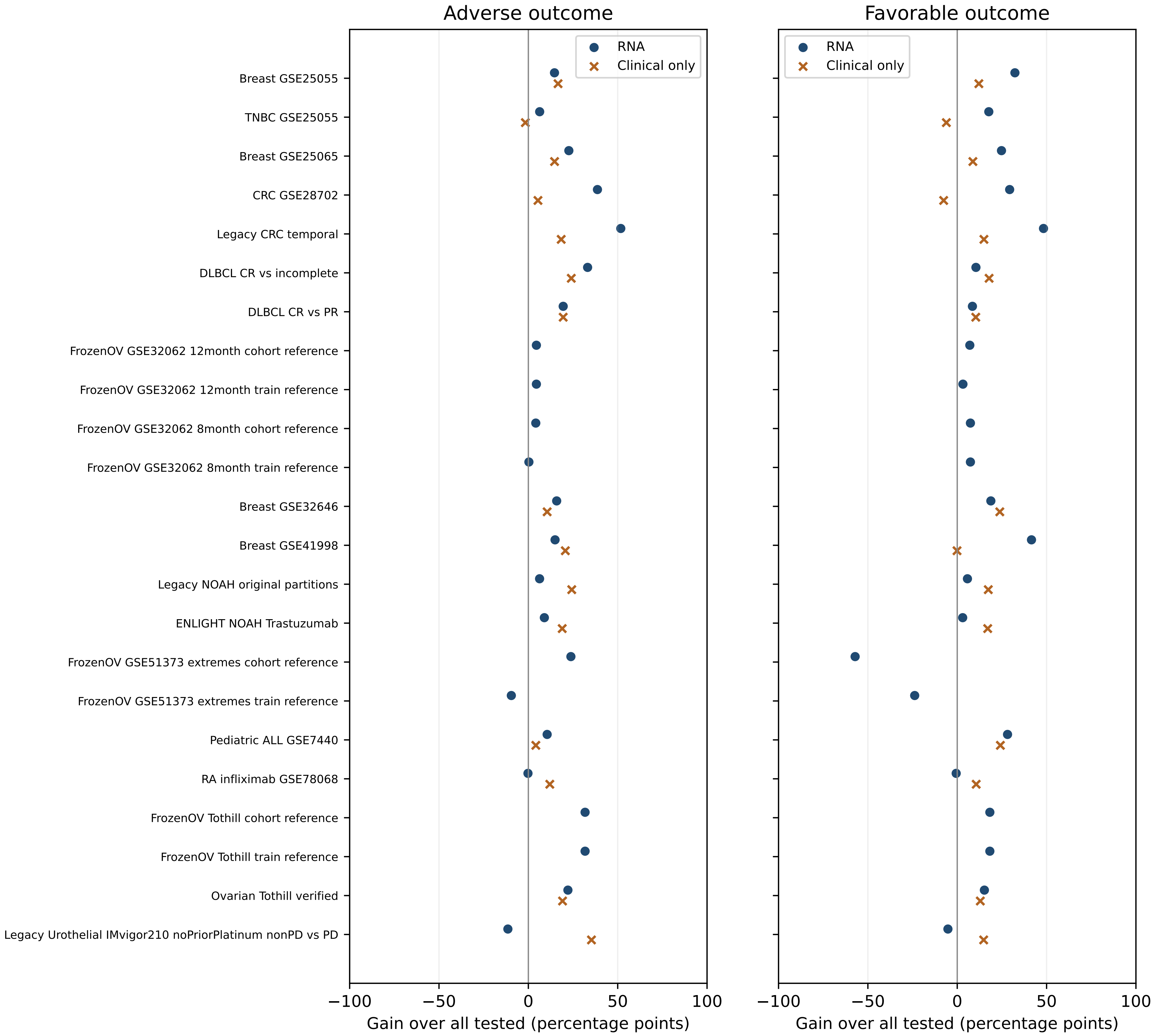



Missing clinical symbols indicate an unavailable matched predictor. Table S3 gives both models for each evaluable setting.

Figure S1. Outcome enrichment at nominal 10% selection

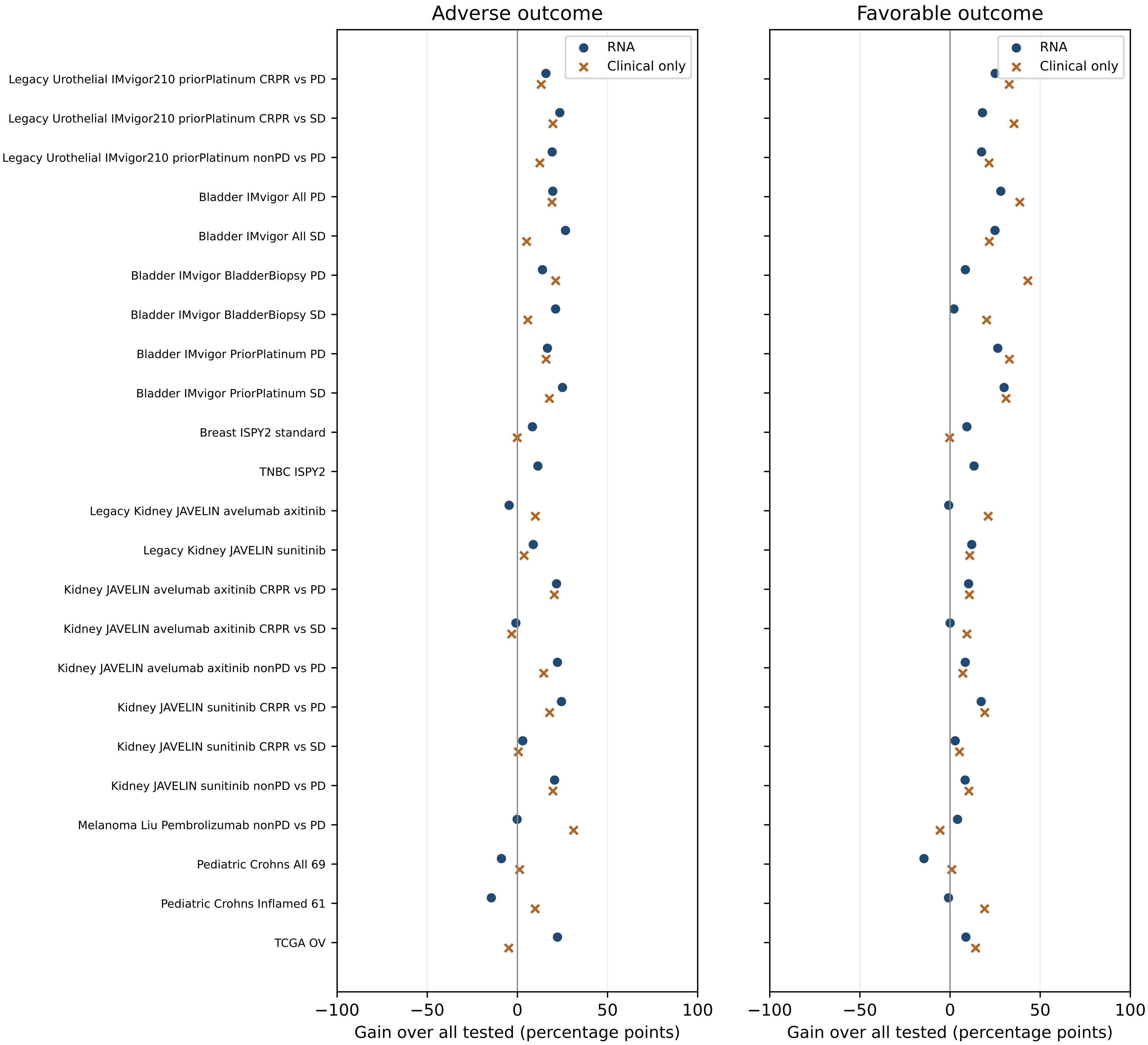



Missing clinical symbols indicate an unavailable matched predictor. Table S3 gives both models for each evaluable setting.

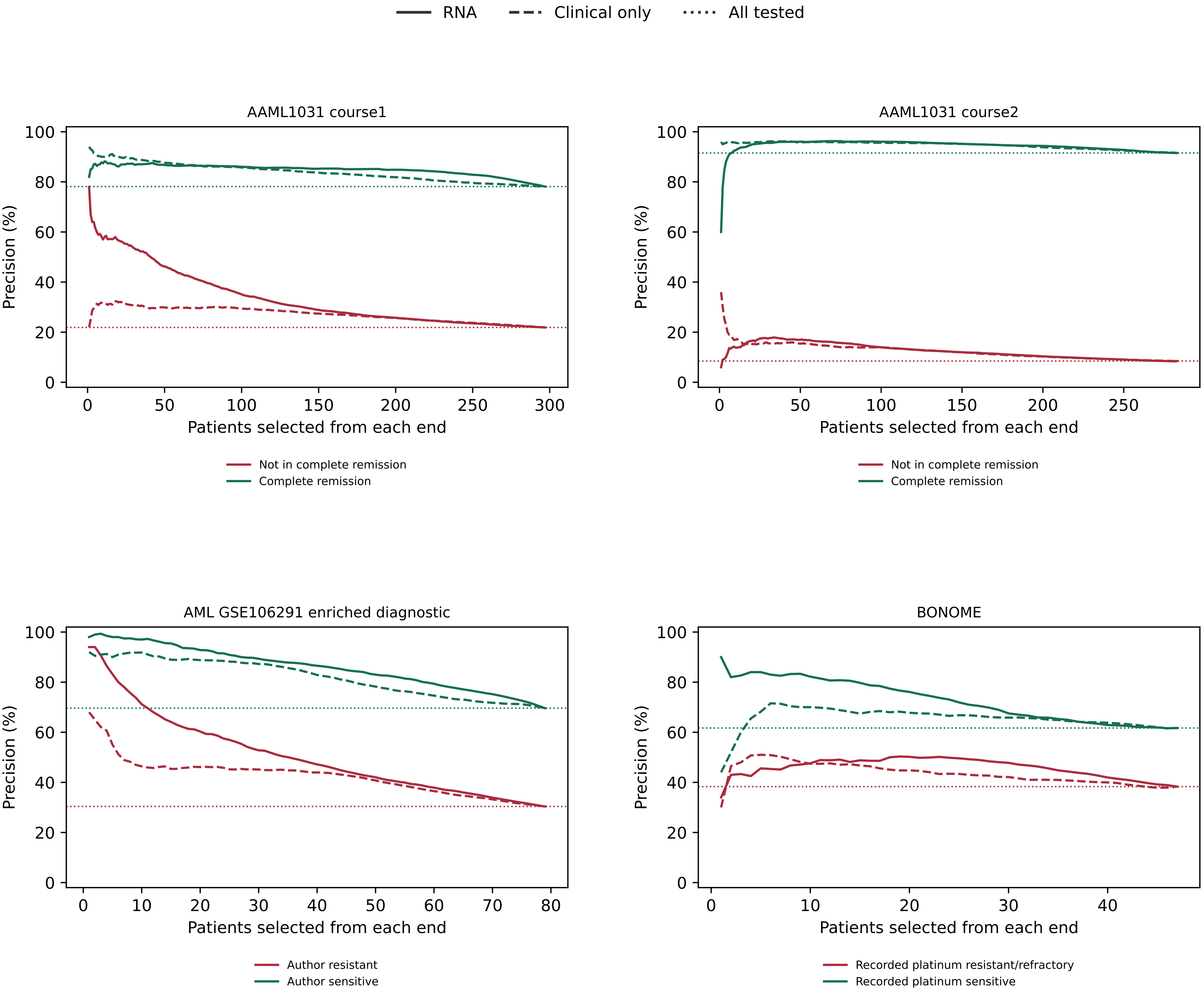

RNA
Clinical only
All tested
AAML1031 course1
Precision (%)
0 20 40 60 80 100
0 50 100 150 200 250 300
Patients selected from each end
Not in complete remission
Complete remission
AAML1031 course2
Precision (%)
0 20 40 60 80 100
0 50 100 150 200 250
Patients selected from each end
Not in complete remission
Complete remission
AML GSE106291 enriched diagnostic
Precision (%)
0 20 40 60 80 100
0 10 20 30 40 50 60 70 80
Patients selected from each end
Author resistant
Author sensitive
BONOME
Precision (%)
0 20 40 60 80 100
0 10 20 30 40
Patients selected from each end
Recorded platinum resistant/refractory
Recorded platinum sensitive

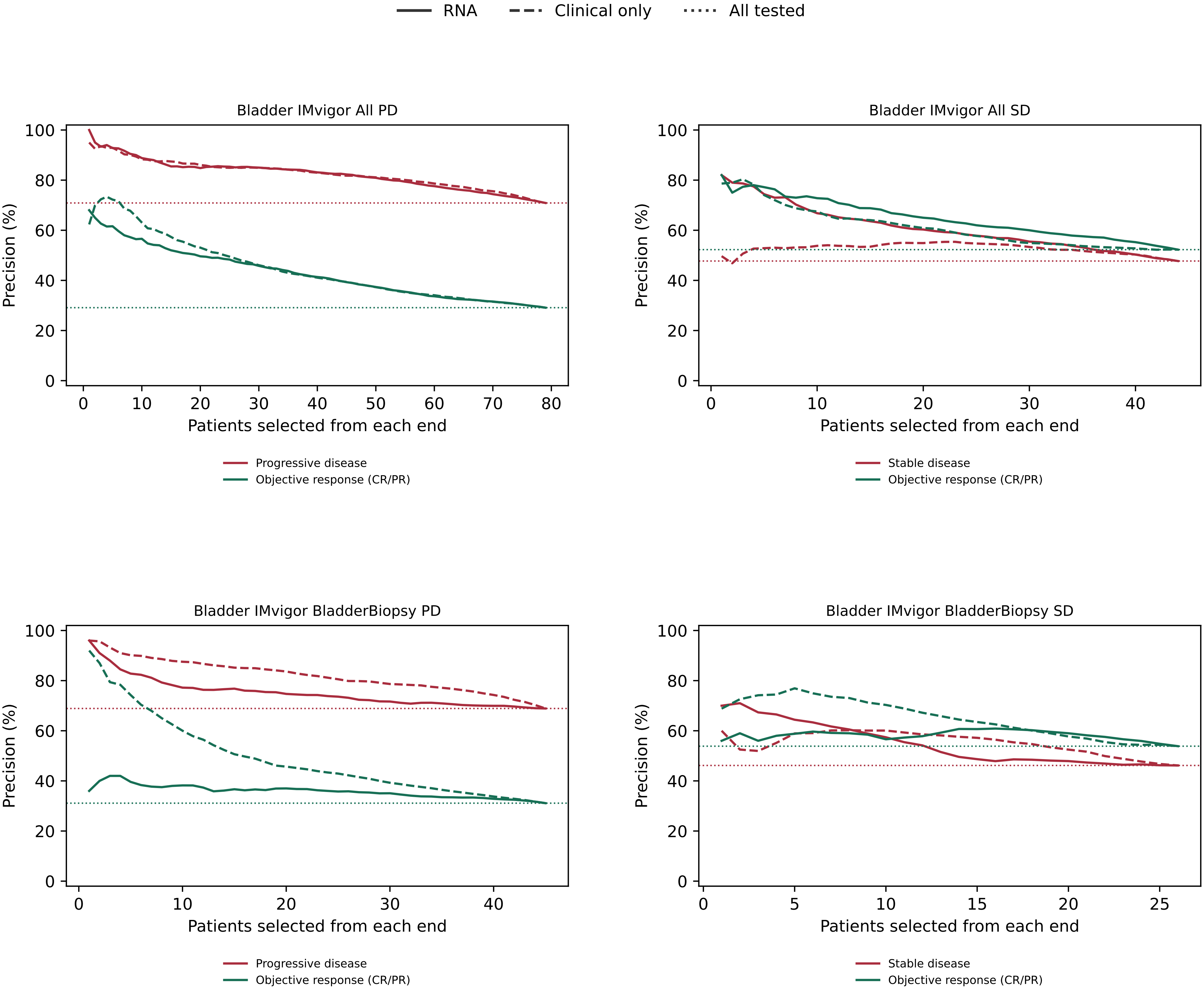

RNA
Clinical only
All tested
Bladder IMvigor All PD
Precision (%)
100
80
60
40
20
0
0 10 20 30 40 50 60 70 80
Patients selected from each end
Progressive disease
Objective response (CR/PR)
Bladder IMvigor All SD
Precision (%)
100
80
60
40
20
0
0 10 20 30 40
Patients selected from each end
Stable disease
Objective response (CR/PR)
Bladder IMvigor BladderBiopsy PD
Precision (%)
100
80
60
40
20
0
0 10 20 30 40
Patients selected from each end
Progressive disease
Objective response (CR/PR)
Bladder IMvigor BladderBiopsy SD
Precision (%)
100
80
60
40
20
0
0 5 10 15 20 25
Patients selected from each end
Stable disease
Objective response (CR/PR)

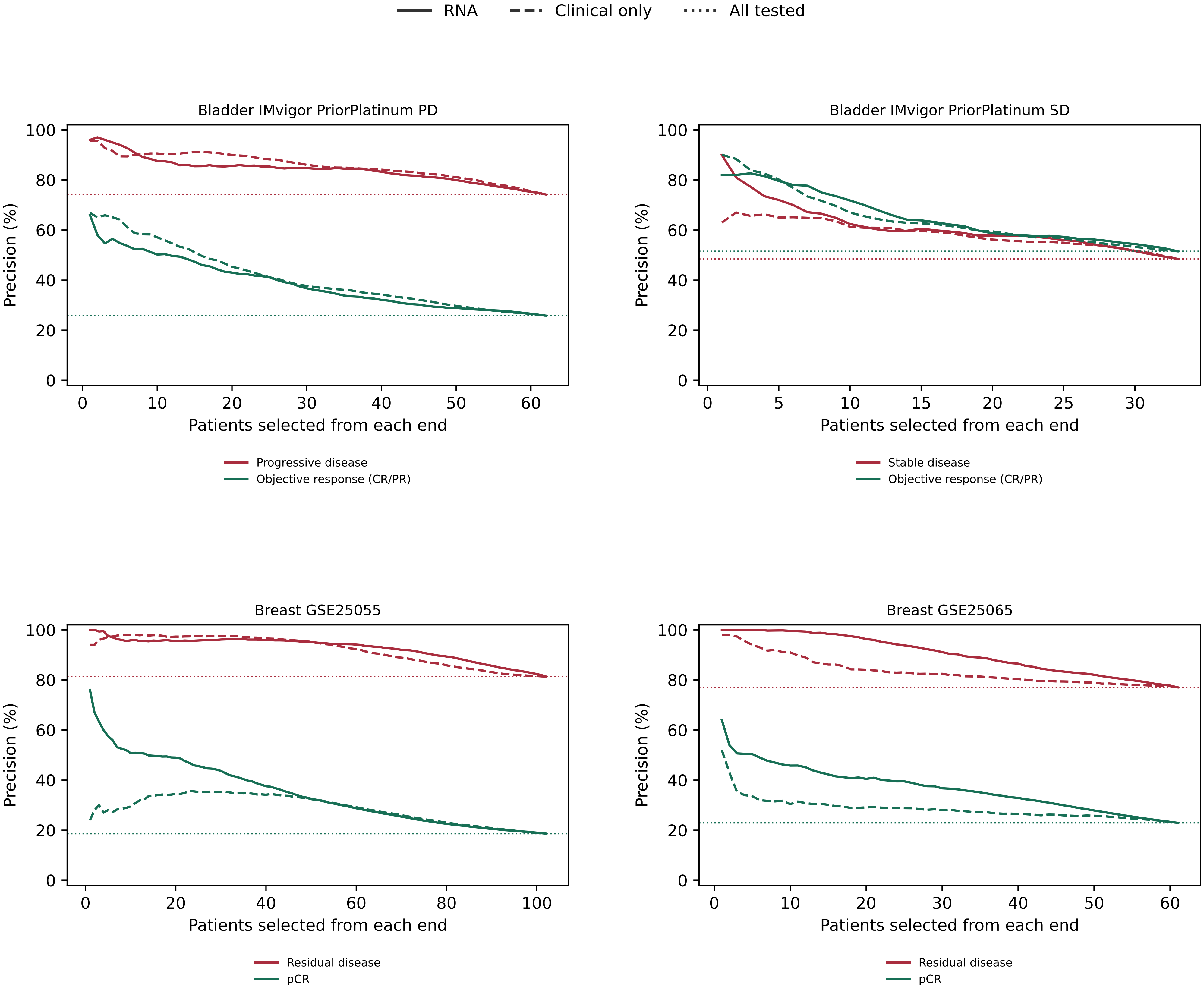

RNA
Clinical only
All tested
Bladder IMvigor PriorPlatinum PD
Precision (%)
100
80
60
40
20
0
0 10 20 30 40 50 60
Patients selected from each end
Progressive disease
Objective response (CR/PR)
Bladder IMvigor PriorPlatinum SD
Precision (%)
100
80
60
40
20
0
0 5 10 15 20 25 30
Patients selected from each end
Stable disease
Objective response (CR/PR)
Breast GSE25055
Precision (%)
100
80
60
40
20
0
0 20 40 60 80 100
Patients selected from each end
Residual disease
pCR
Breast GSE25065
Precision (%)
100
80
60
40
20
0
0 10 20 30 40 50 60
Patients selected from each end
Residual disease
pCR

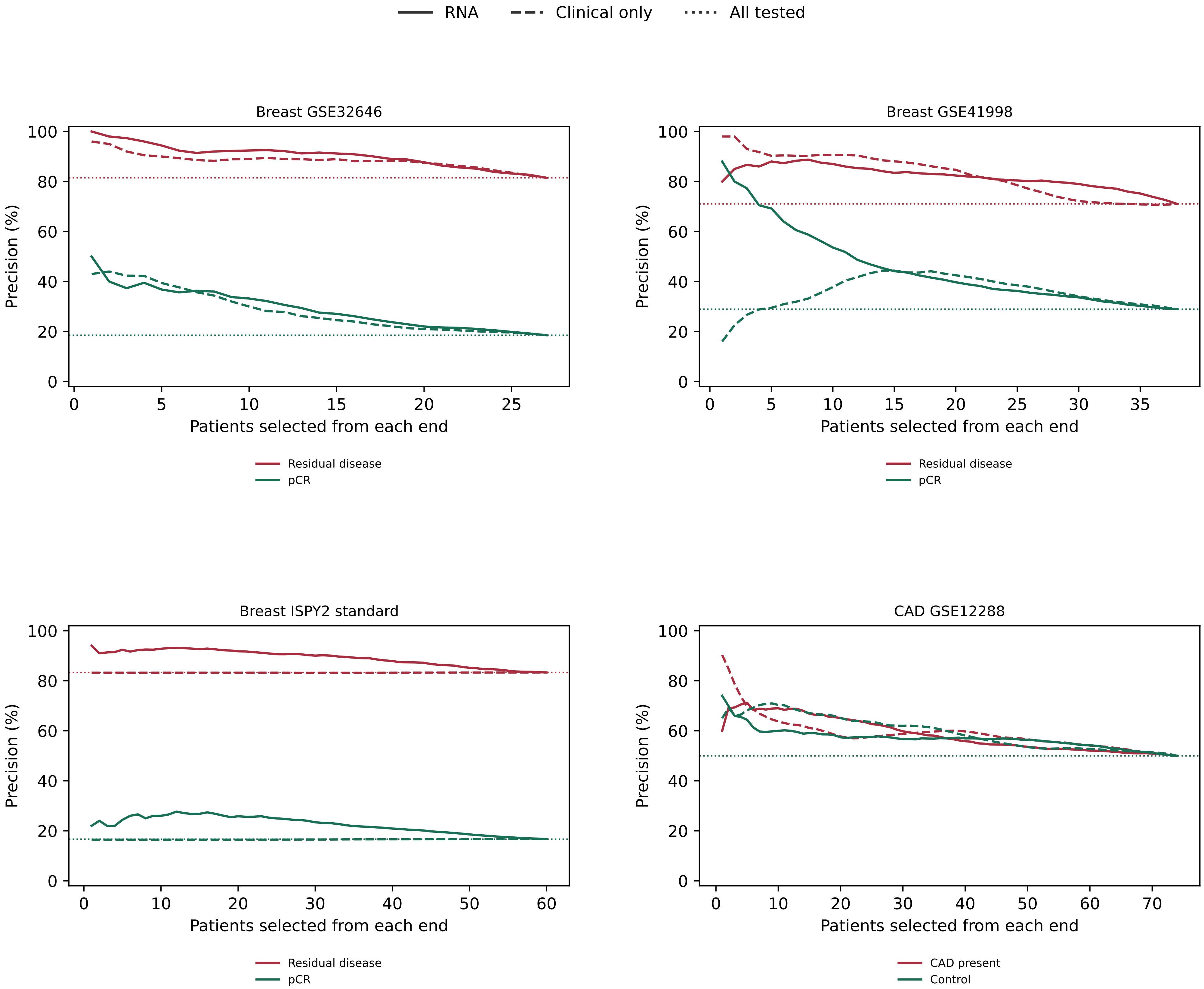

RNA
Clinical only
All tested
Breast GSE32646
Precision (%)
0 20 40 60 80 100
0 5 10 15 20 25
Patients selected from each end
Residual disease
pCR
Breast GSE41998
Precision (%)
0 20 40 60 80 100
0 5 10 15 20 25 30 35
Patients selected from each end
Residual disease
pCR
Breast ISPY2 standard
Precision (%)
0 20 40 60 80 100
0 10 20 30 40 50 60
Patients selected from each end
Residual disease
pCR
CAD GSE12288
Precision (%)
0 20 40 60 80 100
0 10 20 30 40 50 60 70
Patients selected from each end
CAD present
Control

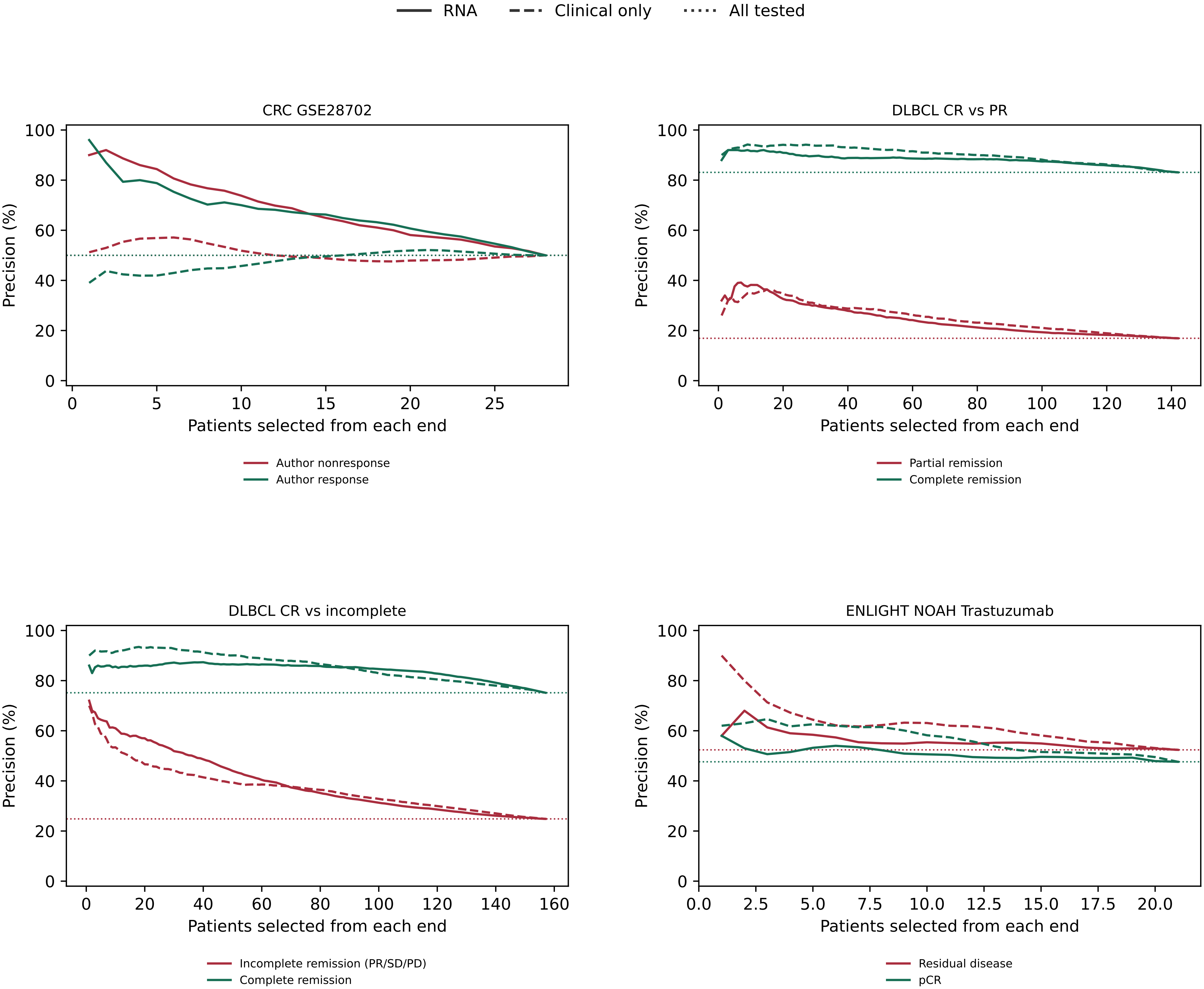


RNA
Clinical only
All tested
CRC GSE28702
Precision (%)
0 20 40 60 80 100
0 5 10 15 20 25
Patients selected from each end
Author nonresponse
Author response
DLBCL CR vs PR
Precision (%)
0 20 40 60 80 100
0 20 40 60 80 100 120 140
Patients selected from each end
Partial remission
Complete remission
DLBCL CR vs incomplete
Precision (%)
0 20 40 60 80 100
0 20 40 60 80 100 120 140 160
Patients selected from each end
Incomplete remission (PR/SD/PD)
Complete remission
ENLIGHT NOAH Trastuzumab
Precision (%)
0 20 40 60 80 100
0.0 2.5 5.0 7.5 10.0 12.5 15.0 17.5 20.0
Patients selected from each end
Residual disease
pCR

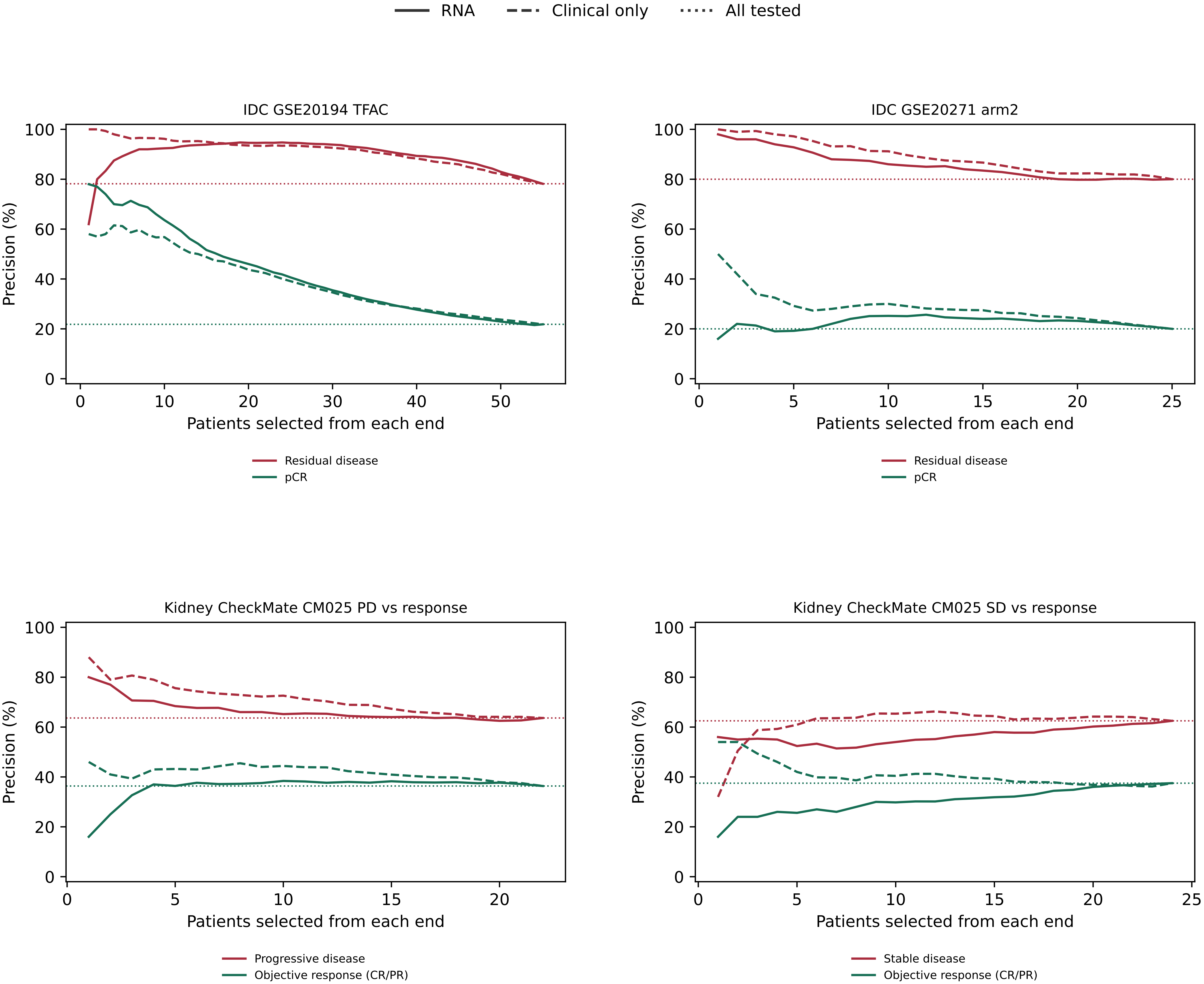

RNA
Clinical only
All tested
IDC GSE20194 TFAC
Precision (%)
0 20 40 60 80 100
0 10 20 30 40 50
Patients selected from each end
Residual disease
pCR
IDC GSE20271 arm2
Precision (%)
0 20 40 60 80 100
0 5 10 15 20 25
Patients selected from each end
Residual disease
pCR
Kidney CheckMate CM025 PD vs response
Precision (%)
0 20 40 60 80 100
0 5 10 15 20
Patients selected from each end
Progressive disease
Objective response (CR/PR)
Kidney CheckMate CM025 SD vs response
Precision (%)
0 20 40 60 80 100
0 5 10 15 20 25
Patients selected from each end
Stable disease
Objective response (CR/PR)

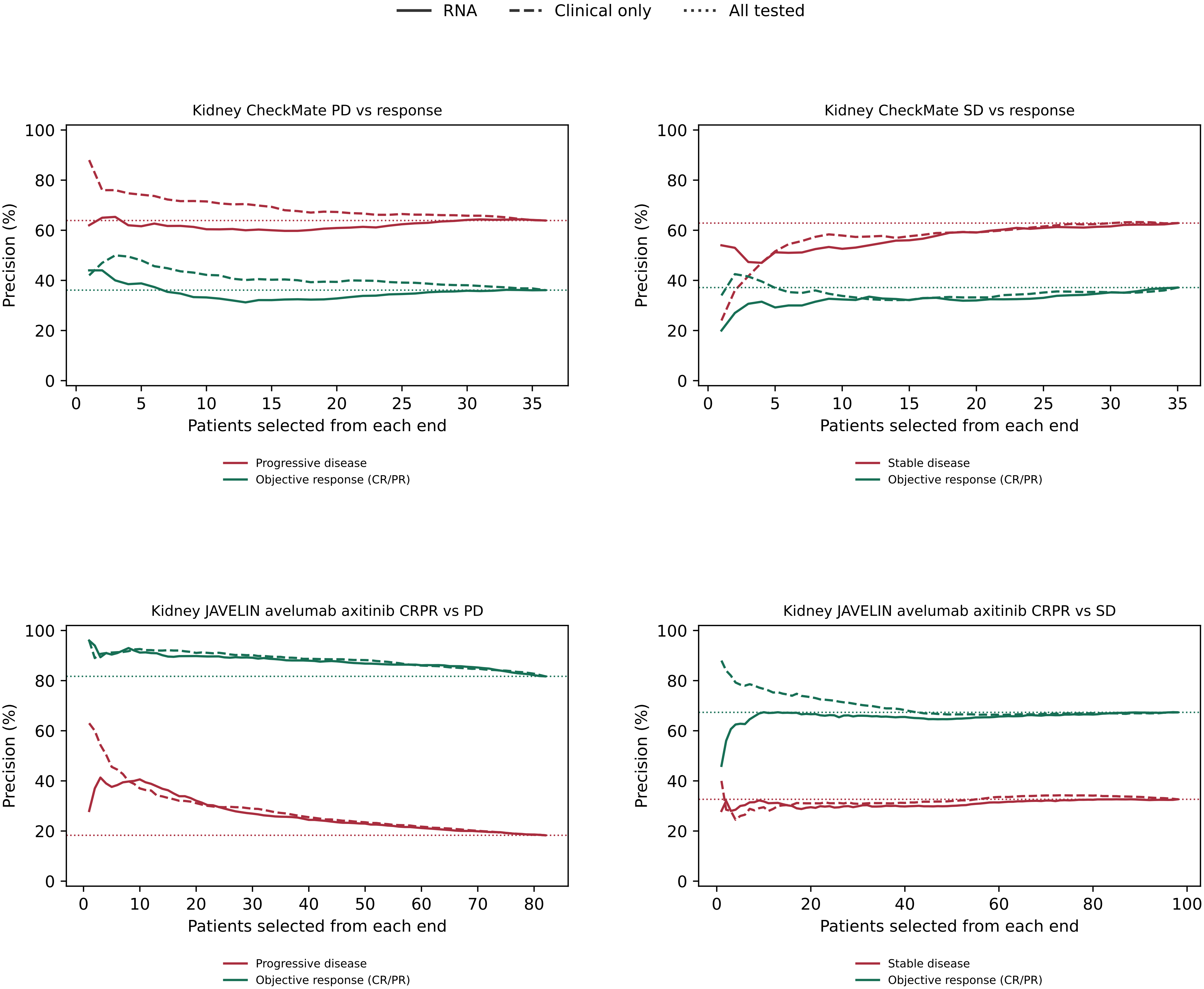

RNA
Clinical only
All tested
Kidney CheckMate PD vs response
Precision (%)
0 20 40 60 80 100
0 5 10 15 20 25 30 35
Patients selected from each end
Progressive disease
Objective response (CR/PR)
Kidney CheckMate SD vs response
Precision (%)
0 20 40 60 80 100
0 5 10 15 20 25 30 35
Patients selected from each end
Stable disease
Objective response (CR/PR)
Kidney JAVELIN avelumab axitinib CRPR vs PD
Precision (%)
0 20 40 60 80 100
0 10 20 30 40 50 60 70 80
Patients selected from each end
Progressive disease
Objective response (CR/PR)
Kidney JAVELIN avelumab axitinib CRPR vs SD
Precision (%)
0 20 40 60 80 100
0 20 40 60 80 100
Patients selected from each end
Stable disease
Objective response (CR/PR)

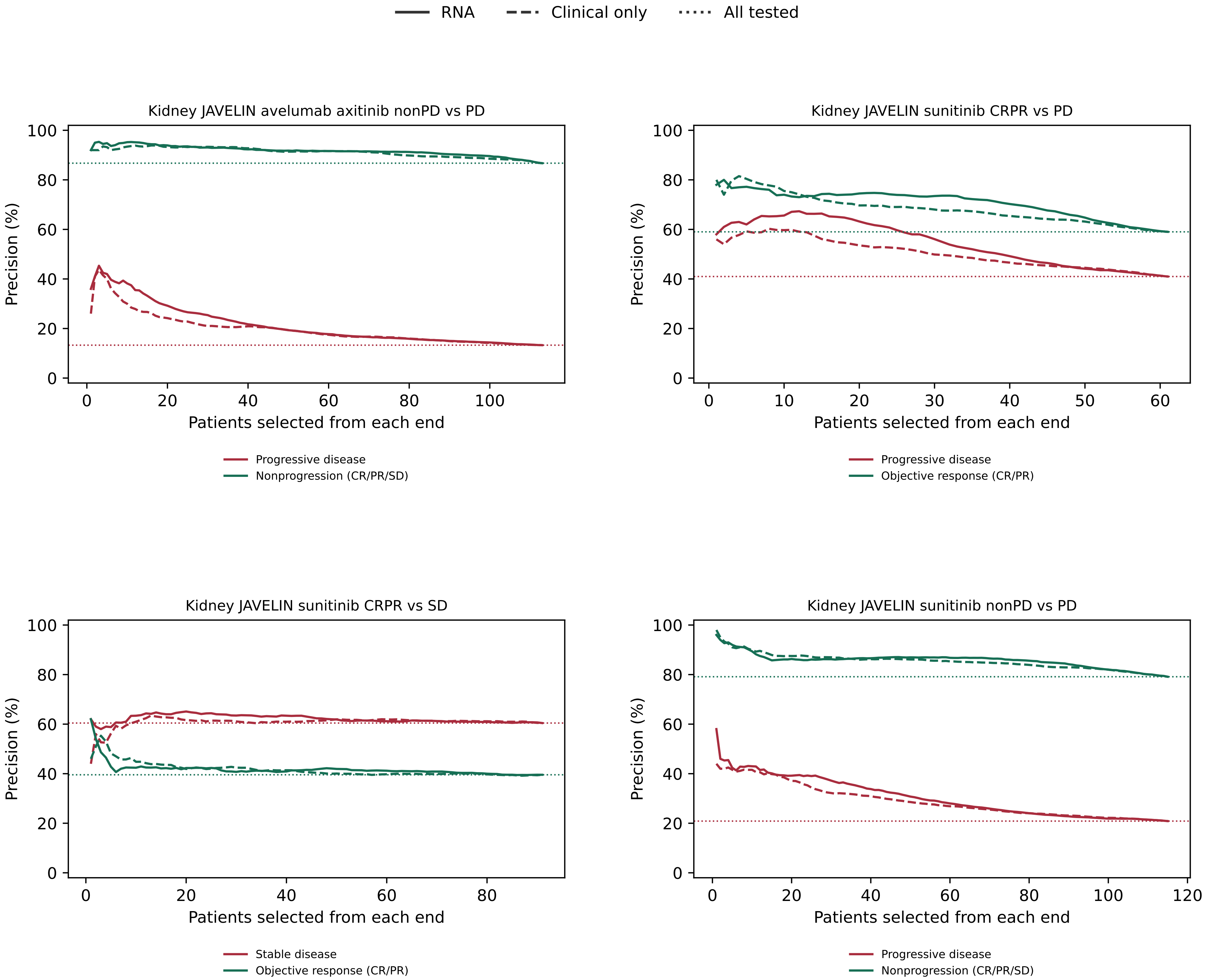

RNA
Clinical only
All tested
Kidney JAVELIN avelumab axitinib nonPD vs PD
Precision (%)
0 20 40 60 80 100
0 20 40 60 80 100
Patients selected from each end
Progressive disease
Nonprogression (CR/PR/SD)
Kidney JAVELIN sunitinib CRPR vs PD
Precision (%)
0 20 40 60 80 100
0 10 20 30 40 50 60
Patients selected from each end
Progressive disease
Objective response (CR/PR)
Kidney JAVELIN sunitinib CRPR vs SD
Precision (%)
0 20 40 60 80 100
0 20 40 60 80
Patients selected from each end
Stable disease
Objective response (CR/PR)
Kidney JAVELIN sunitinib nonPD vs PD
Precision (%)
0 20 40 60 80 100
0 20 40 60 80 100 120
Patients selected from each end
Progressive disease
Nonprogression (CR/PR/SD)

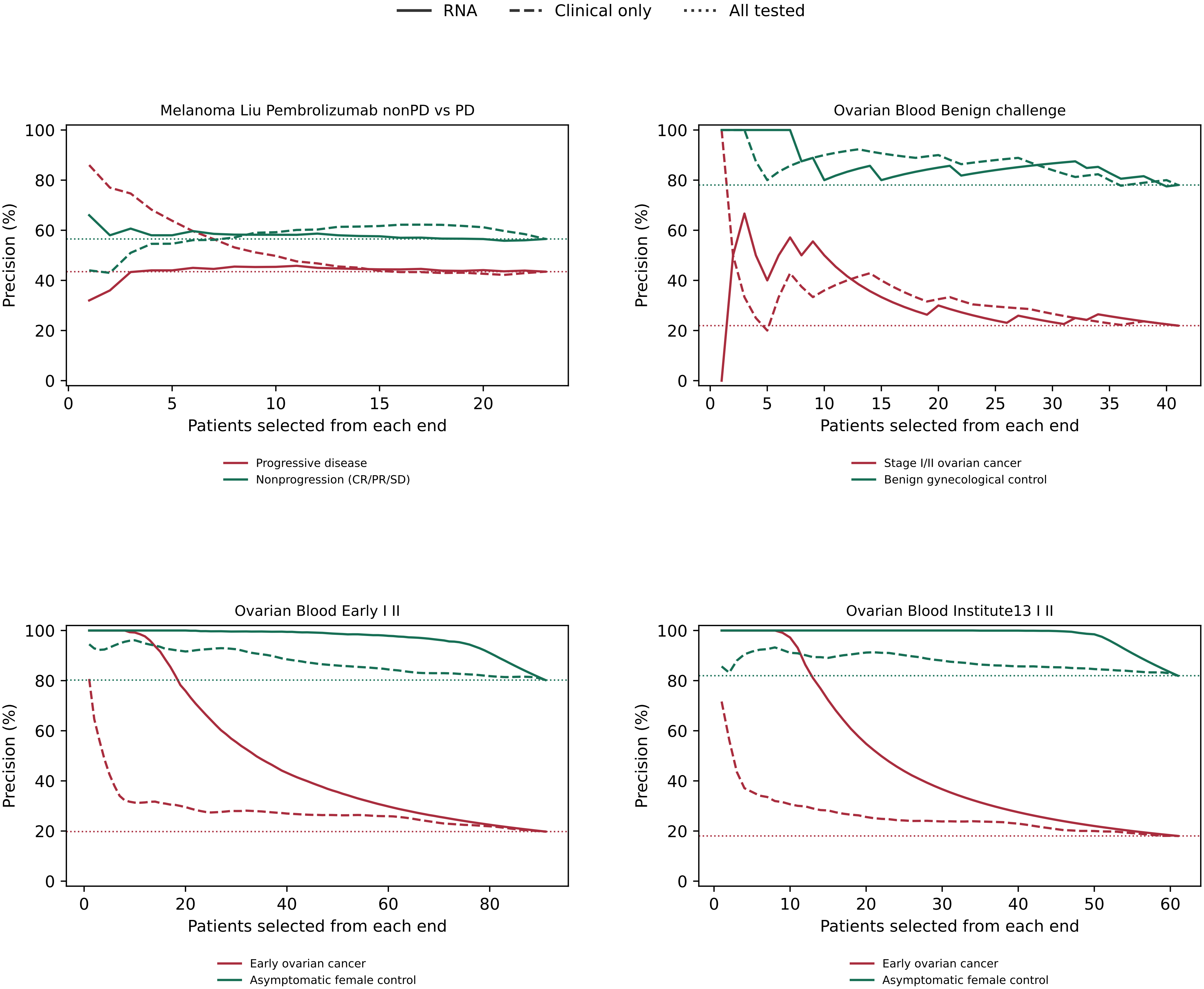

RNA
Clinical only
All tested
Melanoma Liu Pembrolizumab nonPD vs PD
Precision (%)
0 20 40 60 80 100
0 5 10 15 20
Patients selected from each end
Progressive disease
Nonprogression (CR/PR/SD)
Ovarian Blood Benign challenge
Precision (%)
0 20 40 60 80 100
0 5 10 15 20 25 30 35 40
Patients selected from each end
Stage I/II ovarian cancer
Benign gynecological control
Ovarian Blood Early I II
Precision (%)
0 20 40 60 80 100
0 20 40 60 80
Patients selected from each end
Early ovarian cancer
Asymptomatic female control
Ovarian Blood Institute13 I II
Precision (%)
0 20 40 60 80 100
0 10 20 30 40 50 60
Patients selected from each end
Early ovarian cancer
Asymptomatic female control

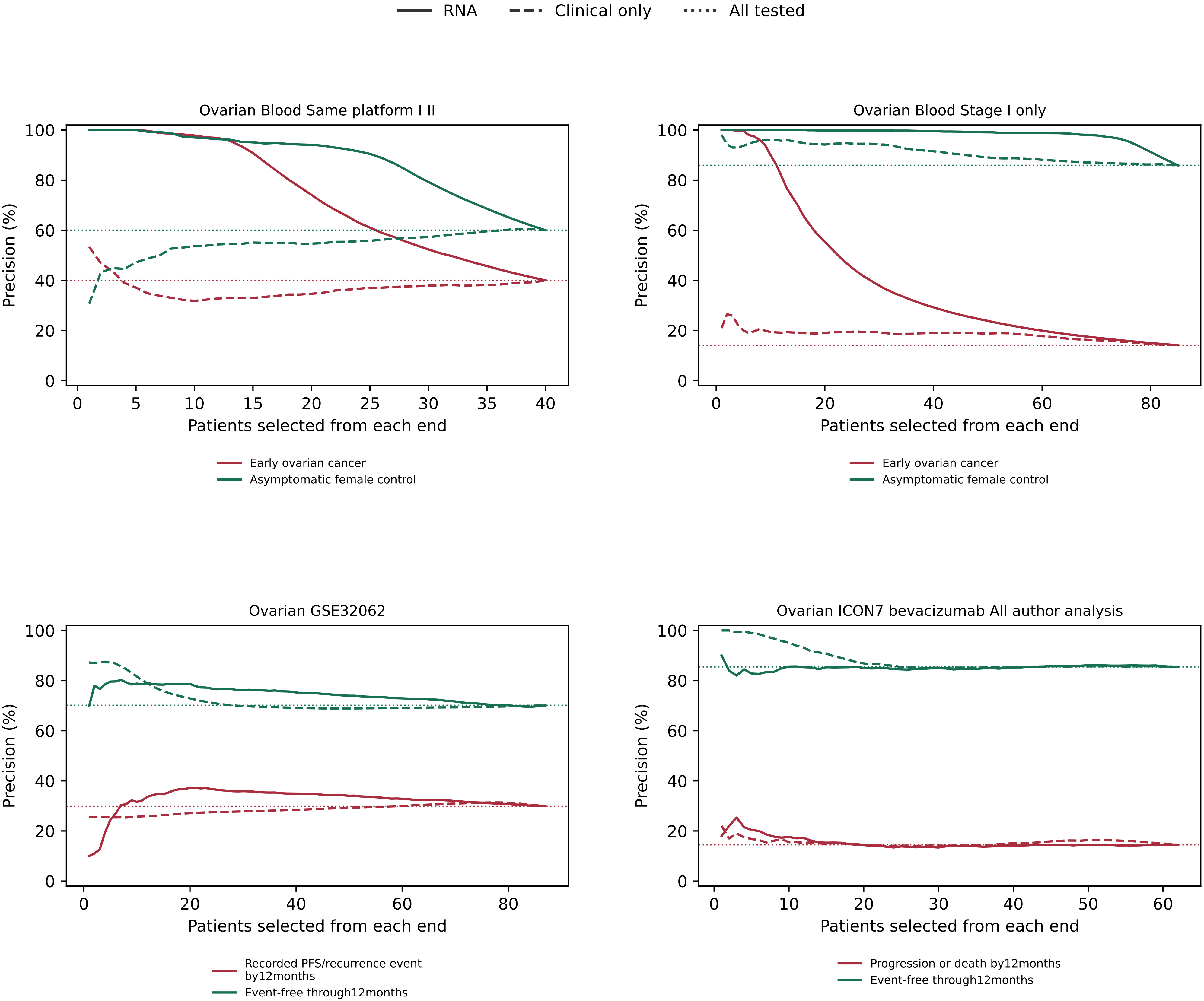

RNA
Clinical only
All tested
Ovarian Blood Same platform I II
Precision (%)
100
80
60
40
20
0
0 5 10 15 20 25 30 35 40
Patients selected from each end
Early ovarian cancer
Asymptomatic female control
Ovarian Blood Stage I only
Precision (%)
100
80
60
40
20
0
0 20 40 60 80
Patients selected from each end
Early ovarian cancer
Asymptomatic female control
Ovarian GSE32062
Precision (%)
100
80
60
40
20
0
0 20 40 60 80
Patients selected from each end
Recorded PFS/recurrence event by12months
Event-free through12months
Ovarian ICON7 bevacizumab All author analysis
Precision (%)
100
80
60
40
20
0
0 10 20 30 40 50 60
Patients selected from each end
Progression or death by12months
Event-free through12months

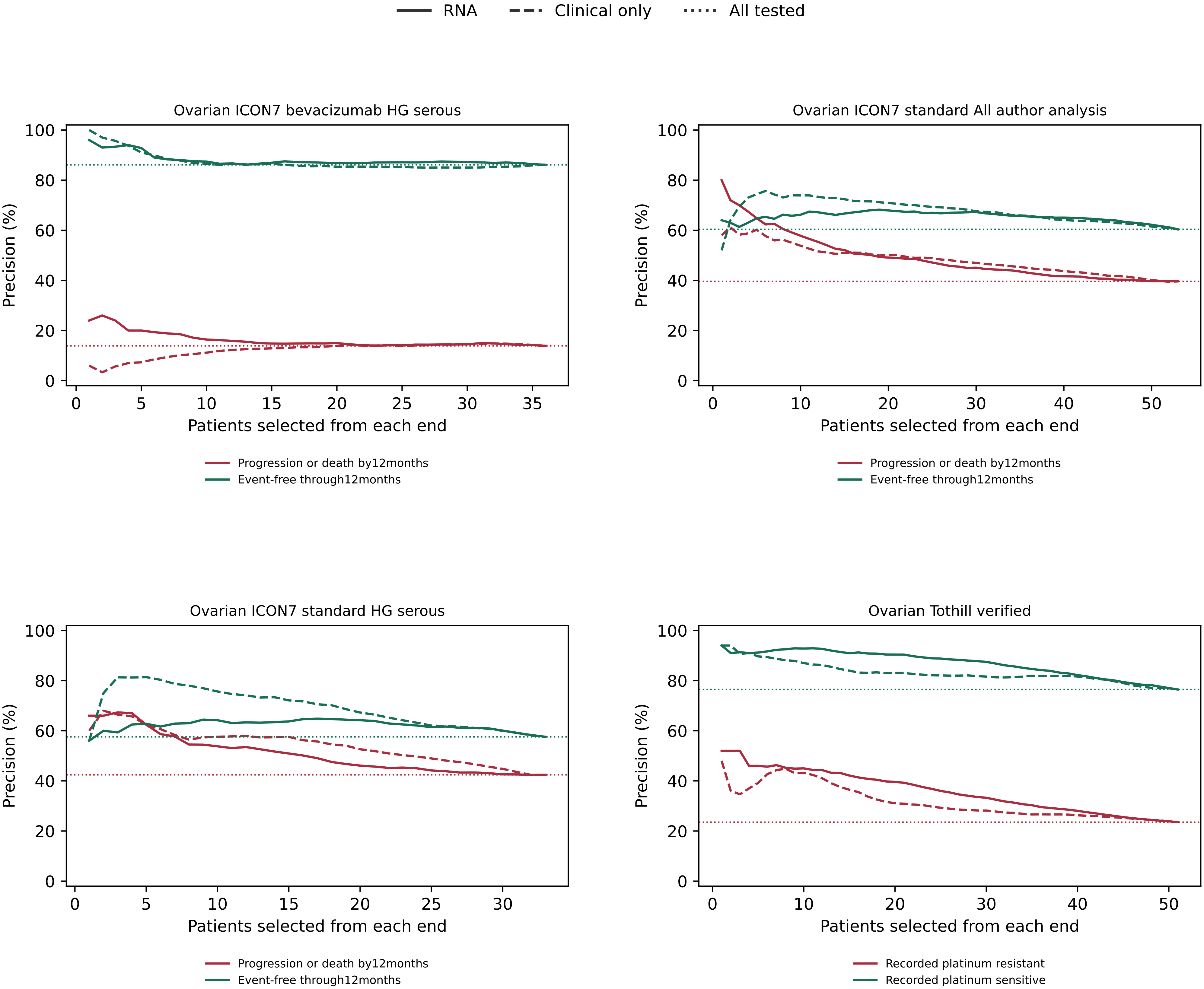

RNA
Clinical only
All tested
Ovarian ICON7 bevacizumab HG serous
Precision (%)
0 20 40 60 80 100
0 5 10 15 20 25 30 35
Patients selected from each end
Progression or death by12months
Event-free through12months
Ovarian ICON7 standard All author analysis
Precision (%)
0 20 40 60 80 100
0 10 20 30 40 50
Patients selected from each end
Progression or death by12months
Event-free through12months
Ovarian ICON7 standard HG serous
Precision (%)
0 20 40 60 80 100
0 5 10 15 20 25 30
Patients selected from each end
Progression or death by12months
Event-free through12months
Ovarian Tothill verified
Precision (%)
0 20 40 60 80 100
0 10 20 30 40 50
Patients selected from each end
Recorded platinum resistant
Recorded platinum sensitive

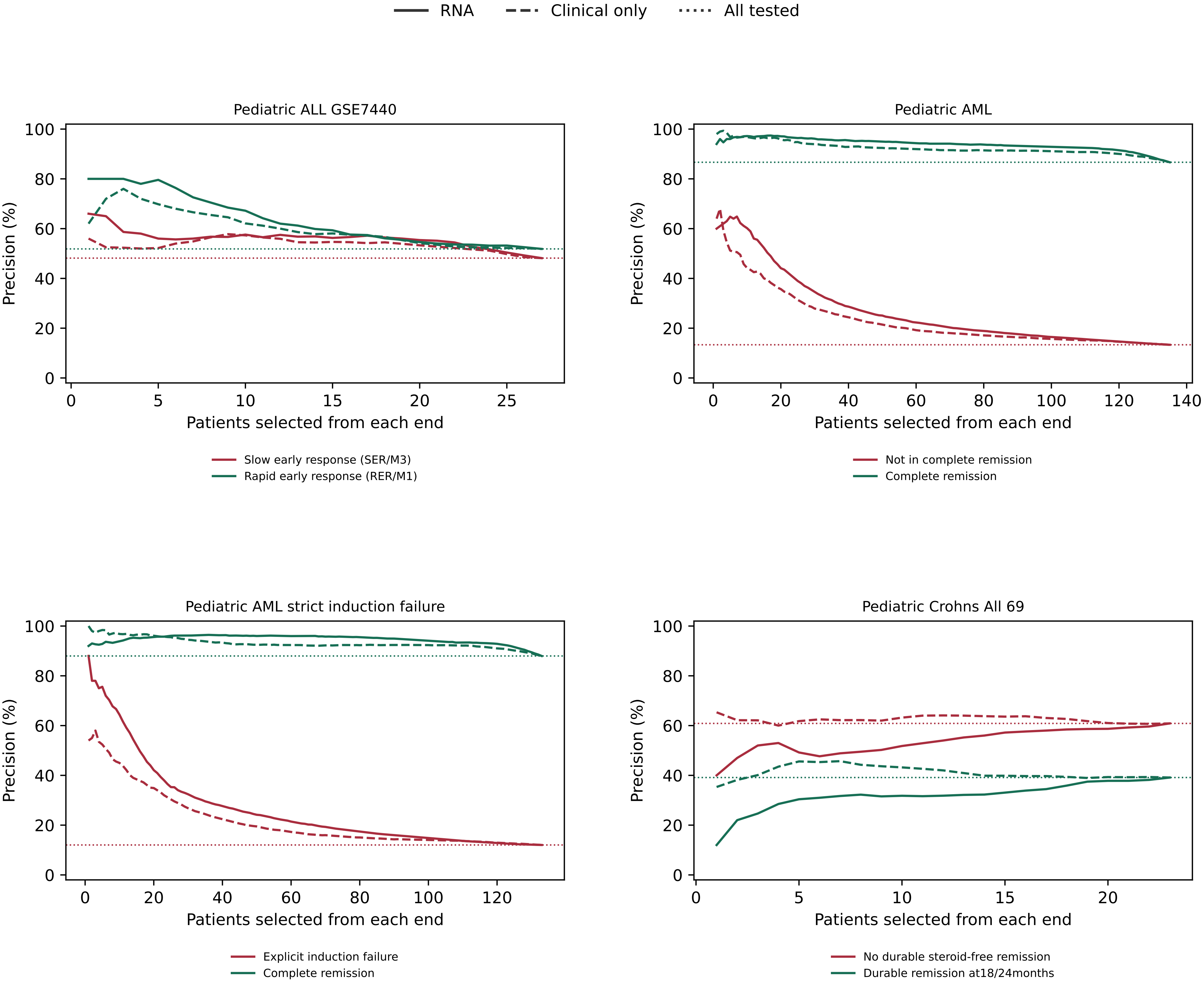

RNA
Clinical only
All tested
Pediatric ALL GSE7440
Precision (%)
0 20 40 60 80 100
0 5 10 15 20 25
Patients selected from each end
Slow early response (SER/M3)
Rapid early response (RER/M1)
Pediatric AML
Precision (%)
0 20 40 60 80 100
0 20 40 60 80 100 120 140
Patients selected from each end
Not in complete remission
Complete remission
Pediatric AML strict induction failure
Precision (%)
0 20 40 60 80 100
0 20 40 60 80 100 120
Patients selected from each end
Explicit induction failure
Complete remission
Pediatric Crohns All 69
Precision (%)
0 20 40 60 80 100
0 5 10 15 20
Patients selected from each end
No durable steroid-free remission
Durable remission at18/24months

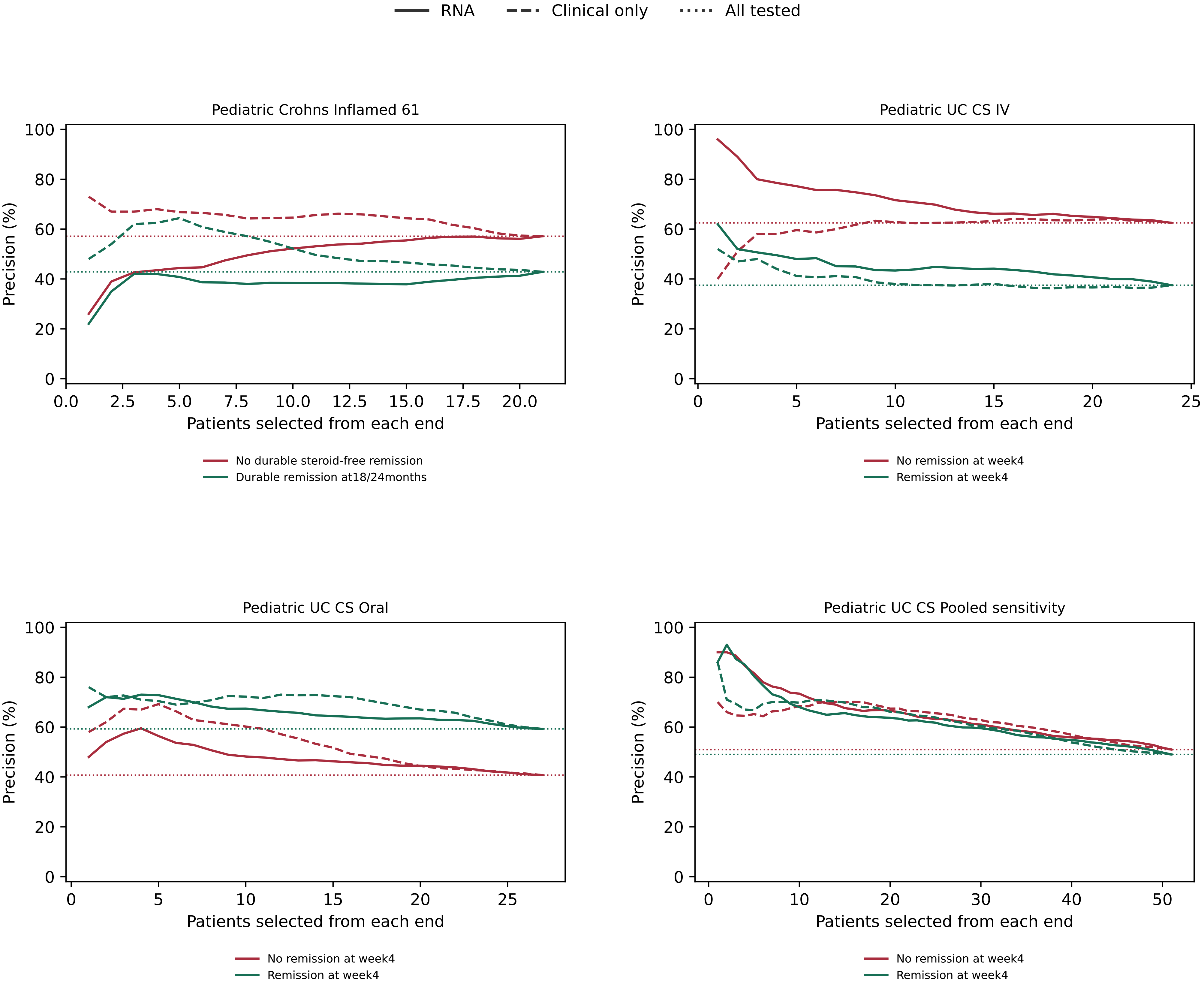

RNA
Clinical only
All tested
Pediatric Crohns Inflamed 61
Precision (%)
0 20 40 60 80 100
0.0 2.5 5.0 7.5 10.0 12.5 15.0 17.5 20.0
Patients selected from each end
No durable steroid-free remission
Durable remission at18/24months
Pediatric UC CS IV
Precision (%)
0 20 40 60 80 100
0 5 10 15 20 25
Patients selected from each end
No remission at week4
Remission at week4
Pediatric UC CS Oral
Precision (%)
0 20 40 60 80 100
0 5 10 15 20 25
Patients selected from each end
No remission at week4
Remission at week4
Pediatric UC CS Pooled sensitivity
Precision (%)
0 20 40 60 80 100
0 10 20 30 40 50
Patients selected from each end
No remission at week4
Remission at week4

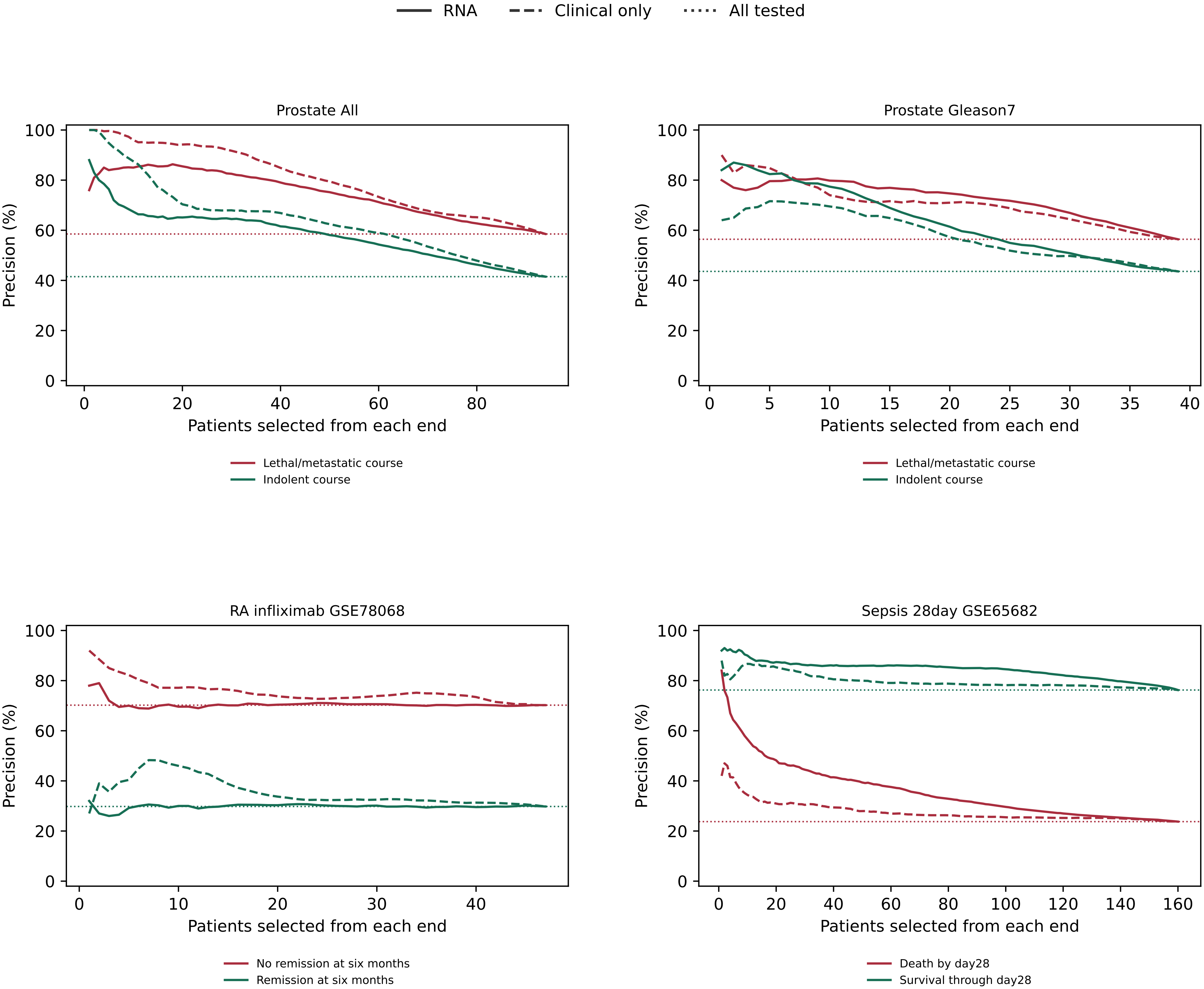

RNA
Clinical only
All tested
Prostate All
Precision (%)
0 20 40 60 80 100
0 20 40 60 80
Patients selected from each end
Lethal/metastatic course
Indolent course
Prostate Gleason7
Precision (%)
0 20 40 60 80 100
0 5 10 15 20 25 30 35 40
Patients selected from each end
Lethal/metastatic course
Indolent course
RA infliximab GSE78068
Precision (%)
0 20 40 60 80 100
0 10 20 30 40
Patients selected from each end
No remission at six months
Remission at six months
Sepsis 28day GSE65682
Precision (%)
0 20 40 60 80 100
0 20 40 60 80 100 120 140 160
Patients selected from each end
Death by day28
Survival through day28

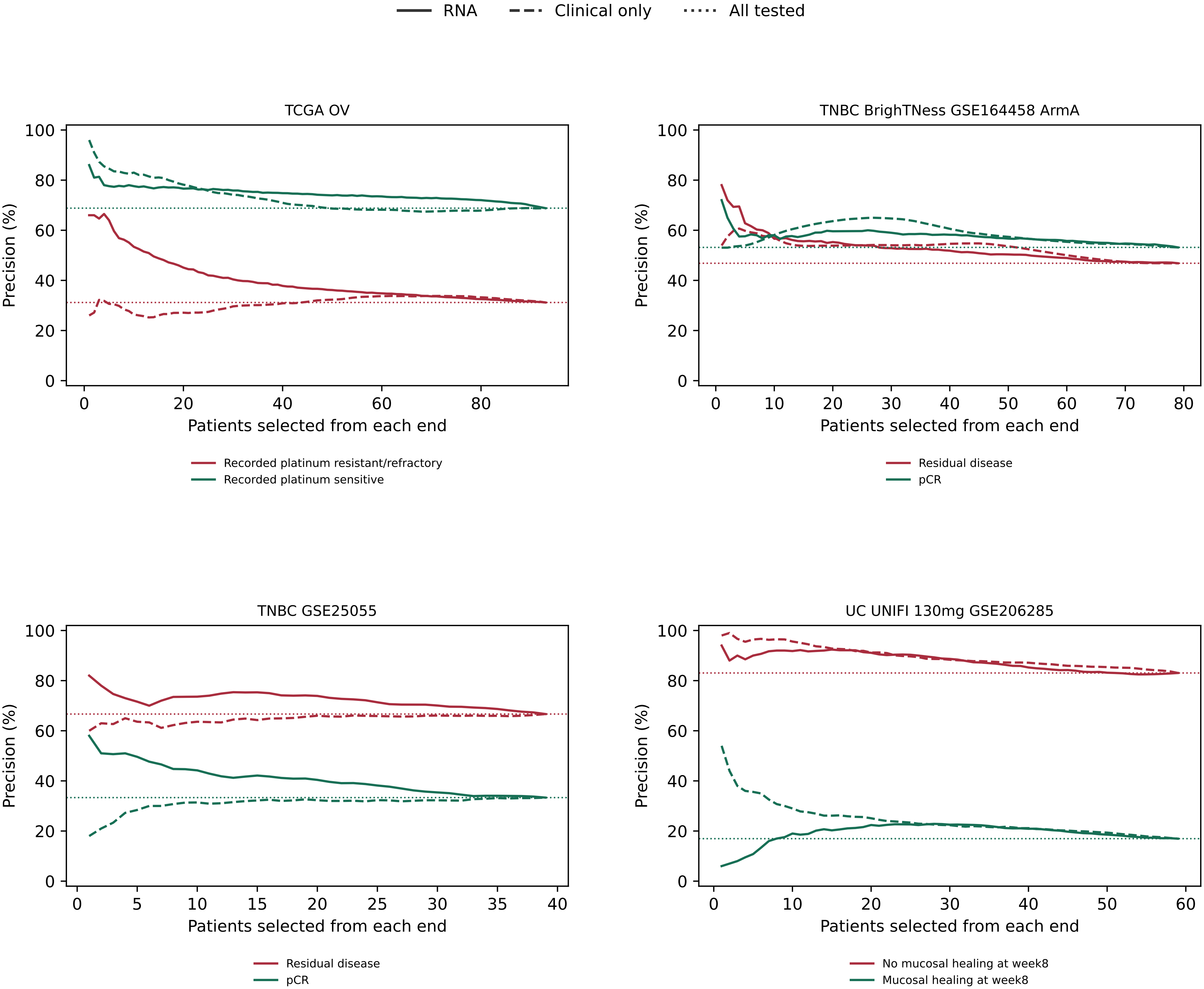

RNA
Clinical only
All tested
TCGA OV
Precision (%)
100
80
60
40
20
0
0 20 40 60 80
Patients selected from each end
Recorded platinum resistant/refractory
Recorded platinum sensitive
TNBC BrighTNess GSE164458 ArmA
Precision (%)
100
80
60
40
20
0
0 10 20 30 40 50 60 70 80
Patients selected from each end
Residual disease
pCR
TNBC GSE25055
Precision (%)
100
80
60
40
20
0
0 5 10 15 20 25 30 35 40
Patients selected from each end
Residual disease
pCR
UC UNIFI 130mg GSE206285
Precision (%)
100
80
60
40
20
0
0 10 20 30 40 50 60
Patients selected from each end
No mucosal healing at week8
Mucosal healing at week8

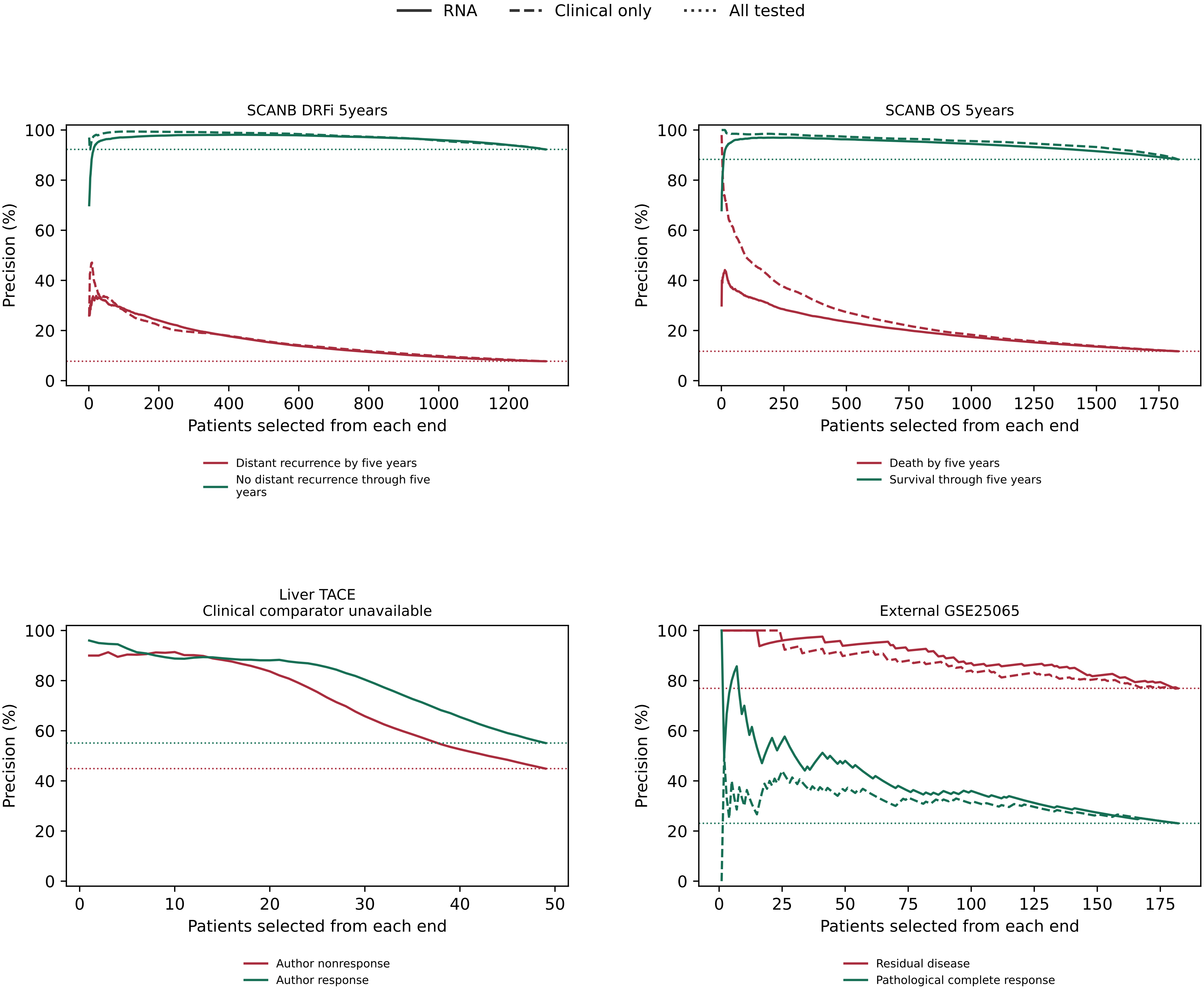

RNA
Clinical only
All tested
SCANB DRFi 5years
Precision (%)
0 20 40 60 80 100
0 200 400 600 800 1000 1200
Patients selected from each end
Distant recurrence by five years
No distant recurrence through five years
SCANB OS 5years
Precision (%)
0 20 40 60 80 100
0 250 500 750 1000 1250 1500 1750
Patients selected from each end
Death by five years
Survival through five years
Liver TACE
Clinical comparator unavailable
Precision (%)
0 20 40 60 80 100
0 10 20 30 40 50
Patients selected from each end
Author nonresponse
Author response
External GSE25065
Precision (%)
0 20 40 60 80 100
0 25 50 75 100 125 150 175
Patients selected from each end
Residual disease
Pathological complete response

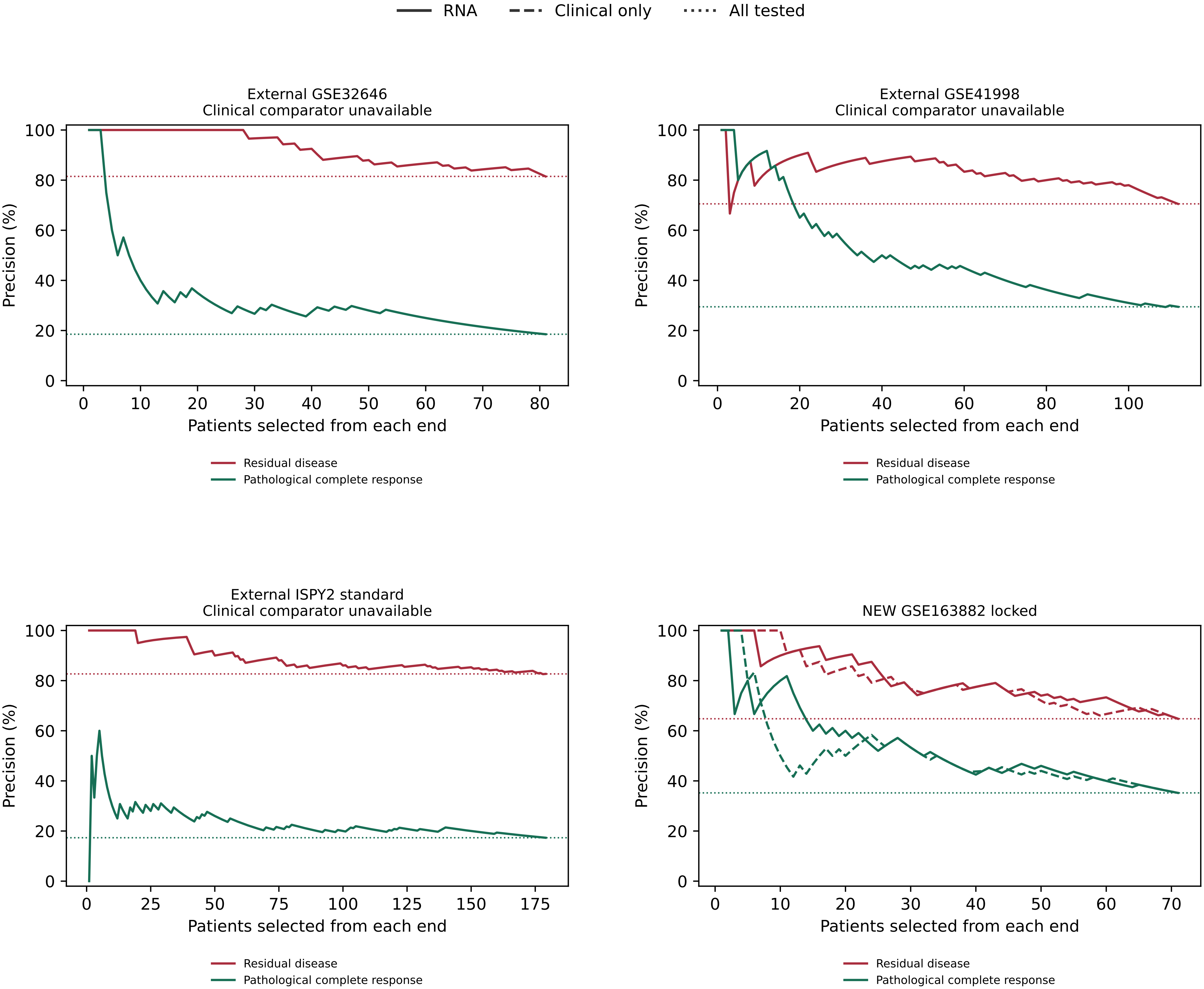

RNA
Clinical only
All tested
External GSE32646
Clinical comparator unavailable
Precision (%)
0 20 40 60 80 100
0 10 20 30 40 50 60 70 80
Patients selected from each end
Residual disease
Pathological complete response
External GSE41998
Clinical comparator unavailable
Precision (%)
0 20 40 60 80 100
0 20 40 60 80 100
Patients selected from each end
Residual disease
Pathological complete response
External ISPY2 standard
Clinical comparator unavailable
Precision (%)
0 20 40 60 80 100
0 25 50 75 100 125 150 175
Patients selected from each end
Residual disease
Pathological complete response
NEW GSE163882 locked
Precision (%)
0 20 40 60 80 100
0 10 20 30 40 50 60 70
Patients selected from each end
Residual disease
Pathological complete response

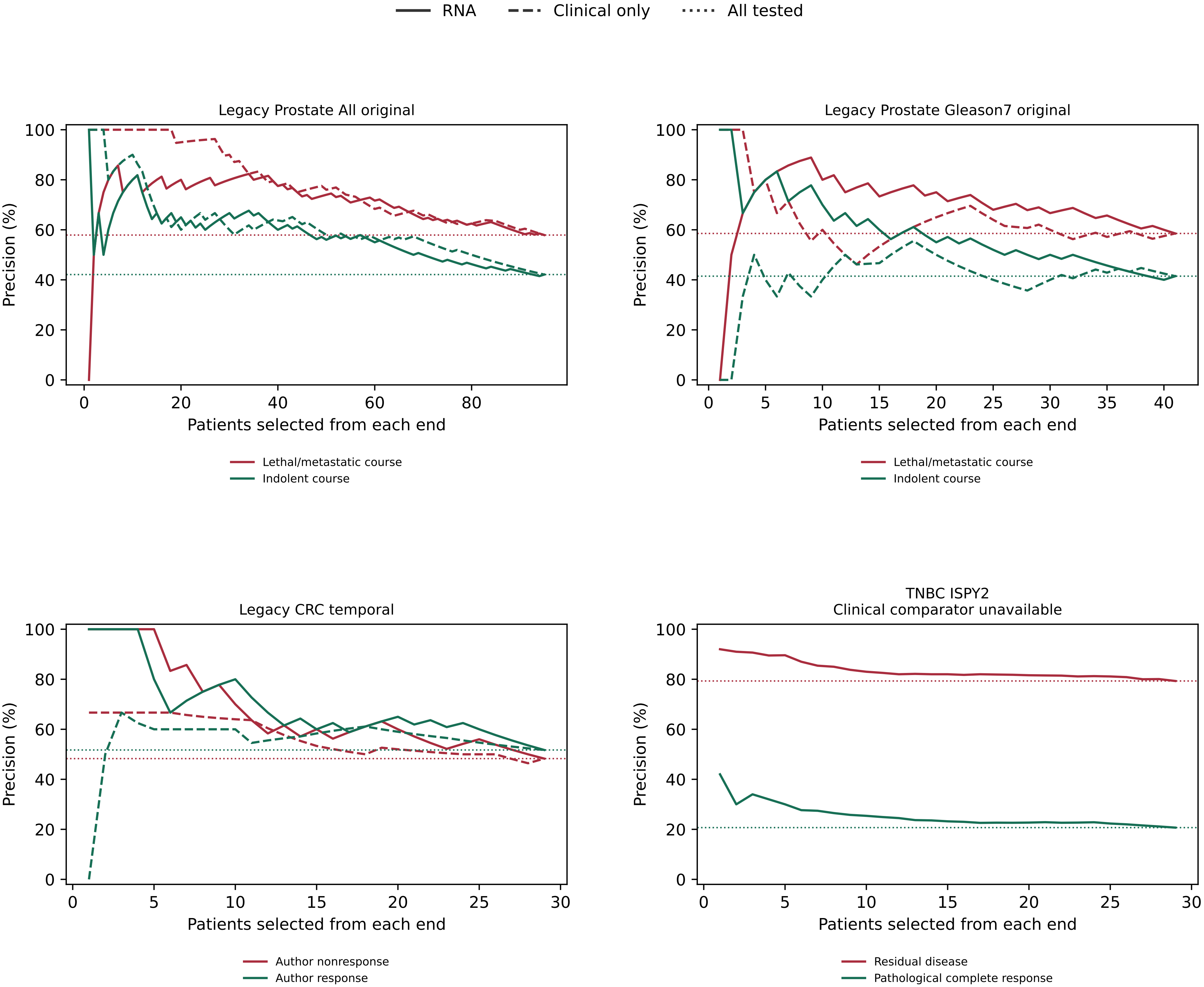


RNA
Clinical only
All tested
Legacy Prostate All original
Precision (%)
0 20 40 60 80 100
0 20 40 60 80
Patients selected from each end
Lethal/metastatic course
Indolent course
Legacy Prostate Gleason7 original
Precision (%)
0 20 40 60 80 100
0 5 10 15 20 25 30 35 40
Patients selected from each end
Lethal/metastatic course
Indolent course
Legacy CRC temporal
Precision (%)
0 20 40 60 80 100
0 5 10 15 20 25 30
Patients selected from each end
Author nonresponse
Author response
TNBC ISPY2
Clinical comparator unavailable
Precision (%)
0 20 40 60 80 100
0 5 10 15 20 25 30
Patients selected from each end
Residual disease
Pathological complete response

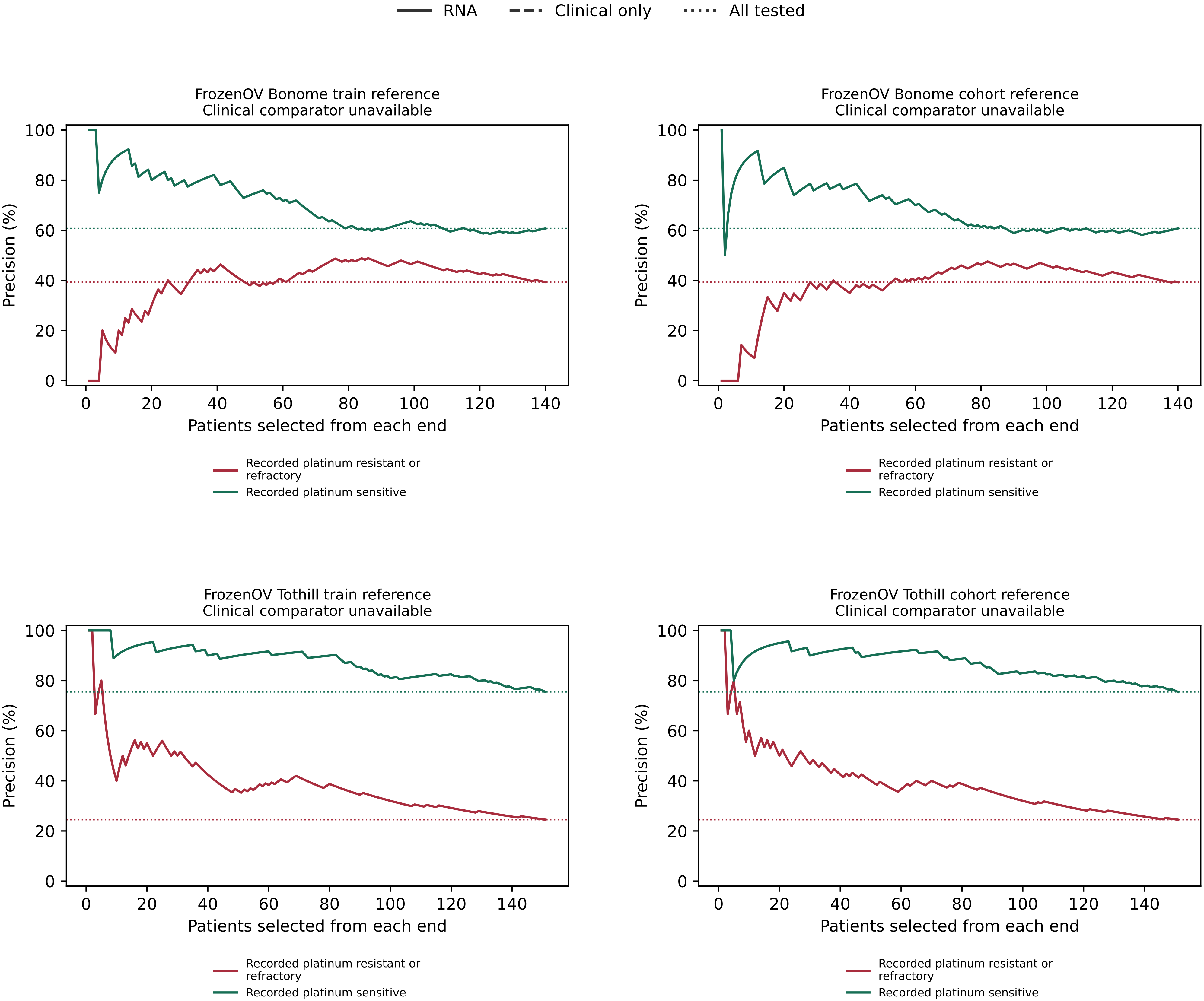

RNA
Clinical only
All tested
FrozenOV Bonome train reference
Clinical comparator unavailable
Precision (%)
100
80
60
40
20
0
0 20 40 60 80 100 120 140
Patients selected from each end
Recorded platinum resistant or refractory
Recorded platinum sensitive
FrozenOV Bonome cohort reference
Clinical comparator unavailable
Precision (%)
100
80
60
40
20
0
0 20 40 60 80 100 120 140
Patients selected from each end
Recorded platinum resistant or refractory
Recorded platinum sensitive
FrozenOV Tothill train reference
Clinical comparator unavailable
Precision (%)
100
80
60
40
20
0
0 20 40 60 80 100 120 140
Patients selected from each end
Recorded platinum resistant or refractory
Recorded platinum sensitive
FrozenOV Tothill cohort reference
Clinical comparator unavailable
Precision (%)
100
80
60
40
20
0
0 20 40 60 80 100 120 140
Patients selected from each end
Recorded platinum resistant or refractory
Recorded platinum sensitive

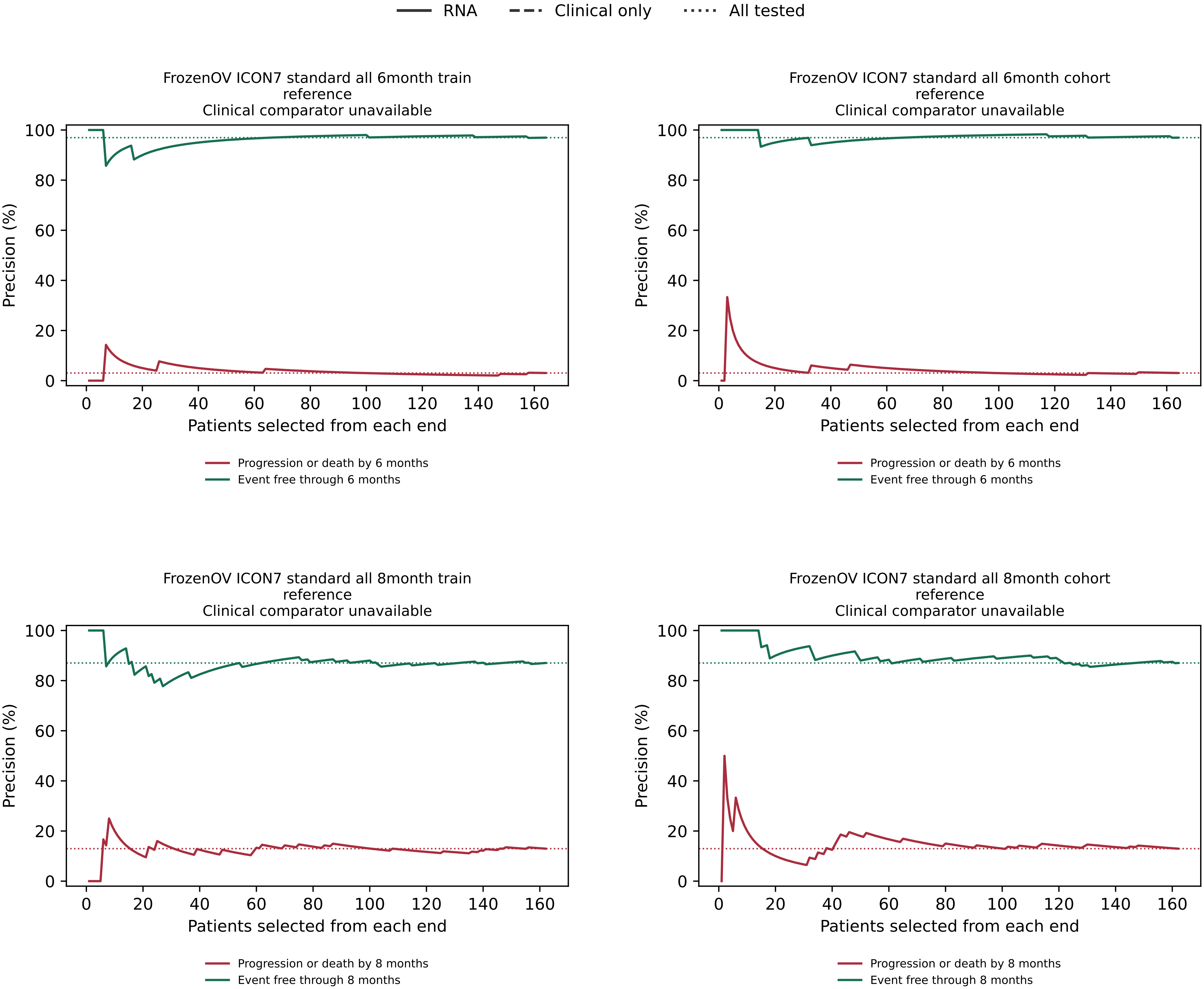

RNA
Clinical only
All tested
FrozenOV ICON7 standard all 6month train reference
Clinical comparator unavailable
Precision (%)
0 20 40 60 80 100
0 20 40 60 80 100 120 140 160
Patients selected from each end
Progression or death by 6 months
Event free through 6 months
FrozenOV ICON7 standard all 6month cohort reference
Clinical comparator unavailable
Precision (%)
0 20 40 60 80 100
0 20 40 60 80 100 120 140 160
Patients selected from each end
Progression or death by 6 months
Event free through 6 months
FrozenOV ICON7 standard all 8month train reference
Clinical comparator unavailable
Precision (%)
0 20 40 60 80 100
0 20 40 60 80 100 120 140 160
Patients selected from each end
Progression or death by 8 months
Event free through 8 months
FrozenOV ICON7 standard all 8month cohort reference
Clinical comparator unavailable
Precision (%)
0 20 40 60 80 100
0 20 40 60 80 100 120 140 160
Patients selected from each end
Progression or death by 8 months
Event free through 8 months

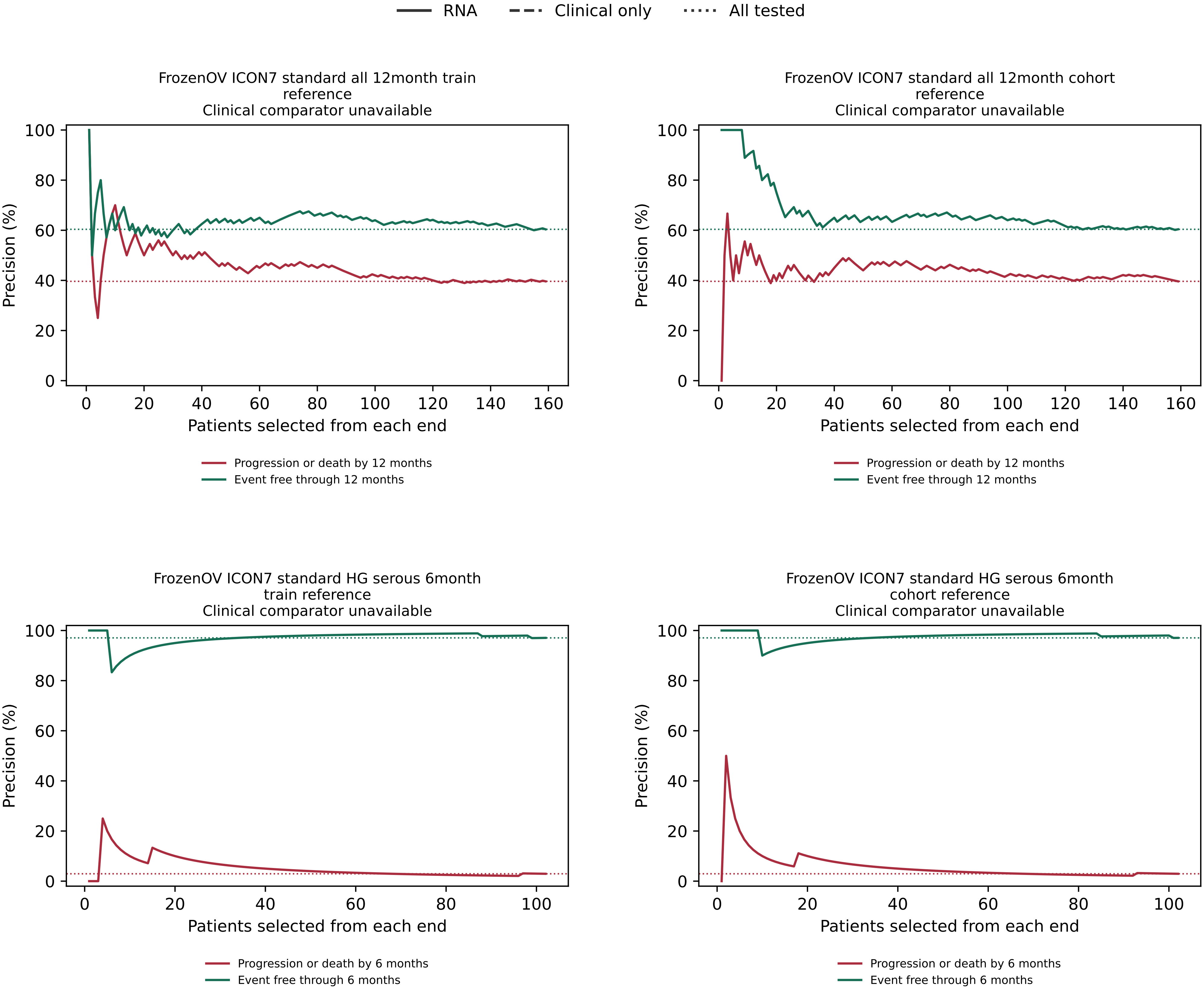

RNA
Clinical only
All tested
FrozenOV ICON7 standard all 12month train reference
Clinical comparator unavailable
Precision (%)
100
80
60
40
20
0
0 20 40 60 80 100 120 140 160
Patients selected from each end
Progression or death by 12 months
Event free through 12 months
FrozenOV ICON7 standard all 12month cohort reference
Clinical comparator unavailable
Precision (%)
100
80
60
40
20
0
0 20 40 60 80 100 120 140 160
Patients selected from each end
Progression or death by 12 months
Event free through 12 months
FrozenOV ICON7 standard HG serous 6month train reference
Clinical comparator unavailable
Precision (%)
100
80
60
40
20
0
0 20 40 60 80 100
Patients selected from each end
Progression or death by 6 months
Event free through 6 months
FrozenOV ICON7 standard HG serous 6month cohort reference
Clinical comparator unavailable
Precision (%)
100
80
60
40
20
0
0 20 40 60 80 100
Patients selected from each end
Progression or death by 6 months
Event free through 6 months

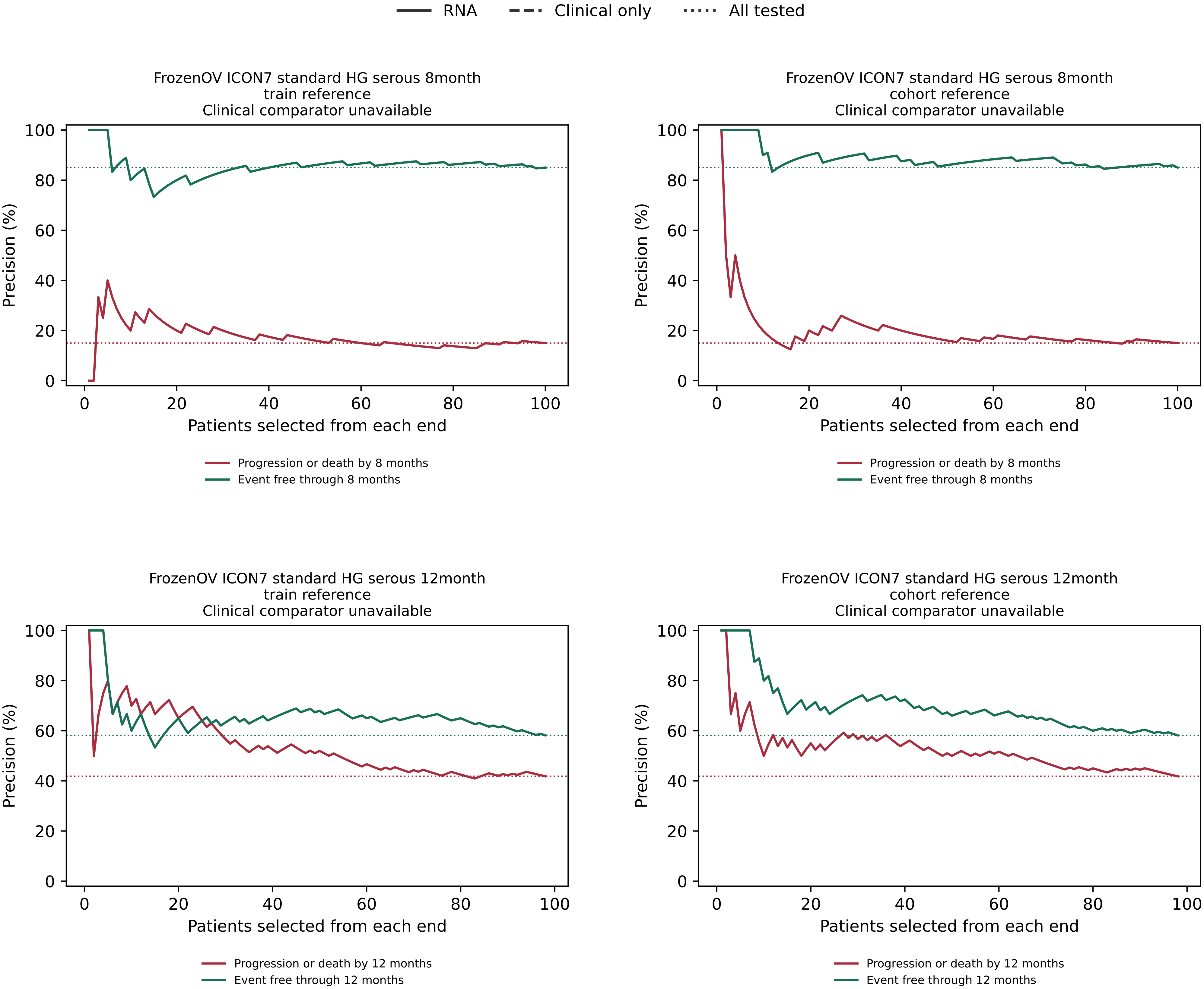


RNA
Clinical only
All tested
FrozenOV ICON7 standard HG serous 8month
train reference
Clinical comparator unavailable
Precision (%)
0 20 40 60 80 100
Patients selected from each end
0 20 40 60 80 100
Progression or death by 8 months
Event free through 8 months
FrozenOV ICON7 standard HG serous 8month
cohort reference
Clinical comparator unavailable
Precision (%)
0 20 40 60 80 100
Patients selected from each end
0 20 40 60 80 100
Progression or death by 8 months
Event free through 8 months
FrozenOV ICON7 standard HG serous 12month
train reference
Clinical comparator unavailable
Precision (%)
0 20 40 60 80 100
Patients selected from each end
0 20 40 60 80 100
Progression or death by 12 months
Event free through 12 months
FrozenOV ICON7 standard HG serous 12month
cohort reference
Clinical comparator unavailable
Precision (%)
0 20 40 60 80 100
Patients selected from each end
0 20 40 60 80 100
Progression or death by 12 months
Event free through 12 months

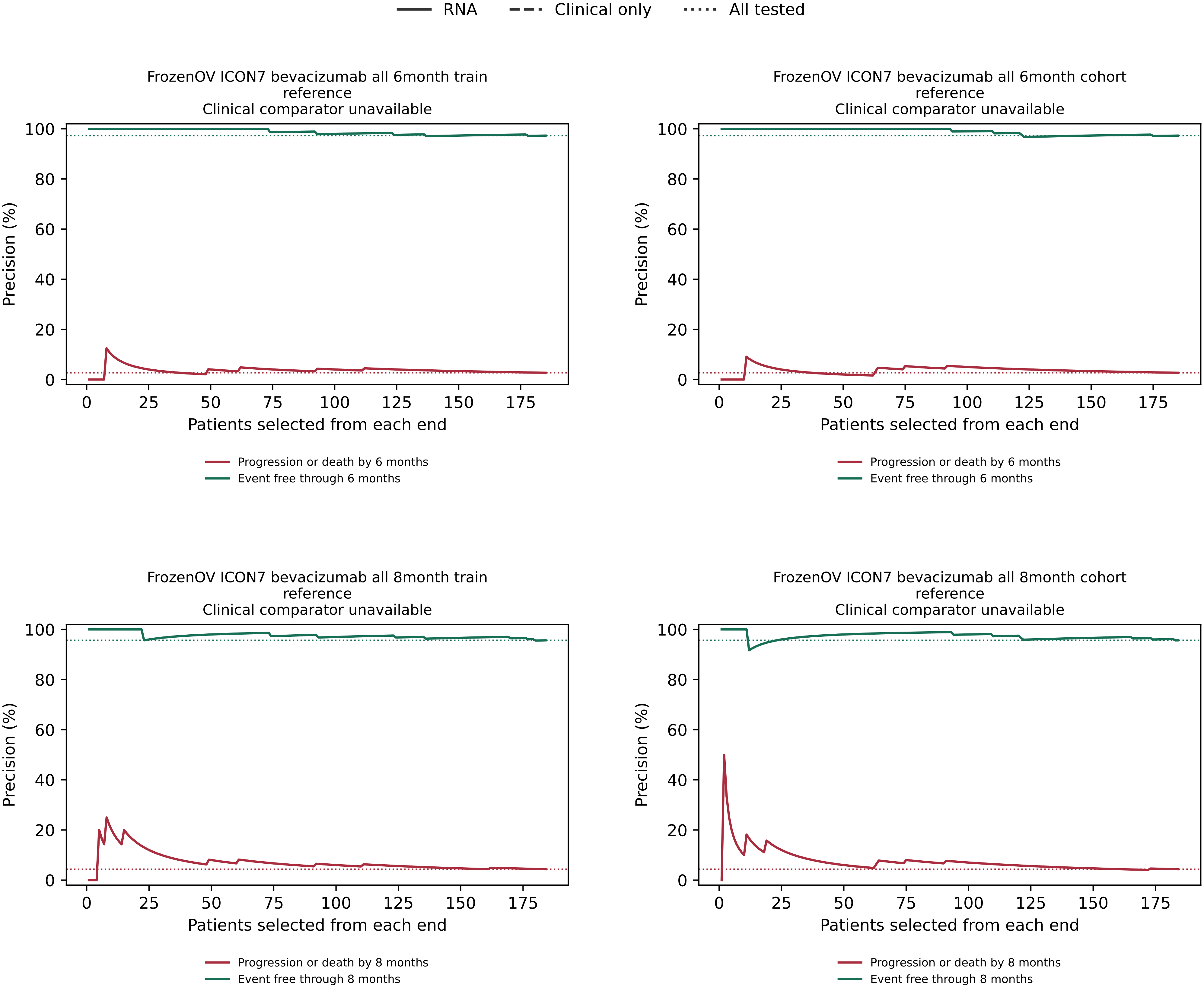

RNA
Clinical only
All tested
FrozenOV ICON7 bevacizumab all 6month train reference
Clinical comparator unavailable
Precision (%)
0 20 40 60 80 100
0 25 50 75 100 125 150 175
Patients selected from each end
Progression or death by 6 months
Event free through 6 months
FrozenOV ICON7 bevacizumab all 6month cohort reference
Clinical comparator unavailable
Precision (%)
0 20 40 60 80 100
0 25 50 75 100 125 150 175
Patients selected from each end
Progression or death by 6 months
Event free through 6 months
FrozenOV ICON7 bevacizumab all 8month train reference
Clinical comparator unavailable
Precision (%)
0 20 40 60 80 100
0 25 50 75 100 125 150 175
Patients selected from each end
Progression or death by 8 months
Event free through 8 months
FrozenOV ICON7 bevacizumab all 8month cohort reference
Clinical comparator unavailable
Precision (%)
0 20 40 60 80 100
0 25 50 75 100 125 150 175
Patients selected from each end
Progression or death by 8 months
Event free through 8 months

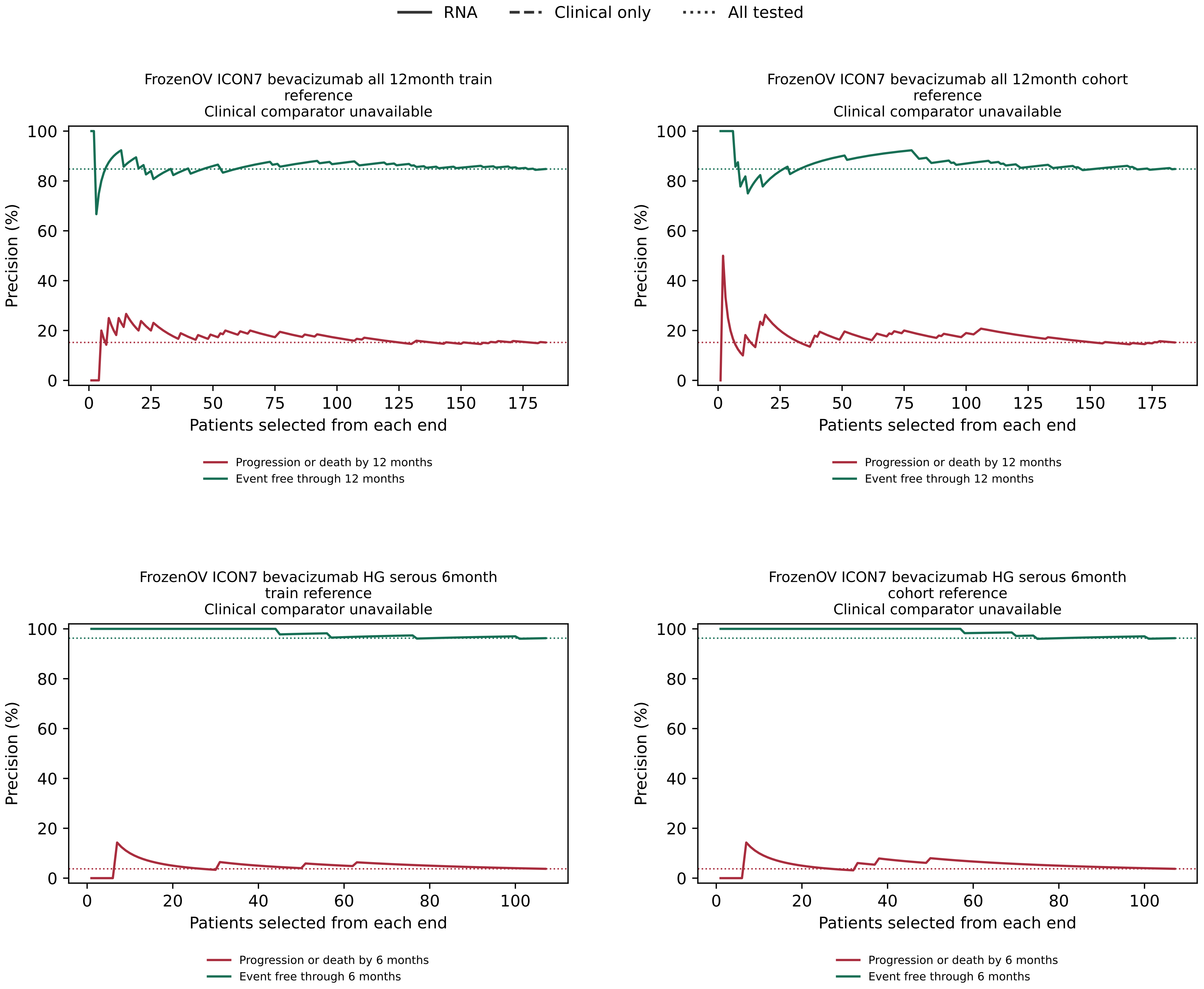

RNA
Clinical only
All tested

FrozenOV ICON7 bevacizumab all 12month train reference
Clinical comparator unavailable
Precision (%)
0 20 40 60 80 100
0 25 50 75 100 125 150 175
Patients selected from each end
Progression or death by 12 months
Event free through 12 months

FrozenOV ICON7 bevacizumab all 12month cohort reference
Clinical comparator unavailable
Precision (%)
0 20 40 60 80 100
0 25 50 75 100 125 150 175
Patients selected from each end
Progression or death by 12 months
Event free through 12 months

FrozenOV ICON7 bevacizumab HG serous 6month train reference
Clinical comparator unavailable
Precision (%)
0 20 40 60 80 100
0 20 40 60 80 100
Patients selected from each end
Progression or death by 6 months
Event free through 6 months

FrozenOV ICON7 bevacizumab HG serous 6month cohort reference
Clinical comparator unavailable
Precision (%)
0 20 40 60 80 100
0 20 40 60 80 100
Patients selected from each end
Progression or death by 6 months
Event free through 6 months

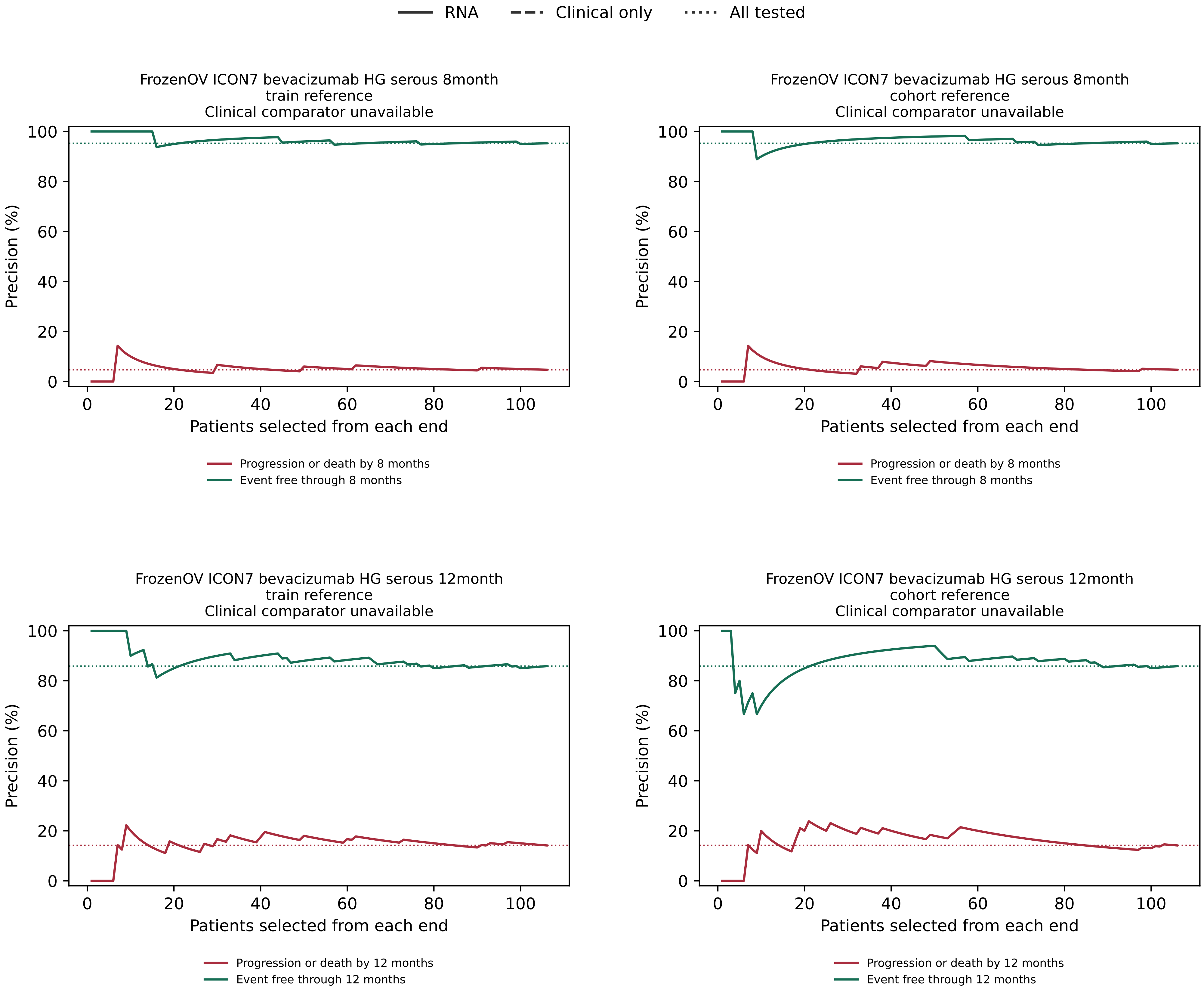

RNA
Clinical only
All tested
FrozenOV ICON7 bevacizumab HG serous 8month
train reference
Clinical comparator unavailable
Precision (%)
100
80
60
40
20
0
0 20 40 60 80 100
Patients selected from each end
Progression or death by 8 months
Event free through 8 months
FrozenOV ICON7 bevacizumab HG serous 8month
cohort reference
Clinical comparator unavailable
Precision (%)
100
80
60
40
20
0
0 20 40 60 80 100
Patients selected from each end
Progression or death by 8 months
Event free through 8 months
FrozenOV ICON7 bevacizumab HG serous 12month
train reference
Clinical comparator unavailable
Precision (%)
100
80
60
40
20
0
0 20 40 60 80 100
Patients selected from each end
Progression or death by 12 months
Event free through 12 months
FrozenOV ICON7 bevacizumab HG serous 12month
cohort reference
Clinical comparator unavailable
Precision (%)
100
80
60
40
20
0
0 20 40 60 80 100
Patients selected from each end
Progression or death by 12 months
Event free through 12 months

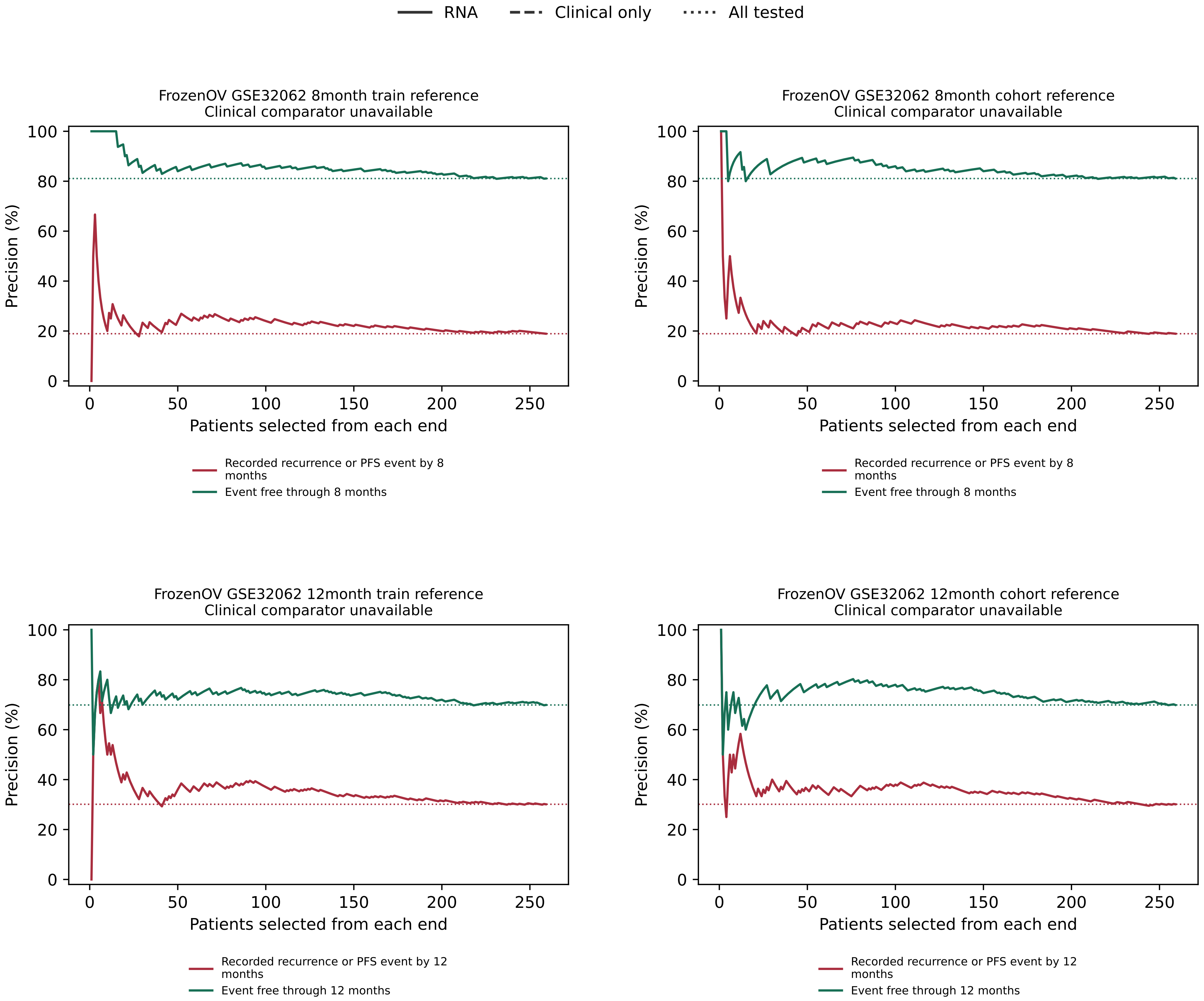

RNA
Clinical only
All tested

FrozenOV GSE32062 8month train reference
Clinical comparator unavailable
Precision (%)
0 20 40 60 80 100
0 50 100 150 200 250
Patients selected from each end
Recorded recurrence or PFS event by 8 months
Event free through 8 months

FrozenOV GSE32062 8month cohort reference
Clinical comparator unavailable
Precision (%)
0 20 40 60 80 100
0 50 100 150 200 250
Patients selected from each end
Recorded recurrence or PFS event by 8 months
Event free through 8 months

FrozenOV GSE32062 12month train reference
Clinical comparator unavailable
Precision (%)
0 20 40 60 80 100
0 50 100 150 200 250
Patients selected from each end
Recorded recurrence or PFS event by 12 months
Event free through 12 months

FrozenOV GSE32062 12month cohort reference
Clinical comparator unavailable
Precision (%)
0 20 40 60 80 100
0 50 100 150 200 250
Patients selected from each end
Recorded recurrence or PFS event by 12 months
Event free through 12 months

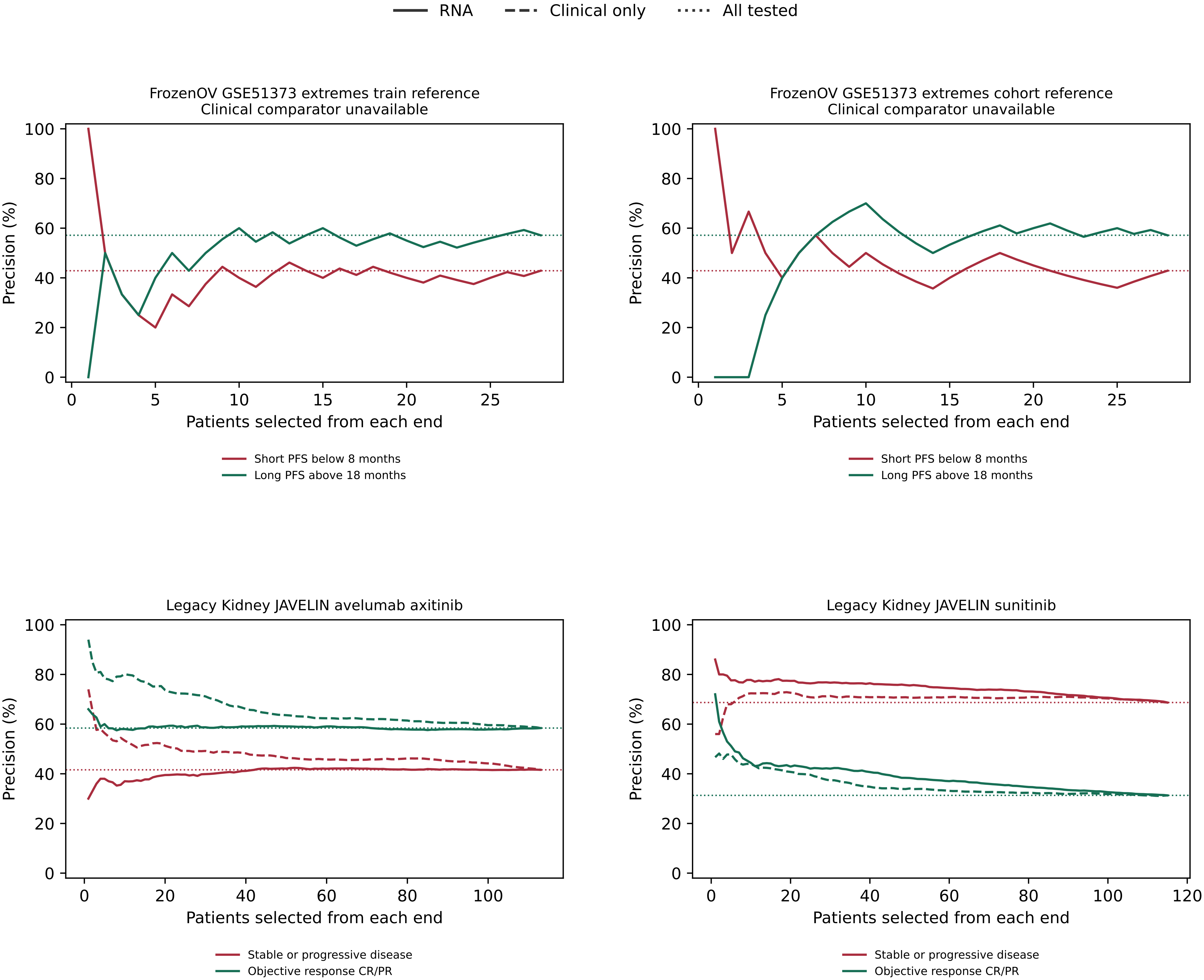

RNA
Clinical only
All tested
FrozenOV GSE51373 extremes train reference
Clinical comparator unavailable
Precision (%)
0 20 40 60 80 100
0 5 10 15 20 25
Patients selected from each end
Short PFS below 8 months
Long PFS above 18 months
FrozenOV GSE51373 extremes cohort reference
Clinical comparator unavailable
Precision (%)
0 20 40 60 80 100
0 5 10 15 20 25
Patients selected from each end
Short PFS below 8 months
Long PFS above 18 months
Legacy Kidney JAVELIN avelumab axitinib
Precision (%)
0 20 40 60 80 100
0 20 40 60 80 100
Patients selected from each end
Stable or progressive disease
Objective response CR/PR
Legacy Kidney JAVELIN sunitinib
Precision (%)
0 20 40 60 80 100
0 20 40 60 80 100 120
Patients selected from each end
Stable or progressive disease
Objective response CR/PR

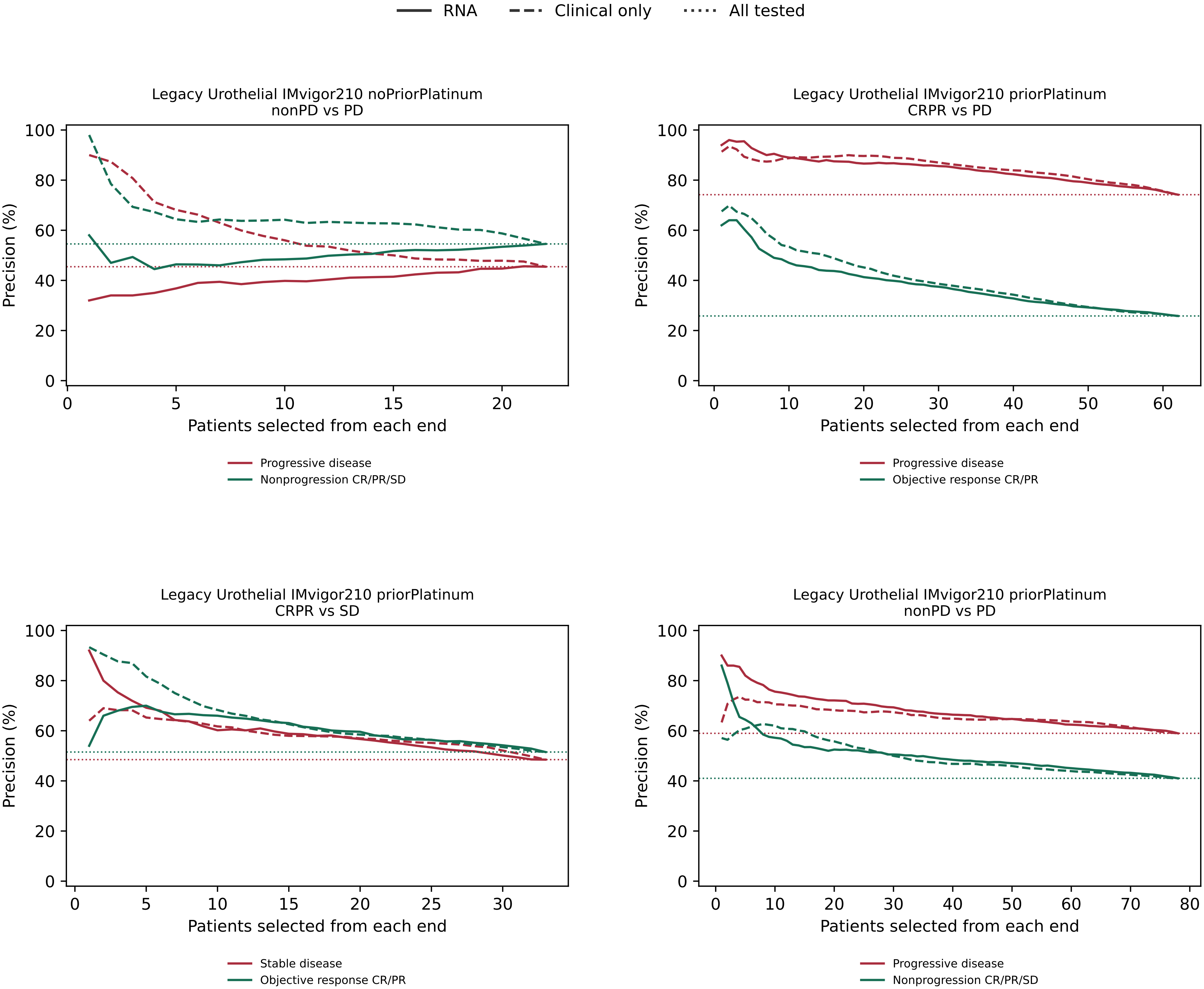

RNA
Clinical only
All tested
Legacy Urothelial IMvigor210 noPriorPlatinum
nonPD vs PD
Precision (%)
0 20 40 60 80 100
0 5 10 15 20
Patients selected from each end
Progressive disease
Nonprogression CR/PR/SD
Legacy Urothelial IMvigor210 priorPlatinum
CRPR vs PD
Precision (%)
0 20 40 60 80 100
0 10 20 30 40 50 60
Patients selected from each end
Progressive disease
Objective response CR/PR
Legacy Urothelial IMvigor210 priorPlatinum
CRPR vs SD
Precision (%)
0 20 40 60 80 100
0 5 10 15 20 25 30
Patients selected from each end
Stable disease
Objective response CR/PR
Legacy Urothelial IMvigor210 priorPlatinum
nonPD vs PD
Precision (%)
0 20 40 60 80 100
0 10 20 30 40 50 60 70 80
Patients selected from each end
Progressive disease
Nonprogression CR/PR/SD

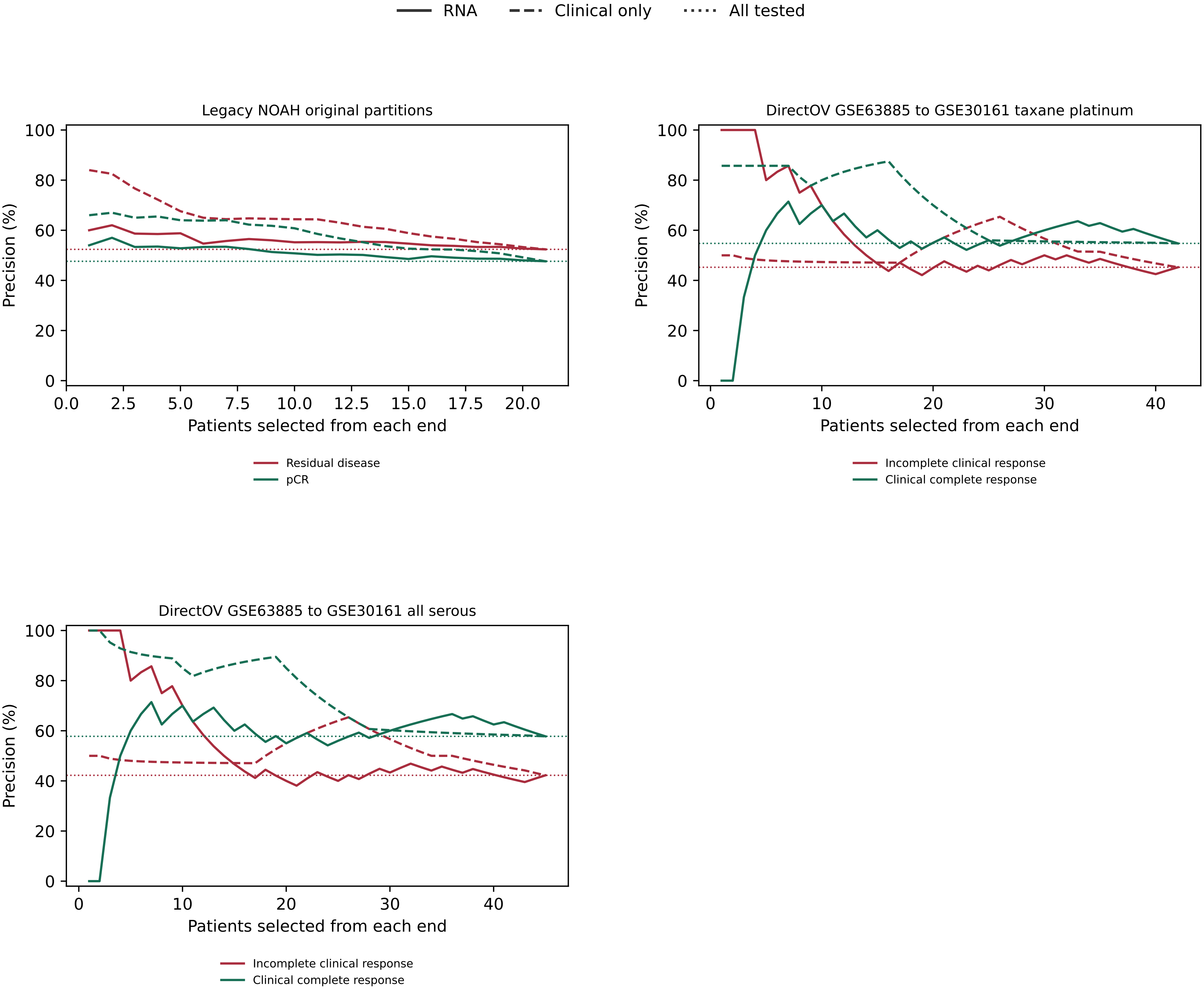

RNA
Clinical only
All tested
Legacy NOAH original partitions
Precision (%)
100
80
60
40
20
0
0.0 2.5 5.0 7.5 10.0 12.5 15.0 17.5 20.0
Patients selected from each end
Residual disease
pCR
DirectOV GSE63885 to GSE30161 taxane platinum
Precision (%)
100
80
60
40
20
0
0 10 20 30 40
Patients selected from each end
Incomplete clinical response
Clinical complete response
DirectOV GSE63885 to GSE30161 all serous
Precision (%)
100
80
60
40
20
0
0 10 20 30 40
Patients selected from each end
Incomplete clinical response
Clinical complete response
